# Exhaled Breath Condensate Metabolomics Identifies Cadaverine linked to Hyper-inflammation and Poor Outcomes in Alcohol-Associated Liver Disease

**DOI:** 10.64898/2026.12.16.26370605

**Authors:** Vasundhra Bindal, Shiv Kumar Sarin, Sushmita Pandey, Neha Sharma, Gaurav Tripathi, Jayesh Kumar Sevak, Vipul Sharma, Yash Magar, Nupur Sharma, Babu Mathew, Sanju Yadav, Pushpa Yadav, Rasmi Ranjan Muduli, Tanmay Majumdar, Manisha Yadav, Shimona Ahlawat, Rakhi Maiwall, Shvetank Sharma, Jaswinder Singh Maras

## Abstract

**Background and Aims:** Severe alcohol-associated hepatitis (SAH) is marked by systemic inflammation, multi-organ dysfunction, and high mortality. We investigated whether exhaled breath condensate (EBC) metabolomics captures distinct metabolic-signatures reflecting circulating hyper-inflammation and enables non-invasive outcome prediction in SAH.

**Methods:** Paired EBC and plasma from SAH (n=120; 81survivors, 39non-survivors), AC(n=120) and HC(n=181) were profiled by UHPLC–HRMS. Dietary/demographic influences on healthy EBC metabolomes were assessed. ML framework (70:30 training/test) identified candidate biomarkers, validated in an independent SAH cohort (30%; n=36; 25survivors, 11non-survivors). The combined SAH cohort (n=156) underwent Cox-regression/KM-survival analyses and association of candidate metabolites with 30-day mortality were calculated

**Results:** EBC metabolomics identified 338 MS/MS-confirmed metabolites. In healthy, age and sex had minimal effects, whereas diet influenced 64 metabolites (18.9%), primarily related to energy, amino acid metabolism and antioxidant responses (p<0.05). SAH patients exhibited a distinct breath metabolic profile with strong EBC-plasma concordance (r^2^>0.85, p<0.05). Metabolite panel Cadaverine (FC>5), pantothenic acid (FC>3), xylitol-5-phosphate, citrulline and galactose-6-phosphate, discriminated SAH from AC (FC>1.5, p<0.05) and were directly associated with AKI, HE, and coagulopathy (β>1.5, p<0.05). EBC cadaverine level >680μM and citrulline level >655pg/mL were associated with increased 30-day mortality (AUC>0.90, log-rank p<0.05, ML>98%accuracy/sensitivity/specificity). Plasma cadaverine level was concordant to EBC levels; higher in non-survivors (>70ng/ml, p<0.05, AUC>0.9, youden index>63.02ng/ml). Ex-vivo, cadaverine (20-300ng/mL) induced neutrophil-activation (CD62L), degranulation, adhesion-migration (CD63,CXCR2 and others), cytokine release (TNF-alpha and others), TLR expression (TLR2,CD36) and ROS-production, comparable to LPS/PMA stimulation(p<0.05) signifying its role in neutrophil-mediated inflammation and early mortality in SAH.

**Conclusion:** EBC metabolomics establishes a promising non-invasive approach for early mortality risk stratification in SAH, identifying cadaverine as a potential breath biomarker linking metabolic dysregulation, neutrophil activation, and adverse clinical outcomes.

**Impact and Implications:** This study highlights the potential of EBC metabolomics as a non-invasive approach for early risk stratification in severe alcohol-associated hepatitis (SAH), supported by strong EBC–plasma metabolomic concordance and the identification of cadaverine and citrulline as predictors of 30-day mortality. Notably, elevated EBC cadaverine levels, together with their association with plasma concentrations and demonstrated ability to induce neutrophil activation, degranulation, cytokine release, TLR expression, and ROS production, provide a potential mechanistic link between metabolic dysregulation and systemic inflammation. Integration of EBC metabolomics with machine learning may enable early identification of high-risk patients, complement established clinical severity scores, and support timely clinical assessment and monitoring. These findings also establish a foundation for investigating breath-derived metabolic signatures as clinically relevant indicators of disease progression, inflammatory responses, and adverse outcomes in SAH, warranting prospective multi-centre validation before clinical implementation.

Graphical abstract
Exhaled breath condensate metabolomics identifies cadaverine as a predictor of early mortality in severe alcohol-associated hepatitis.
In patients with severe alcohol-associated hepatitis (SAH), gut dysbiosis and increased intestinal permeability promote microbial translocation (bacteria, LPS, and PAMPs) to the liver, while accelerated microbial and tissue degradation drives lysine decarboxylation into cadaverine (HMDB0002322; diagnostic AUROC = 0.999) (top). Excess cadaverine enters the systemic circulation via the hepatic vein, crosses the alveolar–capillary barrier, and is excreted in exhaled breath. Non-invasive exhaled breath condensate (EBC) samples collected via an RTube™ device undergo LC-MS/MS metabolomic profiling to stratify 30-day survival outcomes. Study populations comprised an SAH discovery cohort (n = 120), alcohol-associated cirrhosis (n = 120), healthy controls (n = 181), disease-specificity validation cohorts (MASLD, n = 15; MASH, n = 15; viral cirrhosis, n = 10), and an independent SAH validation cohort (n = 36), yielding 50 non-survivors and 106 survivors in the combined SAH survival analysis (bottom left). Kaplan–Meier cumulative survival curves demonstrate significantly higher 30-day mortality in patients with EBC cadaverine levels >680 μM compared with <680 μM (log-rank [Mantel–Cox] p<0.001; Breslow [generalized Wilcoxon], p<0.001; Tarone–Ware, p<0.001) (bottom right). Inset scatter plot illustrates significantly elevated EBC cadaverine concentrations (μM) in 30-day non-survivors (NS) vs. survivors (S) (p <0.0001).

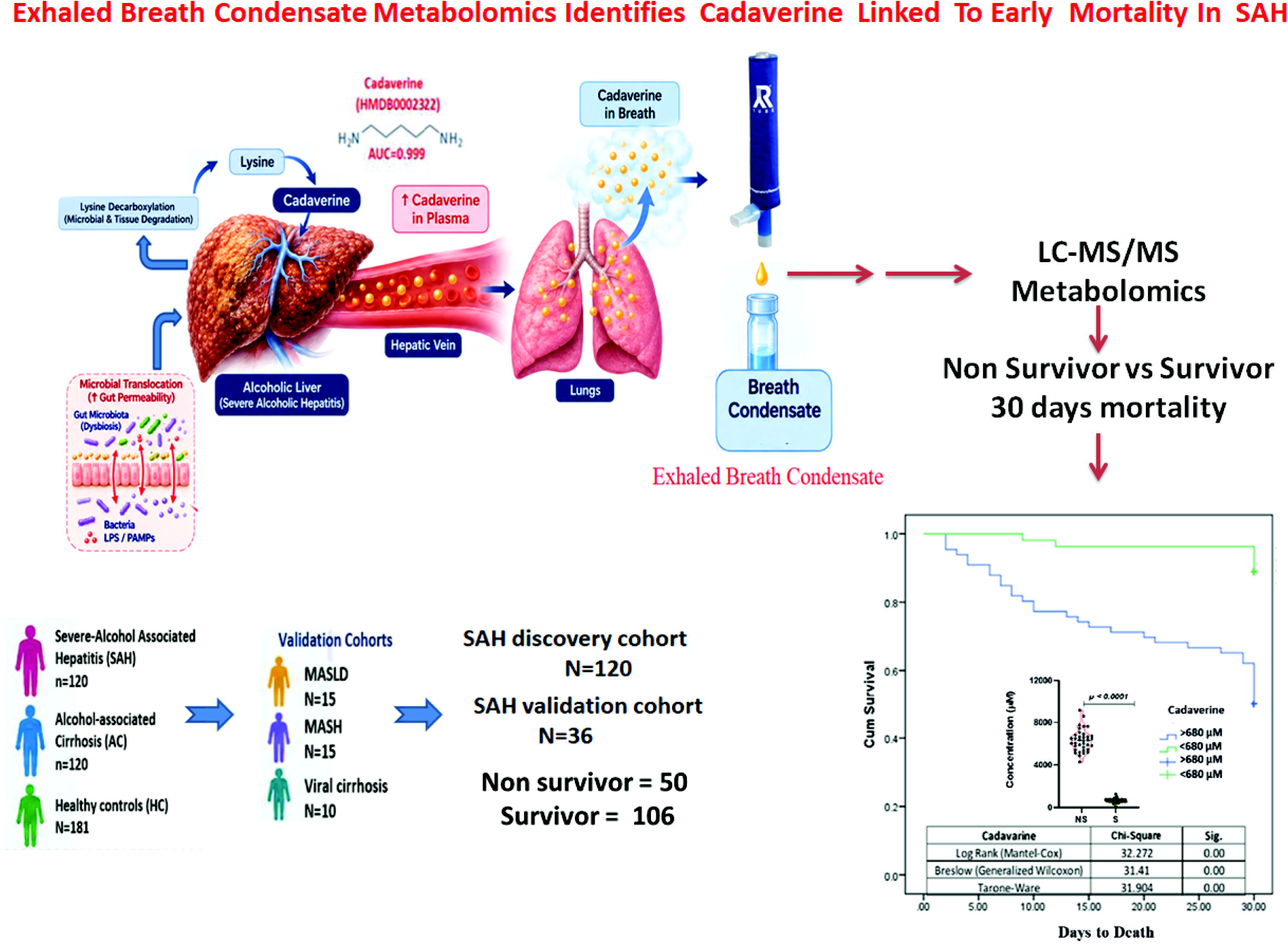

## INTRODUCTION

Alcohol-related liver disease (ARLD) constitutes a significant contributor to liver-related morbidity and mortality globally, encompassing a range of conditions from alcohol-related cirrhosis (AC) to severe alcohol-associated hepatitis (SAH) [1], [2]. The progression of ARLD is marked by considerable metabolic disturbances, indicative of impaired hepatic function and disrupted systemic homeostasis [2]. Notably, alterations in metabolite profiles such as changes in bile acids and their conjugates, amino acids, biogenic amines, short-chain fatty acids, and lipid-based molecules including phospholipids and free fatty acids are increasingly recognised as critical indicators of disease severity and prognosis [3],[4].

Traditionally, the assessment of metabolic alterations in ARLD has relied on blood-based biomarkers [5]. While plasma metabolite profiling offers valuable insights into hepatic dysfunction [6], it is invasive and may not be ideal for frequent monitoring.

In recent years, exhaled breath condensate (EBC) has emerged as a promising, non-invasive biological matrix for metabolomic investigations [7]. EBC contains volatile and non-volatile metabolites processed by the liver that circulate via the bloodstream to the lungs, enabling breath analysis as a non-invasive method to assess liver metabolism[8],[9]. Metabolites detectable in exhaled breath constituting the breath metabolome (BM)), correlate with liver dysfunction and include products of amino acid, lipid, and xenobiotic metabolism [10]. In ARLD, metabolic changes along the gut-liver-oral axis affect circulating and breath metabolites, making breath profiles potential indicators of liver injury, microbial imbalance, and inflammation [11].

Advances in high-resolution mass spectrometry have enabled sensitive and comprehensive detection of metabolites in EBC [12], facilitating its application in disease diagnosis and monitoring. Breath-based metabolomics has shown potential in various pathological conditions [13], and its relevance in liver diseases is gaining increasing attention.[11].

The detection of liver disease-associated metabolites in EBC-including bile acids, amino acids (e.g arginine, ornithine, glutamine), biogenic amines (e.g. putrescine, spermidine, spermine) short-chain fatty acids (e.g. acetate), and lipid-derived molecules such as free fatty acids, fatty amides, sphingoid bases [14] establish a strong physiological link between systemic metabolic alterations and exhaled breath composition. These findings support the utility of EBC as a non-invasive surrogate for systemic metabolic profiling.

In this pilot study we aimed to systematically characterise baseline metabolite profiles in EBC of healthy controls and compared it with ARLD patients. The study in the healthy individuals (n=181), was done to evaluate the effects of physiological factors such as age, sex, body weight, and postprandial state, so as to have a reference breath metabolome BM in our population suitable for discriminating the effect of these variables compared to that of ARLD.

Additionally, we assessed the potential of EBC in detecting and quantifying metabolites among patients with ARLD, both AC and SAH, and compared with plasma metabolome. By integrating breath-based metabolomics with traditional plasma analysis, this research investigates the value of EBC as a novel, non-invasive strategy for metabolite assessment, disease stratification, and early prognostication in ARLD. The study also aimed to investigate whether certain metabolites can serve on a panel and identify an optimal machine learning model to reliably distinguish SAH patients at risk of poor outcomes.

### Patients and methods

In this cross-sectional study, Exhaled Breath Condensate (EBC) from AC (n=120) and SAH (n=120) were prospectively enrolled (December 2022 to July 2025) at the Institute of Liver and Biliary Sciences, New Delhi, India. In addition, an independent validation cohort comprising 36 patients with SAH was prospectively enrolled between August 2024 and December 2024 to validate the identified biomarkers and predictive models. At 30-day follow-up, 25 patients were classified as SAH survivors (SAH-S) and 11 patients as SAH non-survivors (SAH-NS).

To establish baseline metabolome profile of EBC in Indians, 181 carefully selected healthy individuals were also enrolled. They were used to assess, the effect of diet, age, sex, and body weight. The sample size was determined a priori using a two-sided power analysis for comparison between two independent groups, assuming a significance level of 5%, statistical power of ≥80%, equal allocation between groups, and an effect size derived from previously reported metabolomic data. Based on these parameters, a minimum of 240 participants (n=120 each in the AC and SAH groups) were required.

Healthy participants were provided with a standardized 580 kcal meal to evaluate postprandial variations in the EBC and plasma metabolomic profiles. EBC and plasma samples were collected 2 h following meal consumption to assess postprandial alterations in their metabolomic profiles. All healthy volunteers enrolled in the study had no prior history of diseases such as diabetes, hepatitis B or C, HIV, hepatocellular carcinoma (HCC), coronary artery disease, or chronic renal failure. They also had no history of respiratory conditions, including asthma, chronic obstructive pulmonary disease, pulmonary tuberculosis, or interstitial lung disease. Additionally, none of the healthy participants reported smoking or alcohol consumption.

In the ARLD group, patients with underlying features of chronic liver disease (e.g. hepatitis B or C infection), autoimmune liver disease, portal vein thrombosis, hepatocellular carcinoma, interstitial lung disease, gastrointestinal bleeding or liver transplantation within 90 days from the enrolment into the study were excluded.

The diagnosis of SAH was based on the history of chronic alcohol consumption (≥ 60 grams of alcohol per day), MDF score of ≥32, recent onset of jaundice and coagulopathy.

Transjugular liver biopsy was done if there was indication of steroid therapy or for confirmation of the diagnosis of SAH [15]. Patients with cirrhosis of the liver due to chronic alcohol consumption were included as a disease control based on a combination of clinical, histopathological, biochemical, endoscopic and radiological criteria [16]. Patients with both SAH and AC were clinically followed up for at-least 30 days or till death or liver transplantation. At 30 days, patients were categorised as SAH non-survivors (SAH-NS) or survivors (SAH-S).

### Additional Disease Controls

An additional disease validation cohort comprising of 15 patients with metabolic dysfunction-associated steatotic liver disease (MASLD), 15 patients with metabolic dysfunction-associated steatohepatitis (MASH), and 10 patients with hepatitis B and C related cirrhosis were studied between January 2025 and May 2025 to validate the specificity and diagnostic performance of candidate biomarkers. The inclusion and exclusion criteria for these validation cohorts are provided in the Supplementary Methods. All procedures involved in the study were conducted following the Helsinki Declaration.This study was approved by the Institutional Review Board (IRB approval no. IEC/2022/93/MA07) and written informed consent was obtained from all participants enrolled in this study.

### EBC and plasma sample collection

Baseline EBC and corresponding plasma samples were collected from the study cohorts and subjected to high-resolution mass spectrometric analysis (LC-MS). Sample collection was performed after an overnight fasting of about 8-12 hours. The EBC samples were collected using R-Tube (Respiratory Research, Inc., Austin, TX, USA). R-Tube consists of a mouthpiece connected to a collection tube via a one-way valve[17] (Supplementary Figure S1). An aluminium sleeve, pre-cooled in a −80°C freezer, surrounds the device to aid in sample collection. Using the plunger, 1.5-2 mL of EBC was collected by pipette, transferred into 2 mL microcentrifuge tubes, The samples were stored at −80 °C, until analysed [18]. (Details provided in the Supplementary methods).

Approximately 5 mL of blood was collected from subjects using EDTA vacutainers tubes. The samples were centrifuged at 2000 × g for 15 minutes at 4 °C to isolate plasma, which was then stored at-80 °C until further analysis.

### EBC and plasma Metabolomics

We used the organic phase extraction method for metabolite extraction for EBC and plasma. Briefly, 2 mL of EBC was vacuum-dried and resuspended in 400 µL of RIPA lysis buffer, followed by centrifugation at 13,000 rpm for 10 minutes. The supernatant was collected for metabolomic analysis, while the remaining pellet was stored at −20 °C for further analysis. For metabolite extraction, 200 µL of EBC or plasma was mixed with 400 µL of methanol. Samples were incubated overnight at −20°C to facilitate protein precipitation, followed by centrifugation at 13,000 rpm for 10 minutes. Then, the supernatant was transferred, vacuum dried, and reconstituted in (90:5:5) 90% water: 5 % ACN: 5% internal standards + external standards) at known concentrations. The samples were run onto reverse-phase chromatography using C18 column (Thermo Fisher Scientific [Waltham, MA] 25003102130: 3 mm, 2.1 mm, 100 mm) using an ultra-high performance liquid chromatographic system followed by high-resolution MS. Compound Discoverer 3.3 was used for metabolite features identification (Thermo Fisher Scientific). Feature annotation was performed using mzVault, mzCloud (www.mzcloud.org), and Chemspider search. Each metabolite was annotated with its Kyoto Encyclopedia of Genes and Genomes (KEGG) or Human Metabolome Database (HMDB) ID. After filtration, the data were saved in .csv file format and subjected to statistical analysis[19]. (Details in Supplementary methods).

### Absolute quantification of Metabolite Biomarkers

Citrulline (CAS Number: 13594-51-9) and Cadaverine (CAS Number: 462-94-2) were purchased from SIGMA. Solutions of different concentrations were prepared for both Citrulline and cadaverine. Duplicates of each concentration were analysed using LC-MS/MS. A linear calibration curve was constructed with concentration on x-axis and relative abundance on y-axis. Concentration of citrulline and cadaverine in SAH patients were calculated using the R^2^> 0.995 value from the straight line equation.

### Neutrophil isolation and Functional studies

Peripheral blood (20 mL) was obtained from healthy adult donors and neutrophils were isolated using GranuloSep™ GSM 1119 and HiSep™ LSM 1077 by density gradient centrifugation in 15 ml falcon. The sample was centrifuged at 700g for 35 minutes, granulocyte layer was carefully transferred to a new tube, washed with PBS, and centrifuged again at 2500 rpm for 5 minutes. The yield was evaluated using microscopy, flow cytometry.

### Treatment

1 × 10□ cells/mL. neutrophils were incubated under standard culture conditions (37 °C, 5% CO□) and treated for 2 h with increasing concentrations of cadaverine (20-300 ng) and citrulline (20-300 ng/ml) similar to plasma concentration of non survivors, alongside stimulation with mitogens, including lipopolysaccharide (LPS; 10 ng/mL) and phorbol 12-myristate 13-acetate (PMA; 10 ng/mL), while untreated neutrophils served as controls.

### Flow Cytometry

Following treatment, neutrophils were fixed, permeabilised, and stained with fluorochrome-conjugated antibodies against activation, adhesion, migration, and inflammatory markers, including CD11b, CD18, CD16, CD62L,CD10, CD35, CD49d, CD63, CD66b,CD45, CXCR2, TNF-α, and IL-10. Data were acquired and analyzed using flow cytometry to evaluate neutrophil activation and immune responses. (Detailed in Supplementary methods)

### Neutrophil Proteomics

Protein lysates (50 μg) from isolated neutrophils were reduced with dithiothreitol, alkylated using iodoacetamide, and digested overnight with sequencing-grade trypsin. Peptides were desalted using C18 columns, lyophilized, and reconstituted in 0.1% formic acid. Samples were analyzed on a Q-Exactive Plus Orbitrap mass spectrometer coupled with nano-LC. Peptide separation was performed on C18 analytical columns using a 3–95% acetonitrile gradient over 70 minutes. Raw spectra were processed using Proteome Discoverer v2.3 and validated using the Mascot search engine against curated microbial and human databases. Peptide identifications were filtered at a false discovery rate (FDR) of 5%, with only rank-1 peptides and peptide-spectrum matches >3 retained. Detailed methodology has been described previously (10). (Detailed in Supplementary methods)

### Statistical Analysis

Statistical analysis was performed using GraphPad Prism version 8 and SPSS version 26; p<0.05 using Benjamini-Hochberg correction were considered significant. Results are shown as mean and SD unless indicated otherwise. Unpaired (two-tailed) Student’s t test and the Mann-Whitney U test were performed for two-groups comparison. For comparison among more than two groups, one-way ANOVA and the Kruskal-Wallis’s test were performed. All correlations were performed using Pearson correlation analysis, and r^2^>0.5 and p<0.05 were considered significant. (Detailed in Supplementary methods)

For metabolomics, Metaboanalyst 6.0 was used; data was log normalized and subjected to Pareto scaling and further subjected to multivariate projection analyses including principal-component analysis, PLS-DA, RF (Random Forest) analysis. Pathway enrichment patterns were identified for metabolites using MetaboAnalyst 6.0.

R version 4.4.3 was used to make the correlation plot and validation using ML algorithm. Additional statistical assessments included probability of detection (POD) for non-survival, multivariate AUROC, Cox regression analysis, and Kaplan-Meier (KM) survival analysis.

The Machine Learning approach was employed using five different MLs algorithms[LDA ( Linear Discriminant Analysis), RF (Random Forest), SVM (Support Vector Machine), CART (Classification and Regression Trees) and KNN (K-Nearest Neighbours)] to confirm the plausible biomarker candidates[20].In all, a total of 35 trained and tested ML models were generated using five ML algorithms across two different metabolite combinations in EBC and plasma along with severity scores, Fourfold (outer), nested repeated (five times),10-fold (inner) cross-validation (with randomized stratified splitting) was done on training (70%) and test cohorts (30%) in R with the Caret package. In this way, repeated 10-fold cross-validation was performed 20 times, and the models were obtained with the best results.

In addition, accuracy, sensitivity, specificity, positive predictive value (PPV), and negative predictive value (NPV) were calculated to assess the classification performance of the machine-learning models across different liver disease etiologies including SAH, MAFLD/ MASH and viral cirrhosis. These performance measures were derived from the confusion matrix, where TP represents true positives, TN represents true negatives, FP represents false positives, and FN represents false negatives. The equations used to calculate these performance measures are presented below:

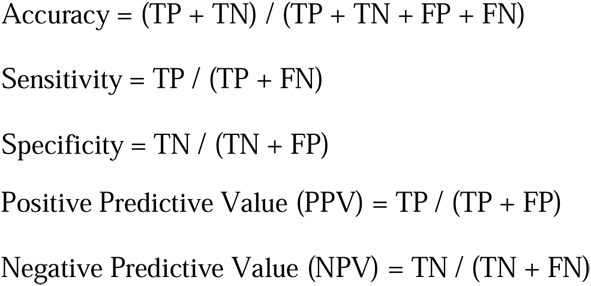

### SHAP-based model interpretation

To improve the interpretability of the machine learning models, SHAP (SHapley Additive exPlanations) analysis was subsequently performed for the Random Forest model using R version 4.4.3. The random Forest, kernel shap and shap viz packages were used for model construction, SHAP value estimation, and visualization, respectively.

A Random Forest model was trained using the processed metabolomic dataset. SHAP values were calculated using the Kernel SHAP approach, with the model output defined as the predicted probability of the target class. The resulting SHAP values quantified the contribution of individual metabolites to the model predictions. Mean absolute SHAP values were calculated for each metabolite and used to rank features according to their overall contribution to model prediction.

## RESULTS

### Demographic profile of the study cohort

Patients with SAH showed significant increase in bilirubin, aspartate aminotransferase (AST), alanine aminotransferase (ALT), alkaline phosphatase (ALP), and γ-glutamyl transferase (GGT) and lower triglycerides, low-density lipoprotein (LDL) and VLDL levels when compared to AC or Control (Supplementary Table S1).

### The EBC metabolome is stable in healthy individuals and serves as a reference

Breath samples from 181 healthy participants were analysed to establish a reference database which could be used for disease normalisation, with particular attention to diet, postprandial changes, age, gender and weight-related variations (Figure 1A, Dietary details are described in supplementary method; Supplementary Table S2). EBC metabolome showed negligible variation due to gender, age, and body weight (Figure 1B, Figure 1C, and Supplementary Table S3, Supplementary Table S4), showing a consistent metabolic profile across these demographic groups.

**Figure. 1.**
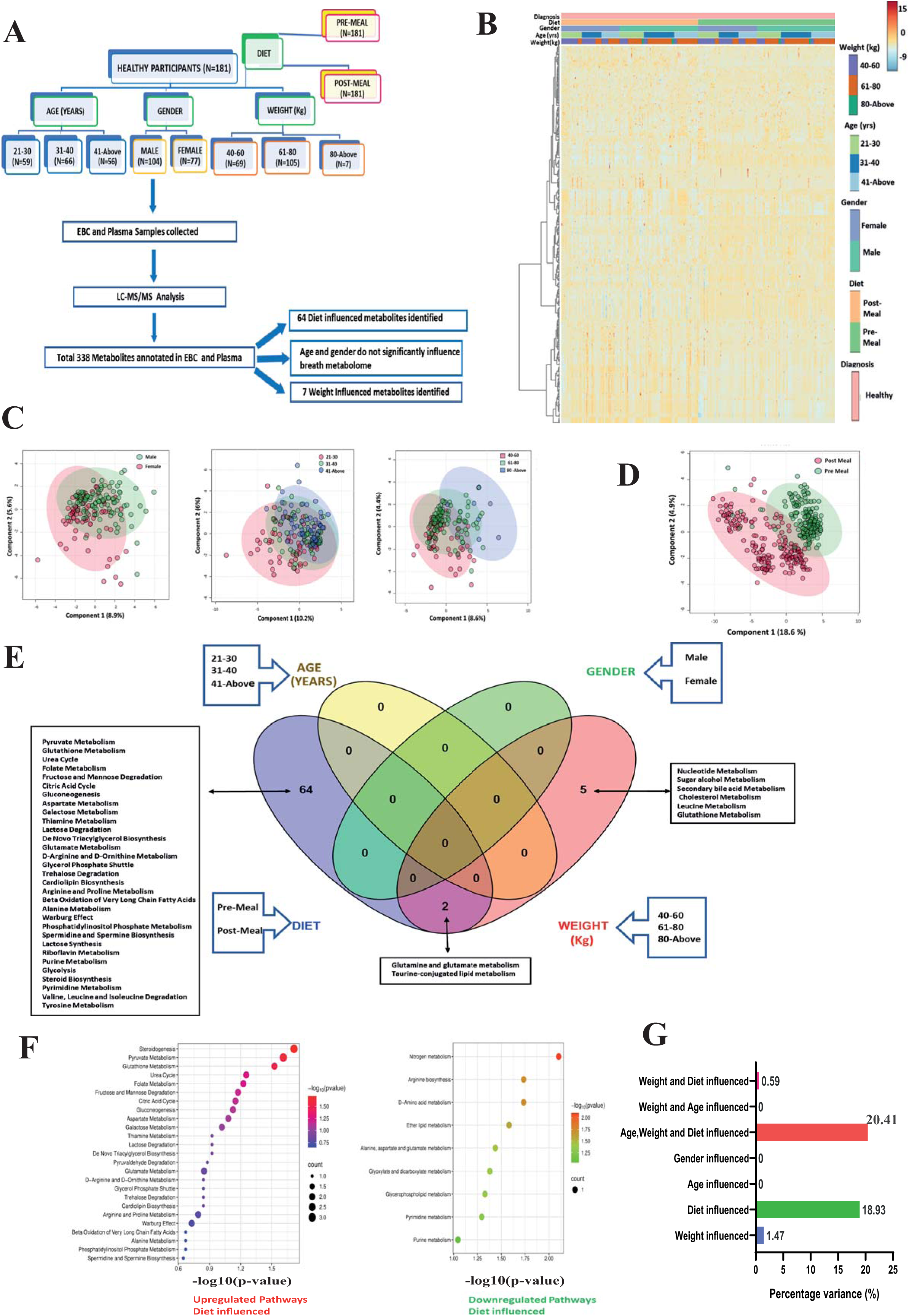
The EBC metabolome is stable in healthy individuals and serves as a reference. **(A)** Study design illustrating the stratification of healthy participants based on age, weight, diet, and gender. **(B)** Heatmap depicting unsupervised hierarchical clustering of healthy participants based on age, gender, body weight, and dietary patterns. **(C)** Partial least-squares discriminant analysis (PLS-DA) score plot of healthy participants based on gender, age, and body weight shows no distinct segregation among groups. The PLS-DA model demonstrates that component 1 and component 2 contribute 8.9% and 5.6% of the variability for gender, 10.2% and 6% for age, and 8.6% and 4.4 % for weight respectively, indicating minimal variation across these factors. **(D)** Partial least-squares discriminant analysis (PLS-DA) score plot illustrating postprandial dietary variation between pre-meal and post-meal samples. Component 1 and component 2 explain 18.6% and 4.9%of the variability, respectively. **(E)** Venn diagram illustrating the enriched pathways associated with differential expression across age, weight, diet, and gender. **(F)** Enrichment plot illustrating pathway analysis of diet-influenced upregulated and downregulated metabolites. The x-axis represents significance as −log_10_ (p-value). Colour intensity reflects statistical significance, with red indicating higher significance and green/blue indicating lower significance. Bubble size corresponds to the number of metabolites mapped to each pathway. **(G)** Bar plot illustrating the percentage contribution of diet, age, weight, and gender to the EBC metabolome. The x-axis represents the percentage variance across all groups.

Postprandial analysis of EBC revealed a distinct metabolic shift (Figure 1D) with 64 diet-influenced metabolites (Figure 1E, Supplementary Table S3) including 45 up-regulated metabolites linked to pyruvate, folate, galactose, amino acid, fatty acid β-oxidation, urea cycle, thiamine, purine, TCA cycle, and steroid metabolism and 19 down-regulated metabolites linked to lipid, nitrogen, arginine, glyoxylate, and glycero-phospholipid pathways (Figure 1F) suggesting that the dietary effects on the EBC metabolome were selective, preserving global stability. Percentage variance analysis showed diet as the primary contributor (18.9%), with weight (1.47%) and gender (0%) showing limited influence (Figure 1G). The combined effect of age, weight, gender and diet was modest (20.4%). Overall, the EBC metabolome is highly stable across age, gender, diet, and weight, with minimal influence from intrinsic factors. This stability reduces confounding and supports EBC as a reliable, non-invasive matrix for metabolic profiling and disease monitoring.

### Exhaled Breath Condensate Metabolome profile could stratify patients with SAH

EBC samples were analysed in ARLD and HC groups (Figure 2A). A total of 282 (130 up- and 152 downregulated) and 148 (75 up- and 73 downregulated) metabolites were differentially expressed metabolites (DEMs) in SAH patients as compared to HC and AC (Figure 2B, FC>1.5, p<0.05; Supplementary Table S5, Supplementary Table S6 and Supplementary Table S12). Partial least-squares discriminant analysis (PLS-DA, Figure 2C) and hierarchical clustering analysis of EBC metabolome (Figure 2D) segregated SAH patients from AC and HC. Metabolites significantly increased (n=25) in SAH patients compared to AC or HC were linked to increase in bile acid metabolism, pentose phosphate pathway, tryptophan metabolism, fatty acid β oxidation and others (Figure 2E, Figure 2F). Metabolites decreased (n=7) and specific to SAH was linked to Vitamin-C metabolism, purine alkaloid metabolism, electron transport chain, glutathione metabolism and others (Figure 2F, p<0.05). Taken together, these findings show that SAH exhibits a unique Breath Metabolome associated with bile acid, inflammation, mitochondrial stress, and alternative energy pathways. These metabolites as a panel may be useful for stratifying patients with SAH and those likely to have poor outcomes.

**Figure. 2.**
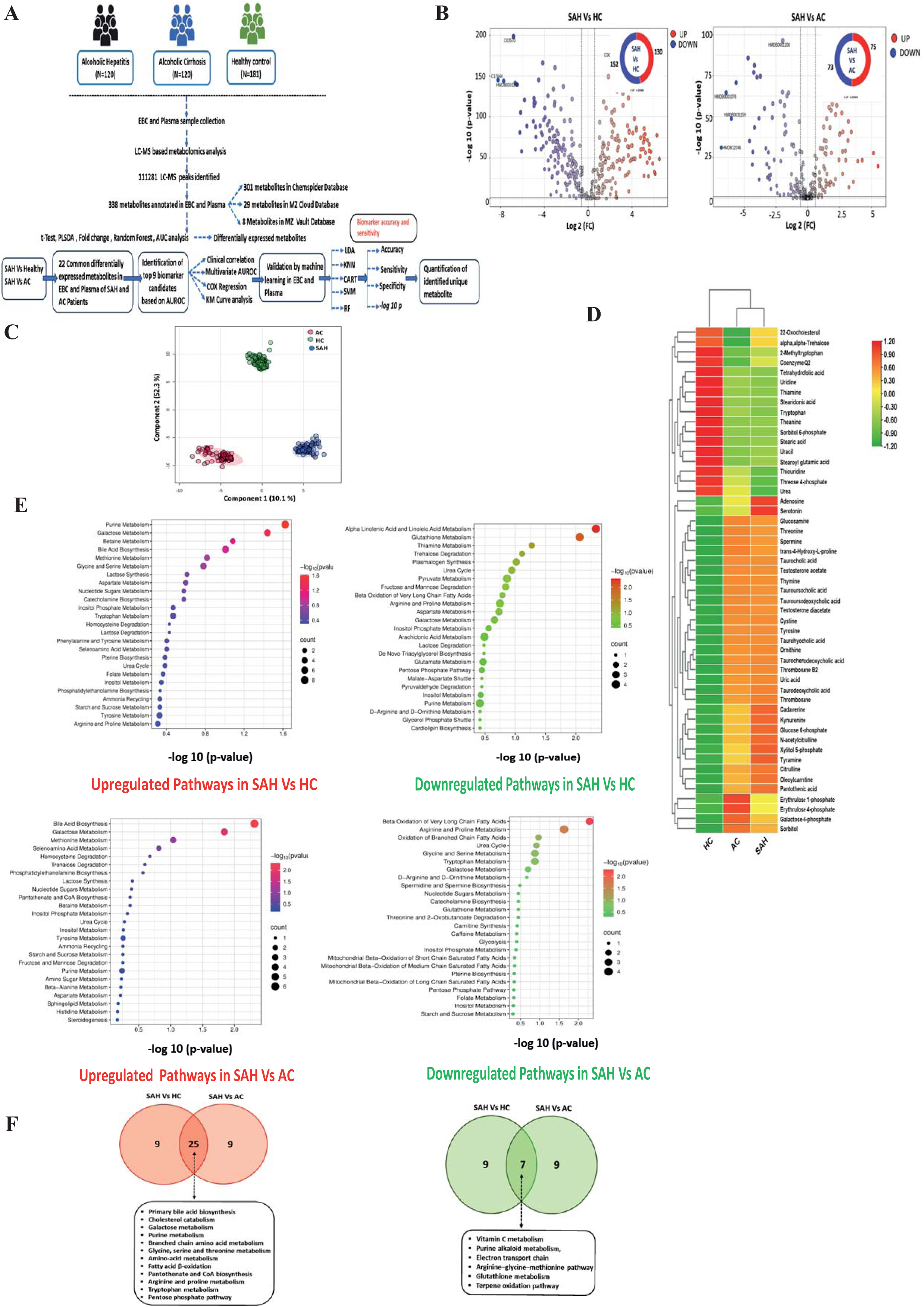
Exhaled Breath Condensate Metabolome profile could stratify patients with SAH. **(A)** Overview of study design and analytical workflow. **(B)** Volcano plots depicting differential metabolite expression between SAH vs HC and SAH vs AC in baseline EBC samples. Red and blue dots indicate upregulated and downregulated metabolites, respectively (fold change > 1.5, p < 0.05, Mann–Whitney U test; FDR < 0.05, Benjamini-Hochberg correction). **(C)** Partial least-squares discriminant analysis (PLS-DA) score plot showing clear segregation of SAH patients compared to AC or HC. In PLS-DA, the percentage of explained variability for component 1 and component 2 is 10.1 % and 52.3 % respectively. **(D)** Hierarchical clustering showing clear segregation of patients with SAH from AC and HC. Metabolite expression is represented as follows: red, upregulated; green, downregulated; and yellow, unchanged (p < 0.05, Kruskal–Walli’s test). **(E)** Enrichment plot showing pathway analysis of upregulated and downregulated metabolites distinguishing SAH from alcoholic cirrhosis AC and healthy controls HC. (p-value is represented as −log10 p-value). Colour intensity reflects statistical significance (-log_10_ p-value), with red indicating higher significance and green / blue indicating lower significance. Bubble size corresponds to the number of metabolites mapped to each pathway **(F)** Venn diagram showing enrichment of upregulated and downregulated pathways from SAH patients when compared to AC or HC.

### Breath metabolome and Plasma Metabolome Profiles are concordant in SAH Patients

To assess, concordance between the metabolome profile of EBC and plasma in SAH patients, paired EBC and plasma samples were analysed. Plasma metabolomics analysis showed 232 (111 upregulated and 121 downregulated) and 156 (66 upregulated and 90 downregulated) differentially expressed metabolites (DEMs) in SAH patients (Figure 3A, FC>1.5, p<0.05; Supplementary Table S7, Supplementary Table S8 and Supplementary Table S13). Partial least-squares discriminant analysis (PLS-DA, Figure 3B) and hierarchical clustering analysis of the plasma metabolome also segregated SAH patients from AC and HC (Figure 3C). Metabolites significantly increased in SAH were linked to bile acid metabolism, inflammatory (arachidonic acid metabolism, tryptophan metabolism), alternate energy metabolism (galactose metabolism, pentose phosphate pathway, gluconeogenesis), fatty acid metabolism (Figure 3D). Metabolites downregulated in SAH were associated to amino acid metabolism (glycine and serine metabolism), betaine metabolism, β-oxidation, spermine and spermidine biosynthesis, aspartate metabolism, ammonia recycling, lactose degradation, and others (Figure 3D).

**Figure 3.**
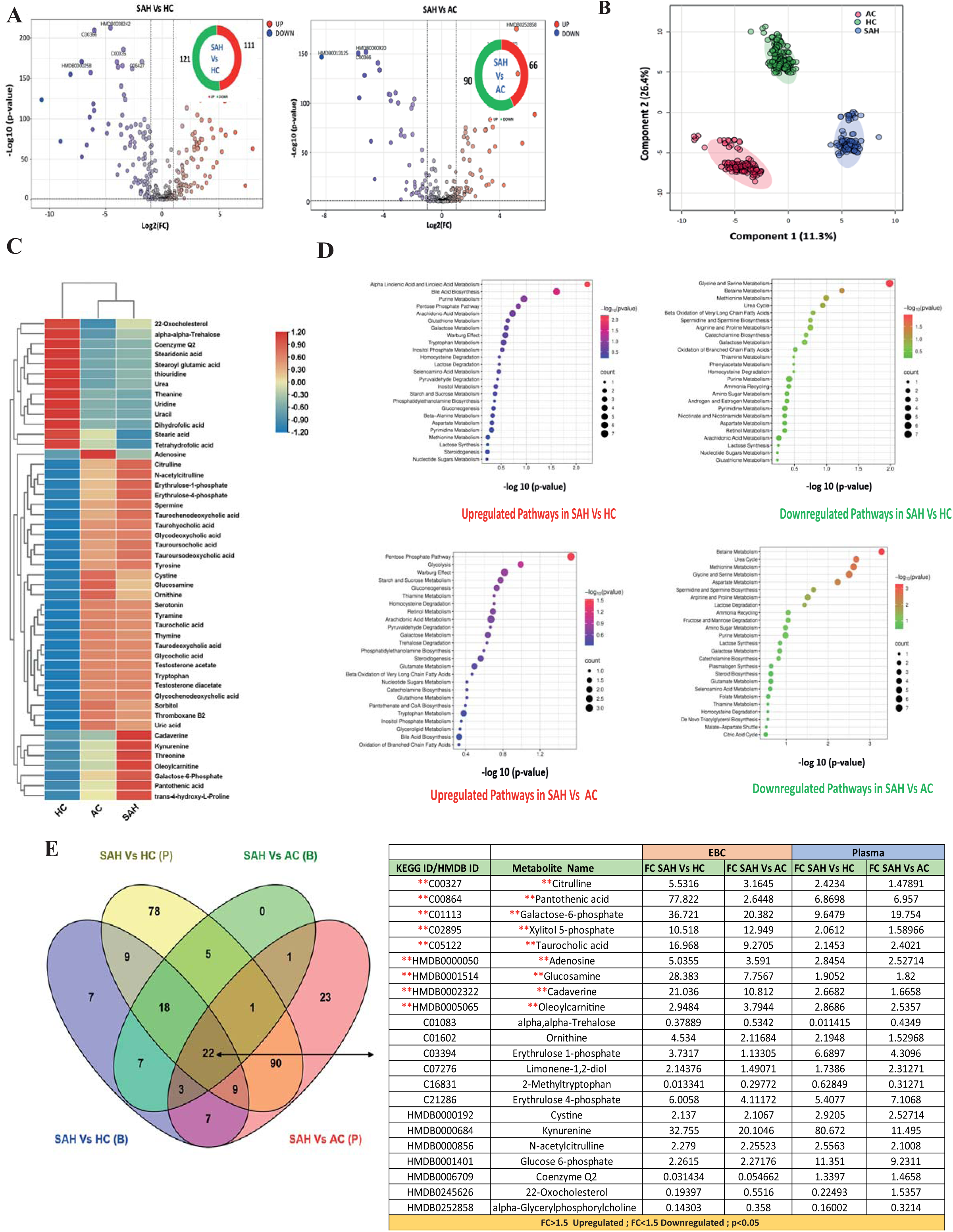
Breath Metabolome and Plasma Metabolome Profiles are concordant in SAH Patients. **(A)** Volcano plots depicting differential metabolite expression between SAH vs HC and SAH vs AC in paired plasma samples. Red and blue dots indicate upregulated and downregulated metabolites, respectively (fold change > 1.5, p < 0.05, Mann–Whitney U test, FDR < 0.05, Benjamini-Hochberg correction). **(B)** Partial least-squares discriminant analysis (PLS-DA) score plot illustrating distinct segregation of SAH patients from AC and HC in plasma samples. The percentage of explained variance for component 1 and component 2 is 11.3% and 26.4%, respectively. **(C)** Hierarchical clustering showing clear segregation of patients with SAH from AC and HC. Metabolite expression is represented as follows: red: upregulated; blue: downregulated; and white: unchanged (p < 0.05, Kruskal–Walli’s test). **(D)** Enrichment plot showing pathway analysis of upregulated and downregulated metabolites distinguishing SAH from AC and HC in paired plasma samples. (p-value is represented as −log10 p-value). Colour intensity reflects statistical significance (-log_10_ p-value), with red indicating higher significance and green / blue indicating lower significance. Bubble size corresponds to the number of metabolites mapped to each pathway. **(E)** Venn diagram illustrating differentially expressed metabolites across SAH vs HC and SAH vs AC comparisons in both EBC and plasma, identifying 22 shared metabolites. Double asterisks (**) indicate 9 significantly upregulated metabolites (FC > 1.5, p < 0.05).

Comparative analysis of the SAH plasma metabolome to the EBC metabolome showed a total of 22 shared metabolites across the comparisons (SAH vs HC or AC, p<0.05) highlights consistent disease-associated metabolic alterations in plasma and breath, which could be used for stratification of SAH patients and correlation with poor outcome (FC>1.5, p<0.05, Figure 3E). Overall, shared EBC-plasma metabolites in SAH reveal a consistent systemic metabolic signature, supporting EBC as a non-invasive surrogate for disease stratification and outcome prediction.

### Exhaled Breath Condensate metabolome panel correlates with the severity and outcome in SAH patients

Among the 22 (common in EBC and plasma) and differentially expressed metabolites (FC>1.5 and p<0.05), nine metabolites were significantly up- in the EBC of SAH patients ( Figure 4A, Figure 4B). These metabolites showed strong positive correlation with the plasma levels (r^2^>0.85, p<0.05, Figure 4C). Additionally, these metabolites directly correlated with the disease severity scores and negatively correlated with platelet count, haemoglobin, eosinophil count, and ALBI score (r²>0.85; p<0.05, Figure 4D). Comparison of probability of detection (POD) scores based on EBC and plasma metabolite levels showed that EBC-derived signals have stronger and more consistent positive associations with SAH complications (Figure 4E). Forest plot analysis revealed higher β-coefficients in EBC, especially for hepatic encephalopathy grades 2 and 3, and acute kidney injury. Coagulopathy also showed moderate associations (Figure 4E). Overall, metabolites detected in EBC effectively reflect severity and disease progression in SAH patients.

**Figure 4.**
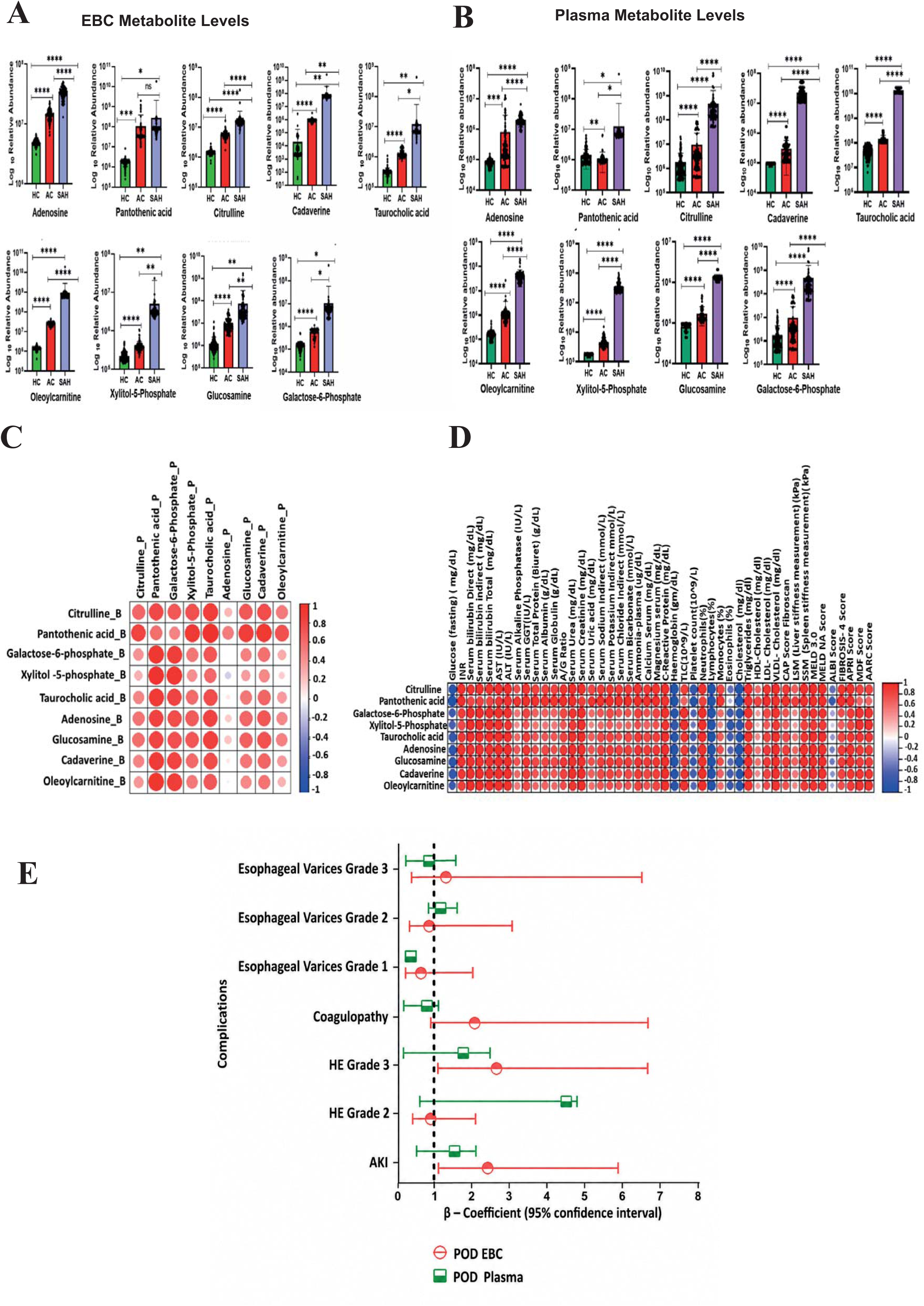
Exhaled Breath Condensate metabolome panel correlates with the severity and outcome in SAH patients. **(A)** A set of nine upregulated metabolites identified in exhaled breath condensate (EBC) based on fold change (FC) > 1.5 and p-value < 0.05 that differentiate the study groups. Their expression profiles are presented across SAH, AC, and HC. Relative abundance/intensity values indicate that these metabolites are primarily elevated in the SAH group compared to AC and HC. (*p<0.05 and **p<0.01, ***p<0.001, ****p<0.0001) **(B)** A panel of nine upregulated metabolites identified in plasma based on a fold change (FC) > 1.5 and p-value < 0.05, distinguishes the study groups. Their expression profiles are shown across SAH, AC, and HC. Relative abundance/intensity values indicate that these metabolites are predominantly elevated in the SAH group compared to AC and HC. (*p<0.05 and **p<0.01, ***p<0.001, ****p<0.0001) **(C)** Correlation plot illustrating the relationship between metabolites detected in exhaled breath condensate (EBC; denoted as “Alongside the metabolite name) and their corresponding plasma metabolite levels (denoted as “P” alongside the metabolite name). Red circles indicate a positive correlation between EBC and plasma metabolite levels (r² > 0.85, p < 0.05), as determined by Pearson correlation analysis. **(D)** Correlation plot depicting the association between metabolites and clinical parameters, including severity scores. Red circles represent strong positive correlations, while blue circles indicate negative correlation. Correlations were assessed using Pearson’s correlation analysis, with statistically significant strong correlations defined as r² > 0.85 and *p* < 0.05. **(E)** Linear regression analysis depicting the probability of detection (POD) of metabolites in exhaled breath condensate (EBC) and plasma in relation to clinical complications in patients with severe alcoholic hepatitis (SAH).

### EBC Metabolite Panel Predicts Mortality in SAH Patients

The POD of the EBC metabolome outperformed plasma metabolites and was therefore selected for validation. A total of 84 EBC metabolites were cross-validated by ddMS² spectra, confirming their parent and daughter ions (Supplementary Table S9; Supplementary Figure S2). Among the nine upregulated POD metabolites, cadaverine (HMDB0002322), citrulline (C00327), adenosine, and pantothenic acid showed the highest diagnostic performance for discriminating SAH non-survivors from survivors (AUROC >0.95, p<0.05; Figure 5A). Cox regression identified cadaverine (HR=1.528, p<0.05) and citrulline (HR=1.936, p<0.05) as the strongest EBC predictors of mortality (Figure 5B). ddMS² spectra further confirmed the identities of cadaverine and citrulline (Figure 5C). Their disease specificity was independently assessed in MASLD (n=15), MASH (n=15), and viral hepatitis-related cirrhosis (n=10), demonstrating significantly higher EBC Cadaverine and Citrulline levels in SAH than in AC, MASLD, MASH, viral cirrhosis, and healthy controls (Supplementary Table S10; Figure 5D). Targeted LC-MS provided quantitative measurement of both metabolites with robust calibration curves (Figure 5E). Importantly, EBC cadaverine >680 µM and citrulline >655 pg/mL were associated with significantly higher 30-day mortality (log-rank p<0.05; Figure 5F).

**Figure 5.**
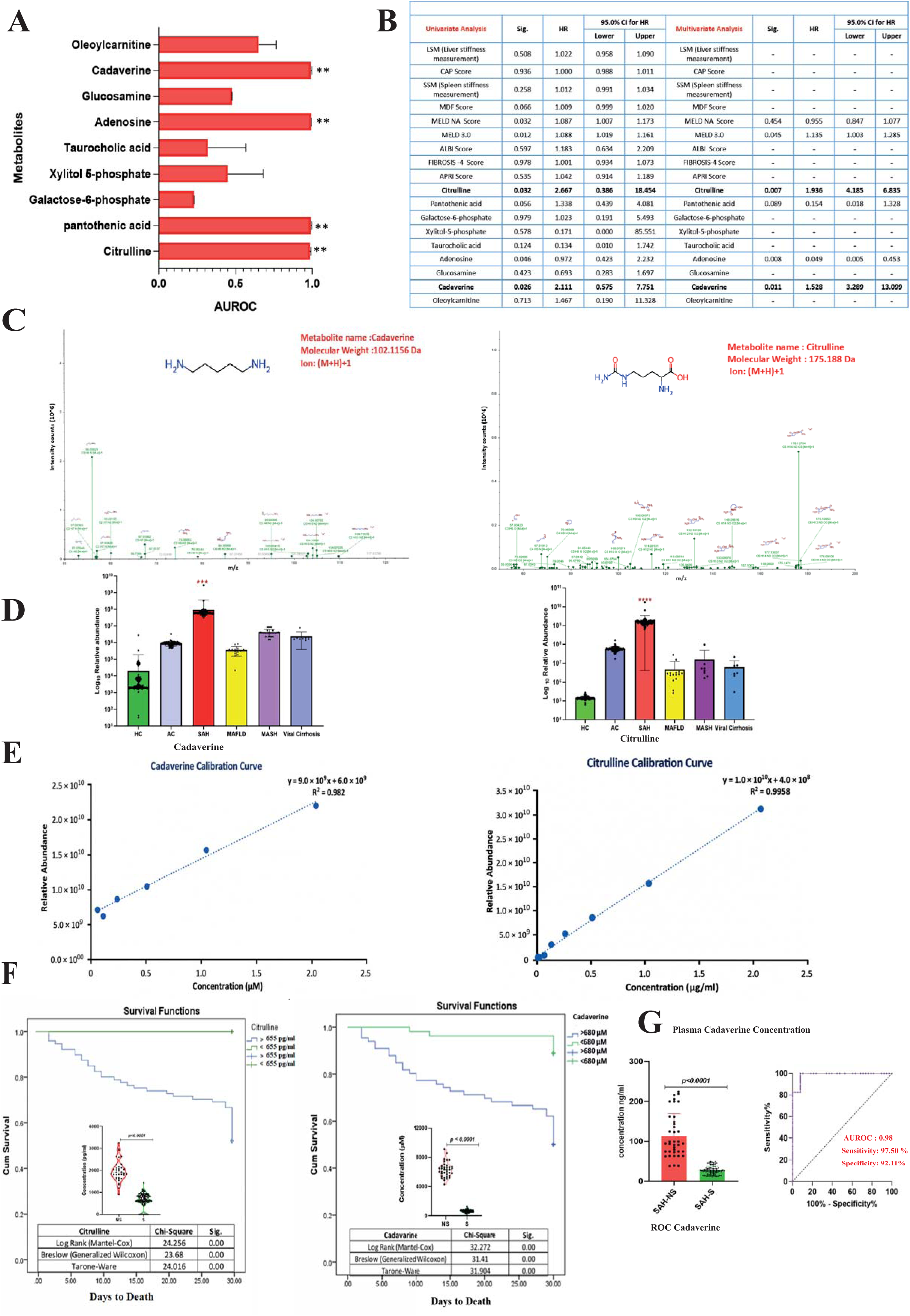
EBC Metabolite Panel Predicts Mortality in SAH Patients. **(A)** Area under the curve (AUC) of the top nine putative metabolite indicators capable of distinguishing between SAH non-survivors and survivors identified based on a fold change (FC) > 1.5 and statistical significance (p < 0.05). **(B)** Univariate and multivariate analysis of clinical scores and EBC metabolites. Cadaverine (HMDB0002322) demonstrated the highest diagnostic performance (AUC=0.999), with a hazard ratio (HR) of 2.111 in the univariate model and 1.528 in the multivariate model. In contrast. citrulline (C00327), demonstrated the diagnostic performance (AUC=0.996), with a hazard ratio of 2.667 in the univariate model and 1.936 in the multivariate model **(C)** ddMS2 Spectra of Cadaverine (HMDB0002322) and Citrulline (C00327) illustrating their fragmentation patterns with assigned ions and corresponding molecular structures, identified in EBC pool samples (Quality control) **(D) Validation of EBC-derived citrulline and cadaverine levels in an independent liver disease cohort.** Relative abundance of cadaverine (left) and citrulline (right) were measured in healthy controls (HC) and patients with alcohol-related cirrhosis (AC), severe alcohol-associated hepatitis (SAH), metabolic dysfunction-associated steatotic liver disease (MASLD; n = 15), metabolic dysfunction-associated steatohepatitis (MASH; n = 15), and viral cirrhosis (n = 10). Data are expressed as mean ± SEM, with individual dots denoting single participants. Statistical differences were evaluated by one-way ANOVA followed by an appropriate post hoc multiple-comparison test (*p < 0.05, **p < 0.01, ***p < 0.001, ****p <0.0001) **(E) Quantification of Citrulline and Cadaverine by Targeted LC-MS :** Calibration curves for the targeted quantification of Citrulline (μg/mL) and Cadaverine (µM) in EBC samples, showing the relationship between metabolite concentration and relative abundance.. Calibration curves demonstrated strong linearity for Citrulline (R² = 0.9958) and Cadaverine (R² = 0.962), supporting their reliable quantitative determination in EBC samples. **(F)** Assessment of 30-day survival: Kaplan-Meier survival analysis demonstrating that cutoff values of > 680 µM for cadaverine (HMDB0002322) and >655 pg/ml for citrulline (C00327) effectively stratify patients with SAH into survivor and non-survivor groups (log-rank p < 0.05). **(G) Plasma cadaverine levels and its diagnostic performance in predicting mortality in SAH patients :** Comparison of plasma cadaverine concentrations between SAH non-survivors and survivors, demonstrating significantly elevated levels in non-survivors. Receiver operating characteristic (ROC) curve analysis illustrating the discriminatory performance of plasma cadaverine in distinguishing non-survivors from survivors, with an AUROC of 0.98, sensitivity of 97.50%, and specificity of 92.11% at a cut-off value of >63.02 ng/mL.

To further assess the prognostic significance of circulating cadaverine and citrulline, their plasma concentrations were evaluated in SAH survivors and non-survivors. A significantly higher plasma cadaverine concentration was observed in non-survivors compared with survivors (Figure 5G). ROC analysis further demonstrated excellent discriminatory ability, yielding an AUROC of 0.98, with 97.50% sensitivity and 92.11% specificity at a cut-off value > 63.02 ng/ml, effectively differentiating SAH non-survivors from survivors (Figure 5G). The corresponding plasma citrulline findings, further evaluating its prognostic association with survival outcomes in SAH patients, are presented in Supplementary Figure S3.

Collectively, EBC cadaverine and citrulline emerged as quantitative, non-invasive biomarkers associated with early mortality and capable of distinguishing SAH from other chronic liver diseases and healthy individuals.

### Machine Learning Based Assessment of EBC Citrulline and Cadaverine for SAH Non-Survival Prediction

The two leading EBC metabolites, citrulline (C00327) and cadaverine (HMDB0002322), were independently cross-validated by HRMS in 36 additional SAH patients (25 survivors, 11 non-survivors; Test cohort 1, Supplementary Table S11; Supplementary Figure S4).

Targeted LC-MS quantified both metabolites, and the combined discovery and validation cohort (n=156 SAH patients segregated in to 70 % as training and 30% test) was used for machine-learning (ML) validation. Cadaverine and citrulline showed the highest accuracy and kappa statistics compared with established severity scores, with cadaverine demonstrating the strongest predictive performance in both EBC and plasma, including accuracy, sensitivity, specificity, and statistical significance (p<0.05; Figure 6A, Figure 6B; Supplementary Figure S5).

**Figure 6.**
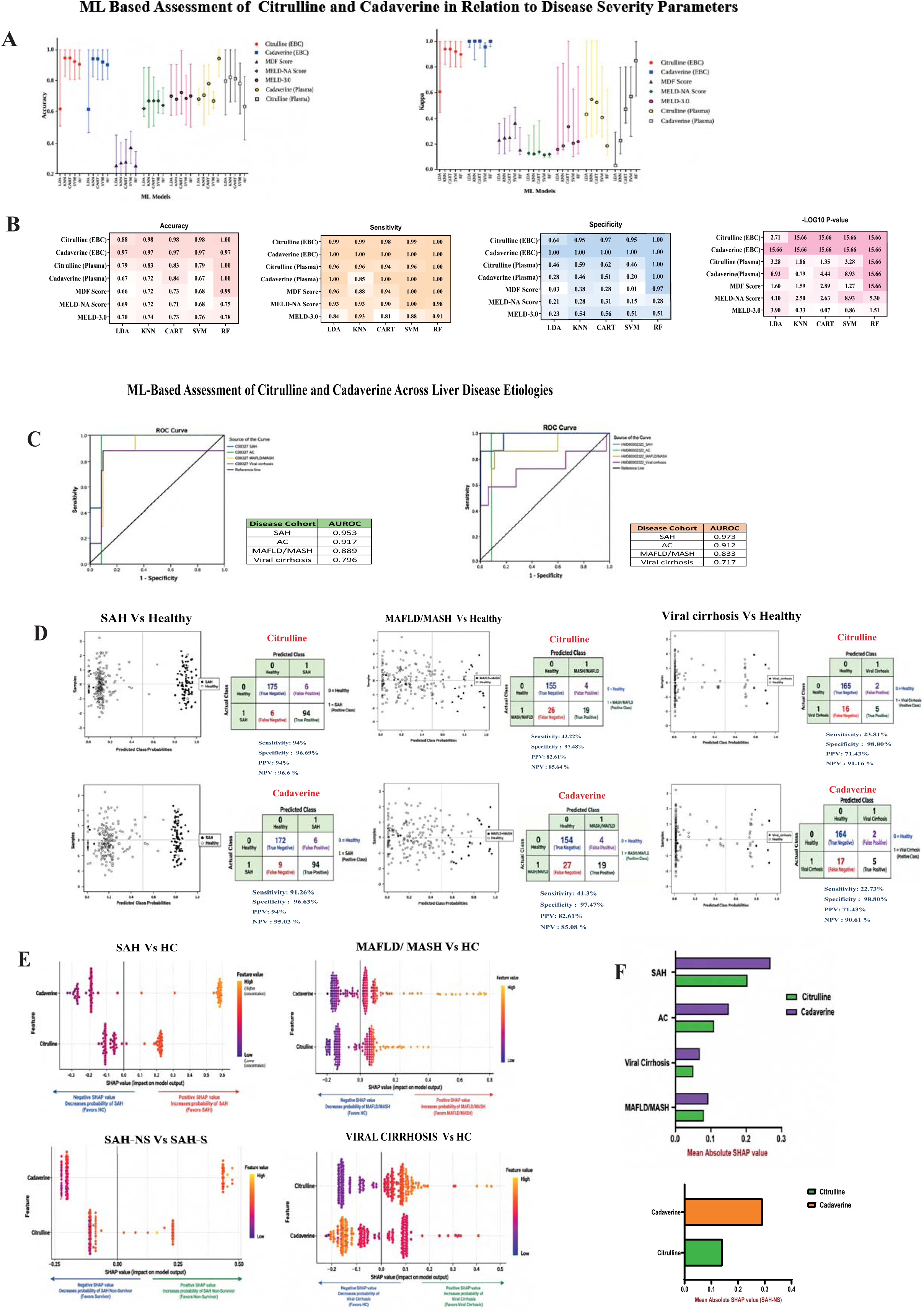
Machine Learning Based Assessment of EBC Citrulline and Cadaverine for SAH Non-Survival Prediction. **(A)** Accuracy and Kappa value of the different ML models for indicator identification in SAH patients **(B)** Accuracy, specificity, sensitivity, and p value of citrulline (C00327) and cadaverine (HMDB0002322) along with severity scores in EBC and plasma used to identify indicators associated with SAH non-survivors. **(C)** ROC curve analysis showing the diagnostic performance of Citrulline and Cadaverine across different liver disease etiologies, including SAH, AC, MAFLD/MASH, and viral cirrhosis. **(D)** Confusion matrix-based evaluation of Citrulline and Cadaverine for classification of SAH, MAFLD/MASH, and viral cirrhosis versus healthy controls, showing sensitivity, specificity, positive predictive value (PPV), and negative predictive value (NPV). **(E)** SHAP analysis illustrating the contribution of Citrulline and Cadaverine to model predictions for SAH versus healthy controls, MAFLD/MASH versus healthy controls, SAH non-survivors (SAH-NS) versus survivors (SAH-S), and viral cirrhosis versus healthy controls. SHAP values indicate the direction and magnitude of each metabolite’s contribution to model predictions **(F)** Mean absolute SHAP values showing the relative importance of Citrulline and Cadaverine across the evaluated liver disease etiologies and for SAH non-survival prediction

ML classification further demonstrated robust discrimination across liver disease etiologies. For citrulline, AUROC values were highest for SAH (AUC=0.953 and for cadaverine the AUROC was highest for SAH (AUC=0.973, Figure 6C). For SAH versus healthy controls, citrulline achieved 94.0% sensitivity, 96.69% specificity, 94.0% PPV, and 96.6% NPV, while cadaverine achieved 91.26% sensitivity, 96.63% specificity, 94.0% PPV, and 95.03% NPV (Figure 6D; Supplementary Figure S6). Both metabolites showed lower sensitivity but retained high specificity in MAFLD/MASH and viral cirrhosis, indicating etiology-dependent classification performance.

SHAP analysis confirmed substantial and distinct contributions of citrulline and cadaverine to disease classification, with mean absolute SHAP values demonstrating their relative importance across liver disease etiologies (Figure 6E and Figure 6F). Cadaverine exhibited a higher mean absolute SHAP value than citrulline in both the severe alcohol-associated hepatitis versus healthy control comparison and the non-survivor versus survivor model, indicating its greater relative contribution to disease discrimination and mortality classification, respectively. (Figure 6F). Collectively, these findings establish EBC citrulline and cadaverine as reproducible, interpretable ML features for SAH discrimination and early mortality-risk stratification, with strong performance across independent cohorts and liver disease etiologies.

### EBC-metabolomics derived Cadaverine differentially Modulate Neutrophil Function and Inflammatory responses

To investigate the causality linking metabolite-induced neutrophil activation to early mortality, primary human neutrophils were exposed to cadaverine and citrulline, followed by flow cytometry and global proteomic profiling (Figure 7A). Healthy neutrophils were treated with increasing concentrations of cadaverine (20-300 ng/ml) and citrulline (20-300 µM), alongside stimulation with mitogens, including lipopolysaccharide (LPS; 10 ng/mL) and phorbol 12-myristate 13-acetate (PMA; 10 ng/mL), while untreated neutrophils were included as controls. Flow-cytometric analysis of CD66b^+^/CD16^+^ neutrophils demonstrated distinct immunomodulatory responses to cadaverine and citrulline. Cadaverine treatment significantly enhanced TNF-α expression while concomitantly reducing IL-10 levels, indicating a shift towards a pro-inflammatory phenotype. Conversely, citrulline elicited a mixed cytokine response, with increased TNF-α and IL-10 expression, indicating concurrent pro- and anti-inflammatory signalling (Figure 7B). Given this ambiguous immunomodulatory profile, citrulline was not prioritized for further mechanistic investigation such as functional characterization by flow-cytometric and proteomic analysis to investigate its effects on neutrophil activation and associated molecular pathways.

**Figure 7.**
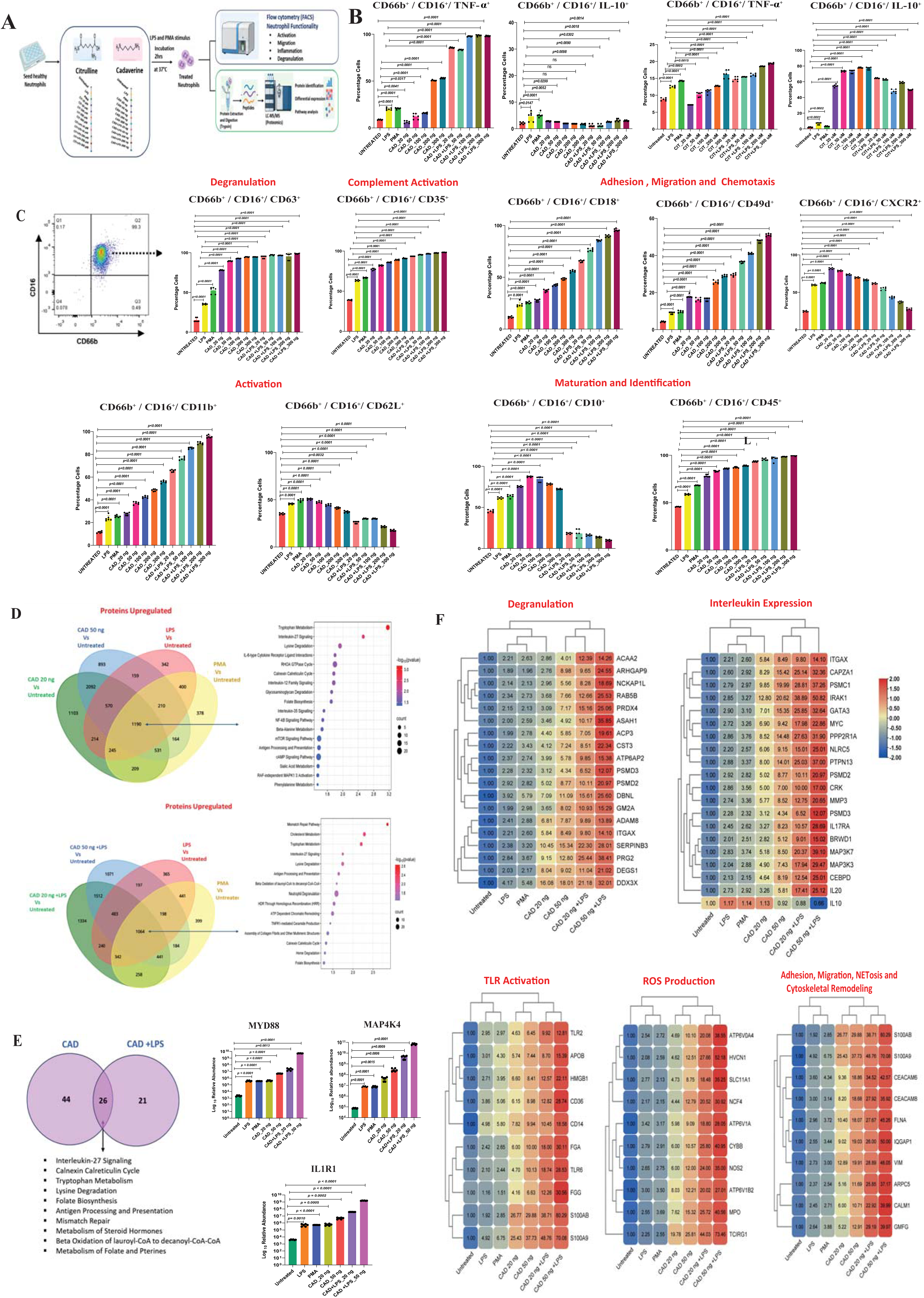
EBC-metabolomics derived Cadaverine differentially Modulate Neutrophil Function and Inflammatory responses. (A) Schematic representation of the experimental workflow for functional validation of cadaverine and citrulline in primary human neutrophils isolated from healthy individuals. (B) Flow-cytometric assessment of intracellular TNF-α and IL-10 expression in CD66b^+^/CD16^+^ neutrophils following cadaverine and citrulline treatment, demonstrating differential immunomodulatory responses to the two metabolites. (p<0.05;Mann-Whitney U test) (C) Flow-cytometric characterization of neutrophil functional responses, including activation (CD11b, CD62L), degranulation (CD63), complement-associated responses (CD35), maturation/identification (CD10, CD45), adhesion and migration-associated markers (CD18, CD49D and CXCR2), reactive oxygen species (ROS) production, and cytokine expression (TNF-α and IL-10), following treatment with cadaverine, LPS, PMA and their respective combinations. (p<0.05;Mann-Whitney U test) (D) Comparative global proteomic analysis of neutrophils following cadaverine, LPS and PMA stimulation. Venn diagrams depict the overlap of upregulated protein signatures across treatment groups, highlighting 1,190 upregulated proteins following cadaverine treatment alone and 1,064 upregulated proteins following cadaverine-plus-LPS stimulation. (p<0.05;Mann-Whitney U test). Pathway enrichment analysis of the shared upregulated proteins identified in cadaverine-treated and cadaverine-plus-LPS-stimulated neutrophils demonstrating associated biological pathways and functional processes. (E) Comparative pathway analysis of cadaverine-treated and cadaverine-plus-LPS-stimulated neutrophils, showing shared enriched pathways and the differential expression of inflammation-associated proteins, including MYD88, MAP4K4 and IL1R1 (p<0.05;Mann-Whitney U test) (F) Heatmaps depicting proteomic alterations in cadaverine-plus-LPS-treated neutrophils across functional categories associated with degranulation, interleukin-related signaling, Toll-like receptor (TLR) signaling, ROS production, and adhesion, migration, NETosis and cytoskeletal remodeling. Proteins displayed in the heatmaps were selected based on a fold change FC >1.5 and statistical significance (p<0.05), with heat map color gradients representing relative protein abundance across the indicated treatment conditions.

Notably, Cadaverine treatment in combination with LPS significantly enhanced neutrophil activation, as demonstrated by increased CD11b expression and concomitant reduction in surface CD62L levels (p<0.05). This response was accompanied by enhanced degranulation, reflected by increased CD63 expression (p<0.05), and elevated expression of adhesion- and migration-associated markers, including CD18 and CD49D, along with alterations in CXCR2 expression (p<0.05, Figure 7C). Moreover, the increased CD45 expression and concentration-dependent modulation of CD10 suggest treatment-induced changes in neutrophil phenotypic characteristics, potentially associated with altered leukocyte signaling and maturation-related process. Additionally, changes in CD35 expression further suggest modulation of complement-associated responses in neutrophils following cadaverine-plus-LPS stimulation (Figure 7C). Collectively, these findings suggest that cadaverine, particularly in the presence of LPS, modulates multiple aspects of neutrophil functionality, encompassing activation, degranulation, and adhesion and migration-related processes.

To further elucidate the molecular changes associated with cadaverine-induced neutrophil responses, global proteomic profiling was performed following treatment with 20 and 50 ng/ml cadaverine (a close concentration to what was seen as a youden index for Non survival SAH patients). Comparative analysis revealed 1,190 upregulated proteins following cadaverine treatment alone and 1,064 upregulated proteins under cadaverine-plus-LPS stimulation (Supplementary table 14 and supplementary table 15). Venn analysis demonstrated overlapping protein signatures among cadaverine, LPS and PMA treated neutrophils, suggesting that cadaverine activates neutrophil and shares inflammatory properties, similar to LPS and PMA. Subsequently, pathway enrichment analysis of these protein signatures highlighted pathways linked to NF-κB, mTOR and interleukin signaling, along with other biological processes (Figure 7D).

Proteins downregulated by cadaverine, LPS, and PMA were linked to Sphingolipid metabolism, Unfolded Protein Response (UPR), Regulation of Pyruvate Dehydrogenase complex, Folate Transport and Metabolism, TCA cycle regulation etc (Supplementary Figure S7, Supplementary Figure S8, Supplementary table 16 and supplementary table 17).

Furthermore, comparative pathway analysis revealed 26 shared pathways between cadaverine-treated and cadaverine-plus-LPS-stimulated neutrophils, indicating overlapping functional and inflammatory signaling networks. Changes in the expression of IL1R1, MYD88, MAP4K4, and other inflammation-associated proteins (FC>1.5, p<0.05) further demonstrated the alterations in inflammatory signalling pathways in neutrophils across treatment conditions (Figure 7E, Supplementary Figure S9)

Additionally, proteomic profiling of cadaverine-plus-LPS-treated neutrophils revealed significant alterations in proteins associated with degranulation [PSMD3, ITGAX, PRDX4, SERPINB3, and PSMD2 (FC>1.5, p<0.05)], interleukin-related signaling [MYC, S100B, IL17A, and IRAK1 (FC>1.5, p<0.05) ], ROS production [MPO, CYBB, SLC11A1, NCF4, and TCIRG1(FC>1.5, p<0.05)], and TLR-associated signaling [APOB, HMGB1, TLR2, and TLR6 (FC>1.5, p<0.05)] (Figure 7F). Given that cadaverine is generated through lysine decarboxylation during microbial and tissue-associated metabolic degradation, these proteomic signatures indicate that cadaverine, both in the presence and absence of LPS, modulates multiple neutrophil-associated inflammatory and functional pathways. These findings support its pro-inflammatory potential and provide a plausible mechanistic link between increased circulating and EBC cadaverine, heightened neutrophil-mediated inflammation and early mortality in SAH.

## DISCUSSION

In this study, we conducted a comprehensive analysis of the breath metabolome using exhaled breath condensate (EBC) and correlated the same with plasma metabolome in patients with severe alcohol related hepatitis and alcohol related cirrhosis and healthy controls. The primary aim was to identify non-invasive metabolic markers in EBC that are associated with early mortality, thereby facilitating prognostic evaluation in SAH patients. The identified metabolites were validated through LCMS/MS analysis and subsequently evaluated using machine learning approach. The principal outcomes of our investigation are summarized below.

First, the Breath Metabolome determined by EBC remains broadly consistent across variations in age, sex, dietary preferences and weight, indicating that it is a reliable measure of human metabolism. If the EBC is collected in the fasting state, it remains stable. The Breath Metabolome changes in the post-prandial state, as also happens with the plasma metabolome. The two correlate closely. In general, the minimal influence of demographic factors reduces confounding in biomarker identification and emphasizes the inherent stability of the baseline EBC metabolome. Consequently, EBC can be considered as a reliable, non-invasive matrix with strong potential for metabolic profiling and disease monitoring.

Second, we found that SAH exhibits a distinct Breath metabolic profile and the identified metabolite panel could be used for the stratification of patients with SAH.

Third, the substantial overlap between EBC and plasma metabolomic profiles show strong concordance and underscores the potential of EBC as a non-invasive surrogate for predicting systemic inflammation and stress and complication in SAH patients.

Fourth, we identified the panel of nine putative indicators (Citrulline (C00327), Cadaverine (HMDB0002322), Taurocholic acid (C05122), Pantothenic acid (C00864) Galactose-6-Phosphate(C01113), Xylitol-5-Phosphate (C02895, Adenosine (HMDB0000050), Glucosamine (HMDB0001514), Oleoylcarnitine (HMDB0005065) capable of distinguishing SAH from AC or healthy controls based on higher diagnostic value and fold change and significant p-value. The nine significantly upregulated EBC metabolites were positively correlated with their corresponding plasma metabolite levels. Furthermore, these metabolites showed strong positive associations with key clinical parameters as well as with disease severity scores. In contrast, they demonstrated inverse correlations with platelet count and ALBI score (r²> 0.85; p<0.05).

Fifth, Cox regression and Kaplan-Meier analysis revealed that Cadaverine (HMDB0002322) and Citrulline (C00327) showed highest diagnostic performance and independently predicted early 30 days mortality in SAH patients.

Sixth, using statistically stringent measures based on the p-value, FC, AUROC, RF and POD calculation, our results showed a panel of two EBC metabolites; Cadaverine (HMDB0002322) and Citrulline (C00327), which demonstrated the highest predictive performance in both EBC and plasma, exhibiting high accuracy, sensitivity, specificity, and statistical significance (p<0.05) for segregating SAH patients predisposed to early mortality.

The functional validation experiments demonstrated differential effects of cadaverine and citrulline on neutrophil inflammatory responses. Cadaverine induced a pro-inflammatory cytokine profile, characterized by increased TNF-α and reduced IL-10, whereas citrulline exhibited an opposing response, suggesting distinct immunomodulatory properties. These findings suggest that the metabolites identified in EBC may be associated with biologically relevant immune-regulatory processes. Cadaverine, particularly in combination with LPS, was associated with enhanced neutrophil activation and degranulation, reflected by increased CD11b and CD63 and reduced CD62L expression. Alterations in CD18, CD49D and CXCR2 further suggest modulation of adhesion- and migration-associated responses. These changes may be relevant to SAH, where neutrophil activation contributes to inflammatory responses and hepatic injury.

Proteomic profiling further revealed alterations in proteins associated with NF-κB, mTOR, interleukin, TLR and ROS-related pathways. The shared protein signatures across cadaverine-, LPS- and PMA-stimulated neutrophils, together with changes in MYD88, MAPK14 and DUSP1, suggest involvement of interconnected inflammatory signaling networks. Collectively, these findings indicate that cadaverine may influence multiple aspects of neutrophil inflammatory activity, particularly under inflammatory stimulation, while citrulline exhibits a contrasting cytokine response. These observations provide functional context for the EBC biomarkers identified in SAH, although validation in neutrophils from SAH patients is required to establish their disease-specific significance.

Overall, these findings identify EBC levels of cadaverine and citrulline as robust candidate indicators, with the random forest model as the preferred machine learning approach for stratifying SAH patients at risk of early mortality. The performance of these candidate biomarkers across multiple machine learning algorithms and liver disease etiologies, together with SHAP-based model interpretation, further supports their potential as non-invasive biomarkers for SAH risk stratification.

Citrulline and cadaverine appear to reflect complementary pathophysiological processes underlying disease severity and mortality in SAH. Citrulline, a key intermediate of the urea cycle, is intricately linked to hepatic nitrogen metabolism **[21]**. The elevation of Citrulline in the breath may indicate impaired hepatocellular function**[22]**, mitochondrial dysfunction[23], and disruption of ammonia detoxification, contributing to hyperammonemia[24] and the development of hepatic encephalopathy **[25]**. In parallel, increase breath levels of cadaverine,[26] a gut-derived biogenic amine produced through bacterial decarboxylation of lysine directly reflects perturbation in the gut-liver axis. Increased levels are suggestive of intestinal dysbiosis[27], enhanced gut permeability[27], and translocation of microbial metabolites, which can amplify systemic inflammation and endotoxemia[28].

Recently oral microbiota has been correlated to increase in predisposition to liver diseases. [29] In the gut, certain bacteria (eg *Escherichia coli* [30] *,Klebsiella pneumoniae [31], Pseudomonas aeruginosa[32]*) possess the enzyme lysine decarboxylase, which catalyzes the conversion of lysine into cadaverine. This reaction is part of bacterial acid stress response systems, helping microbes survive in low pH environments by consuming protons during decarboxylation[33]. Under conditions of dysbiosis-commonly seen in liver disease the abundance of such bacteria increases[34], resulting in increased cadaverine production. Simultaneously, a compromised intestinal-barrier[35] allows cadaverine and other microbial products (e.g lipopolysaccharides) to enter the portal circulation. In the liver, these compounds activate immune pathways (such as Kupffer cells)[36], promoting inflammation and contributing to disease progression in SAH[2].

Together, these metabolites reflect the interplay between hepatic metabolic failure and gut-derived inflammatory signaling, both of which are central to SAH pathophysiology [37]. Their strong association with adverse clinical outcomes suggests that the breath levels of these metabolites not only serve as indicators of disease severity [38] but also provide mechanistic insight into the progression toward disease severity and increased mortality risk. Importantly, their ability to predict mortality highlights their utility in early risk stratification [39], enabling prompt clinical intervention and effective patient management.

Therefore, our results suggest that, integrating breath-based metabolic markers such as cadaverine and citrulline into clinical workflows could revolutionise prognostic assessment in SAH by providing accessible, non-invasive, and real-time indicators of patient risk. This approach may facilitate the timely identification of high-risk SAH patients who would benefit from intensified monitoring and targeted therapies, ultimately improving clinical outcomes. Moreover, the adoption of EBC metabolomics in routine practice has the potential to standardise risk evaluation, reduce reliance on blood based studies and other invasive procedures, and support the development of dynamic and personalised management strategies in ARLD. As EBC profiling matures and protocols become more widely harmonised, it is poised to become a pivotal tool for both research and bedside decision-making, bridging the gap between molecular understanding and actionable clinical practice.

Our study is robust and strengthened by the inclusion of a validation cohort, supporting the reliability and reproducibility of the identified metabolite panel and predictive models; however, certain limitations still remain. The single-center design may limit generalizability across broader populations. In addition, metabolomic profiling was largely cross-sectional and performed at a single time point, restricting causal inference and limiting the ability to capture dynamic temporal changes during disease progression or treatment, warranting future longitudinal studies. There is also potential for residual confounding from unmeasured factors such as medications, comorbidities, and environmental exposures. Finally, while EBC offers a non-invasive approach, the lack of standardized protocols for its collection, processing, and analysis may affect consistency and reproducibility across clinical settings.

In conclusion, this study presents a first-in-class metabolomic profile of EBC from healthy subjects, patients with AC and SAH, highlighting the potential of EBC as a reliable, non-invasive matrix for metabolomic investigations. Our data shows the utility of EBC as an alternative to plasma metabolome, for major relevant metabolic profile. The findings show that SAH patients with high citrulline and cadaverine are at a high risk of early mortality. These metabolites reflect key pathophysiological processes, integrating hepatic metabolic dysfunction with gut-liver axis disruption and systemic inflammation, thereby offering mechanistic insight into disease progression. Importantly, their strong predictive performance confirmed first by LCMS/MS followed by machine learning approach, underscores their potential for early risk stratification. Collectively, our findings establish EBC-based breath metabolomics as a promising non-invasive platform for biomarker discovery and prognostication in SAH.

## Supporting information

10.6084/m9.figshare.35342419

## Abbreviations

AARC: Asian Pacific Association for the Study of the Liver-Acute-on-Chronic Liver Failure Research Consortium
AC: Alcohol-related cirrhosis
AKI: Acute kidney injury
ALBI: Albumin-bilirubin
ALP: Alkaline phosphatase
ALT: Alanine aminotransferase
ANOVA: Analysis of variance
APRI: AST to Platelet Ratio Index
ARLD: Alcohol-related liver disease
AST: Aspartate aminotransferase
AUC: Area under the curve
CART: Classification and Regression Trees
DEM: Differentially expressed metabolite
EBC: Exhaled breath condensate
FIB-4: Fibrosis-4 score
GGT: Gamma-glutamyl transferase
HC: Healthy control
HE: Hepatic encephalopathy
HCC: Hepatocellular carcinoma
HMDB: Human Metabolome Database
HR: Hazard ratio
ILD: Interstitial lung disease
KEGG: Kyoto Encyclopedia of Genes and Genomes
KM: Kaplan-Meier
KNN: K-nearest neighbors
LC-MS: Liquid chromatography-mass spectrometry
LDA: Linear discriminant analysis
LSM: Liver stiffness measurement
MASLD: Metabolic dysfunction-associated steatotic liver disease
MASH: Metabolic dysfunction-associated steatohepatitis
MDF: Maddrey’s discriminant function
MELD: Model for End-Stage Liver Disease
ML: Machine learning
NPV: Negative predictive value
PLS-DA: Partial least squares discriminant analysis
POD: Probability of detection
PPV: Positive predictive value
RF: Random forest
SAH: Severe alcohol-associated hepatitis
SAH-NS: Severe alcohol-associated hepatitis-non-survivor
SHAP: SHapley Additive exPlanations
SSM: Spleen stiffness measurement
SVM: Support vector machine

## Author’s contributions

Vasundhra Bindal (VB), Shiv Kumar Sarin (SKS) and Jaswinder Singh Maras (JSM) conceptualized the work. Clinical samples required for the study were provided by Shiv Kumar Sarin (SKS) and Rakhi Maiwall (RM). Vasundhra Bindal (VB) was responsible for sample processing and experimental work and were helped by Sushmita Pandey (SP), Neha Sharma (NS), Vipul Sharma (VS), Yash Magar (YM), Gaurav Tripathi (GT), Manisha Yadav (MY), Shimona Ahlawat (SA), Sanju Yadav (SY), Babu Mathew (BM) and Nupur Sharma (NS), Pushpa Yadav (PY), Rasmi Ranjan Muduli (RRM), Tanmay Majumdar (TM ). Data analysis was performed by Vasundhra Bindal (VB) and Sushmita Pandey (SP) under the guidance of Jaswinder Singh Maras (JSM). SS (Shvetank Sharma), and SKS (Shiv Kumar Sarin) proof read the manuscript and provided critical inputs. The manuscript was drafted by Vasundhra Bindal (VB) and Jaswinder Singh Maras (JSM). This manuscript has been approved by all authors.

## Data availability statement

All the data required to validate our findings are provided in the supplementary excel tables. In addition, the RAW data is available on request to the corresponding author.

## Declaration of Generative AI and AI assisted technologies

authors used artificial intelligence–assisted language tools, including Grammarly, ChatGPT and bio render solely for language editing, grammar correction, readability enhancement, and paraphrasing of selected text. All scientific content, literature interpretation, data synthesis, conclusions, and final manuscript preparation were performed and critically reviewed by the authors. The authors take full responsibility for the accuracy, integrity, and originality of the manuscript.

## References

[1] Rehm J, Samokhvalov AV, Shield KD. Global burden of alcoholic liver diseases. J Hepatol 2013;59:160–168.

[2] Gao B, Bataller R. Alcoholic liver disease: pathogenesis and new therapeutic targets. Gastroenterology 2011;141:1572–1585.

[3] Liu Y, Rong Z, Xiang D, et al. Detection technologies and metabolic profiling of bile acids: a comprehensive review. Lipids Health Dis 2018;17:121.

[4] Amathieu R, Triba MN, Goossens C, et al. Nuclear magnetic resonance based metabolomics and liver diseases: Recent advances and future clinical applications. World J Gastroenterol 2016;22:417–426.

[5] Gough G, Heathers L, Puckett D, et al. The Utility of Commonly Used Laboratory Tests to Screen for Excessive Alcohol Use in Clinical Practice. Alcohol Clin Exp Res 2015;39:1493–1500.

[6] Tan EY, Muthiah MD, Sanyal AJ. Metabolomics at the cutting edge of risk prediction of MASLD. Cell Rep Med 2024;5:101853.

[7] Horvath I, Hunt J, Barnes PJ, et al. Exhaled breath condensate: methodological recommendations and unresolved questions. Eur Respir J 2005;26:523–548.

[8] Hunt J. Exhaled breath condensate: an overview. Immunol Allergy Clin North Am 2007;27:587–596; v.

[9] Amann A, Costello Bde L, Miekisch W, et al. The human volatilome: volatile organic compounds (VOCs) in exhaled breath, skin emanations, urine, feces and saliva. J Breath Res 2014;8:034001.

[10] Murgia A, Ahmed Y, Sweeney K, et al. Breath-Taking Perspectives and Preliminary Data toward Early Detection of Chronic Liver Diseases. Biomedicines 2021;9.

[11] De Vincentis A, Vespasiani-Gentilucci U, Sabatini A, et al. Exhaled breath analysis in hepatology: State-of-the-art and perspectives. World J Gastroenterol 2019;25:4043–4050.

[12] Cajka T, Fiehn O. Toward Merging Untargeted and Targeted Methods in Mass Spectrometry-Based Metabolomics and Lipidomics. Anal Chem 2016;88:524–545.

[13] Lourenco C, Turner C. Breath analysis in disease diagnosis: methodological considerations and applications. Metabolites 2014;4:465–498.

[14] Fernandez-Peralbo MA, Calderon Santiago M, Priego-Capote F, et al. Study of exhaled breath condensate sample preparation for metabolomics analysis by LC-MS/MS in high resolution mode. Talanta 2015;144:1360–1369.

[15] Maras JS, Das S, Sharma S, et al. Baseline urine metabolic phenotype in patients with severe alcoholic hepatitis and its association with outcome. Hepatology communications 2018;2:628–643.

[16] Xu X, Ding H, You H, et al. Chinese Guidelines for Clinical Diagnosis, Treatment, and Management of Cirrhosis (2025). J Clin Transl Hepatol 2026;14:96–115.

[17] Konstantinidi EM, Lappas AS, Tzortzi AS, et al. Exhaled Breath Condensate: Technical and Diagnostic Aspects. ScientificWorldJournal 2015;2015:435160.

[18] Sol JA, Quindry JC. Application of a Novel Collection of Exhaled Breath Condensate to Exercise Settings. Int J Environ Res Public Health 2022;19.

[19] Sharma N, Bhat SH, Tripathi G, et al. Global metabolome profiling of COVID-19 respiratory specimen using high-resolution mass spectrometry (HRMS). STAR protocols 2022;3:101051.

[20] Sharma N, Yadav M, Tripathi G, et al. Bile multi-omics analysis classifies lipid species and microbial peptides predictive of carcinoma of gallbladder. Hepatology 2022;76:920–935.

[21] Zhou J, Sun X, Jiang P. The emerging roles of the urea cycle in tumor microenvironment and therapies. Trends Cancer 2025;11:1203–1219.

[22] Holecek M. Ammonia and amino acid profiles in liver cirrhosis: effects of variables leading to hepatic encephalopathy. Nutrition 2015;31:14–20.

[23] Adeva MM, Souto G, Blanco N, et al. Ammonium metabolism in humans. Metabolism 2012;61:1495–1511.

[24] Walker V. Ammonia metabolism and hyperammonemic disorders. Adv Clin Chem 2014;67:73–150.

[25] Butterworth RF. Pathogenesis of hepatic encephalopathy: new insights from neuroimaging and molecular studies. J Hepatol 2003;39:278–285.

[26] Tabor CW, Tabor H. Polyamines. Annu Rev Biochem 1984;53:749–790.

[27] Starkel P, Leclercq S, de Timary P, et al. Intestinal dysbiosis and permeability: the yin and yang in alcohol dependence and alcoholic liver disease. Clin Sci (Lond) 2018;132:199–212.

[28] Szabo G, Bala S. Alcoholic liver disease and the gut-liver axis. World J Gastroenterol 2010;16:1321–1329.

[29] Jin S, Cenier A, Wetzel D, et al. Microbial collagenase activity is linked to oral-gut translocation in advanced chronic liver disease. Nat Microbiol 2026;11:211–227.

[30] Iyer R, Williams C, Miller C. Arginine-agmatine antiporter in extreme acid resistance in Escherichia coli. J Bacteriol 2003;185:6556–6561.

[31] Kim JH, Kim HJ, Kim YH, et al. Functional Study of Lysine Decarboxylases from Klebsiella pneumoniae in Escherichia coli and Application of Whole Cell Bioconversion for Cadaverine Production. J Microbiol Biotechnol 2016;26:1586–1592.

[32] Fothergill JC, Guest JR. Catabolism of L-lysine by Pseudomonas aeruginosa. J Gen Microbiol 1977;99:139–155.

[33] Foster JW. Escherichia coli acid resistance: tales of an amateur acidophile. Nat Rev Microbiol 2004;2:898–907.

[34] Bajaj JS, Heuman DM, Hylemon PB, et al. Altered profile of human gut microbiome is associated with cirrhosis and its complications. J Hepatol 2014;60:940–947.

[35] Mutlu E, Keshavarzian A, Engen P, et al. Intestinal dysbiosis: a possible mechanism of alcohol-induced endotoxemia and alcoholic steatohepatitis in rats. Alcohol Clin Exp Res 2009;33:1836–1846.

[36] Szabo G. Gut-liver axis in alcoholic liver disease. Gastroenterology 2015;148:30–36.

[37] Liangpunsakul S, Puri P, Shah VH, et al. Effects of Age, Sex, Body Weight, and Quantity of Alcohol Consumption on Occurrence and Severity of Alcoholic Hepatitis. Clin Gastroenterol Hepatol 2016;14:1831–1838 e1833.

[38] Rudler M, Mouri S, Charlotte F, et al. Prognosis of treated severe alcoholic hepatitis in patients with gastrointestinal bleeding. J Hepatol 2015;62:816–821.

[39] Vaa BE, Asrani SK, Dunn W, et al. Influence of serum sodium on MELD-based survival prediction in alcoholic hepatitis. Mayo Clin Proc 2011;86:37–42.

