## Supplementary material for "Exhaled Breath Condensate Metabolomics Identifies Cadaverine linked to Hyper-inflammation and Poor Outcomes in Alcohol-Associated Liver Disease": 10.6084/m9.figshare.35342419

**TABLE OF CONTENTS**

1. Supplementary Methods ……………………………………………………... 3-12
2. Supplementary Results .……………………………………………………… 13-61
3. References …………………………………………………………………….. 62

**Supplementary methods**

**Patient and Methods-** In this cross-sectional study, Exhaled Breath Condensate (EBC) from 120 patients with alcohol-related cirrhosis (AC) and 120 with severe alcohol-associated hepatitis (SAH) were prospectively enrolled (December 2022 to July 2025) at the Institute of Liver and Biliary Sciences, New Delhi, India.In addition, an independent validation cohort comprising 36 patients with SAH was prospectively enrolled between August 2024 and December 2024 to validate the identified biomarkers and predictive models. At 30-day follow-up, 25 patients were classified as SAH survivors (SAH-S) and 11 patients as SAH non-survivors (SAH-NS)..

181 healthy individuals were also enrolled to establish baseline metabolome profiles in EBC, assessing postprandial, age, sex, and weight-related variations. The sample size was calculated for metabolomics research, ensuring a significance level of 5% and statistical power above 80%. Following recognised methods for determining sample size, at least 240 participants were required split evenly between AC and SAH groups. Healthy participants were provided with a standardized 580 kcal meal to evaluate postprandial variations in the EBC and plasma metabolomic profiles. All healthy volunteers enrolled in the study had no prior history of diseases such as diabetes, hepatitis B or C, HIV, hepatocellular carcinoma (HCC), coronary artery disease, or chronic renal failure. They also had no history of respiratory conditions, including asthma, chronic obstructive pulmonary disease , pulmonary tuberculosis, or interstitial lung disease. Additionally, none of the healthy participants reported smoking or alcohol consumption. In the disease group, patients with underlying features of chronic liver disease (e.g. hepatitis B or C infection), autoimmune liver disease, portal vein thrombosis, hepatocellular carcinoma, interstitial lung disease, gastrointestinal bleeding or liver transplantation within 90 days from the enrolment into the study were excluded

The diagnosis of severe alcohol associated hepatitis was based on the MDF score ≥32, MELD ≤ 27 at baseline visit, chronic alcohol consumption (≥ 60-80 grams of alcohol per day usually for the period of 5-10 years), recent onset of jaundice, coagulopathy complicated by ascites and hepatic encephalopathy. All 120 patients underwent transjugular liver biopsy, and a minimum of 10 portal spaces were analyzed before characterization of a patient as SAH^1^. Patients with cirrhosis of the liver due to chronic alcohol consumption were included as a disease control based on a combination of clinical, histopathological, clinical, biochemical, endoscopic and radiological criteria^2^. .Patients with SAH were clinically followed up until death or up to a period of 30 days. At 30 days, patients were categorised as SAH non-survivors (SAH-NS) or survivors (SAH-S).

**Additional Disease Controls:** An additional disease validation cohort comprising 15 patients with metabolic dysfunction-associated steatotic liver disease (MASLD), 15 patients with metabolic dysfunction-associated steatohepatitis (MASH), and 10 patients with viral cirrhosis was enrolled between January 2025 and May 2025 to validate the specificity and diagnostic performance of candidate biomarkers.

MASLD was diagnosed based on the presence of hepatic steatosis on imaging or histology in individuals with at least one cardiometabolic risk factor and without evidence of significant alcohol consumption or other competing causes of liver disease. MASH was diagnosed in patients with MASLD who additionally demonstrated steatohepatitis on liver histology ((≥5% hepatic steatosis on biopsy), together with at least one cardiometabolic risk factor and the absence of alternative causes of steatosis. ^3^Eligible cardiometabolic risk factors included:

- Overweight or obesity (BMI ≥23 kg/m² in Asian individuals);
- Type 2 diabetes mellitus or prediabetes;
- Hypertension (blood pressure ≥130/85 mmHg or treatment with antihypertensive medication);
- Hypertriglyceridemia (serum triglycerides ≥150 mg/dL or lipid-lowering therapy);
- Low HDL cholesterol (<40 mg/dL in men or <50 mg/dL in women, or treatment for dyslipidemia).

Patients with metabolic dysfunction-associated steatohepatitis (MASH) were identified based on the presence of metabolic dysfunction-associated steatotic liver disease (MASLD) accompanied by histological evidence of steatohepatitis. The histopathological criteria included hepatic steatosis, hepatocellular ballooning, and lobular inflammation ^4^. Patients with viral cirrhosis were diagnosed based on chronic hepatitis B virus (HBV) or hepatitis C virus (HCV) infection, along with clinical, biochemical, radiological, endoscopic, and/or histopathological evidence consistent with liver cirrhosis ^5^

**Exclusion Criteria** : Patients with hepatocellular carcinoma, portal vein thrombosis, acute-on-chronic liver failure, active gastrointestinal bleeding, recent liver transplantation (within 90 days), severe cardiopulmonary disease, interstitial lung disease, active systemic infection, HIV infection, pregnancy, or any concurrent chronic liver disease of a different etiology were excluded. For the MASLD and MASH cohorts, individuals with significant alcohol consumption (>20 g/day for females and >30 g/day for males), chronic viral hepatitis, autoimmune liver disease, Wilson’s disease, hemochromatosis, drug-induced liver injury, or other secondary causes of hepatic steatosis were excluded. All the procedures involved in the study were conducted following the Helsinki Declaration.This study was approved by the institute ethical committee (IRB approval no IEC/2022/93/MA07) and written informed consent was obtained from all participants enrolled in this study**.**

**EBC and plasma sample collection**

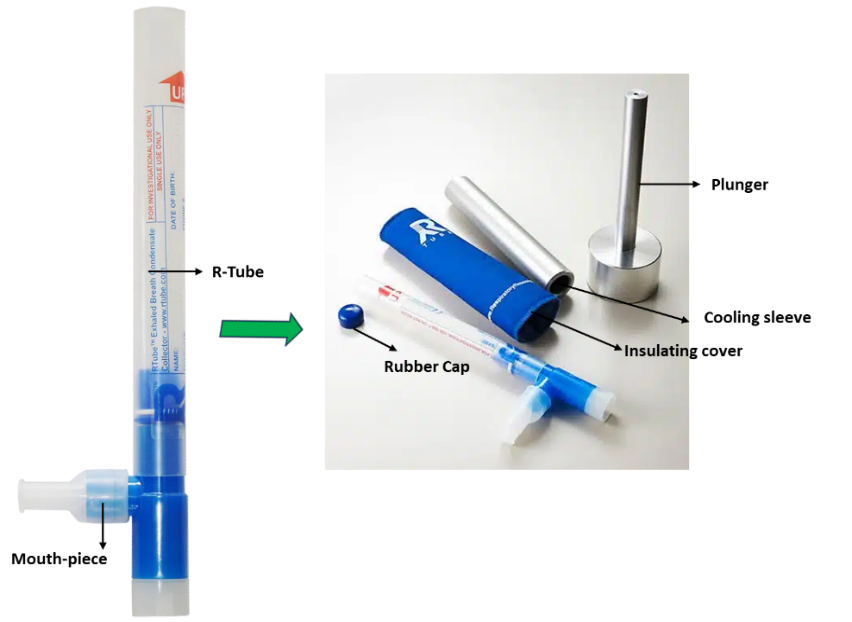
Baseline exhaled breath condensate (EBC) and corresponding plasma samples were collected from the study cohorts and subjected to high-resolution mass spectrometric analysis (LC-MS). Sample collection was performed after an overnight fasting of about 8-12 hours. The EBC samples were collected using R-Tube (Respiratory Research, Inc., Austin, TX, USA). R-Tube consists of a mouthpiece connected to a collection tube via a one-way valve^6^. An aluminium sleeve, pre-cooled in a -80°C freezer, surrounds the device to aid in sample collection. Using the plunger, 1.5-2 mL of EBC was collected by pipette, transferred into 2 mL microcentrifuge tubes, The samples were stored at -80 °C , until analysed ^7^.

**Fig.S1 Polypropylene-based R-tube collector:** The ability to pool the sample near the upper end of the tube allows for maximum sample recovery of 75-150 μL min^-1^ for a child and 100-250 μL min^-1^ for an adult at normal tidal breath

**Plasma Isolation:** Approximately 5 mL of blood was collected from patients with severe alcohol-associated hepatitis (SAH), alcohol-related cirrhosis (AC) and healthy participants using EDTA vacutainer tubes. The samples were centrifuged at 2000 × g for 15 minutes at 4 °C to isolate plasma, which was then stored at -80 °C until further analysis.

**EBC Metabolomics**

An organic phase extraction protocol was used to isolate metabolites from 2ml EBC .

Briefly, 2 mL of EBC was vacuum-dried and resuspended in 400 µL of RIPA lysis buffer, followed by centrifugation at 13,000 rpm for 10 minutes. The supernatant was collected for metabolomic analysis, while the remaining pellet was stored at -20 °C for further analysis. For metabolite extraction, 200 µL of EBC was mixed with 400 µL of methanol. Samples were incubated overnight at -20 °C to facilitate protein precipitation, followed by centrifugation at 13,000 rpm for 10 minutes. Then, the supernatant was transferred, vacuum dried, and reconstituted in 70 µl of 90:5:5 Standard Solution (90% water :5 % ACN: 5% internal standards + external standards). Fifty microliters (50 µL) of each sample solution was transferred into an HPLC vial for LC-MS run . The remaining 20 µL from each sample was collected into a separate tube to generate a pooled quality control (QC) sample, comprising aliquots from all study samples included in the analytical run. The pooled QC sample was subsequently analyzed at serial dilutions of 1:1, 1:2, 1:4, and 1:8 to assess analytical reproducibility and instrument performance^8^.

[Internal standards (Dinoseb: 1mg/ml; MCPA:1mg/ml; Dimetrazole:1mg/ml)	and

External standards (Cholesterol:0.1mg/ml; Colchicine:4mg/ml; Imparinine:2mg/ml; Roxithromycin: 2mg/ml; Amiloride: 1mg/ml; Atropine:2mg/ml)].

**Plasma Metabolomics**

We used the organic phase extraction method for metabolite extraction from plasma. In brief, 400 mL cold methanol (100% v/v) was added to 100 µL plasma samples were kept overnight at 20⁰C for protein precipitation, followed by 10-min centrifugation at 13,000 rpm. Then, the supernatant was transferred, vacuum dried, and reconstituted in 100 µl of 90:5:5 Standard Solution (90% water: 5% acetonitrile: 5% internal standards + external standards) at known concentrations. Eighty microliters (80 µL) of each sample solution was transferred into an HPLC vial for LC-MS run . The remaining 20 µL from each sample was collected into a separate tube to generate a pooled quality control (QC) sample, comprising aliquots from all study samples included in the analytical run. The pooled QC sample was subsequently analyzed at serial dilutions of 1:1, 1:2, 1:4, and 1:8 to assess analytical reproducibility and instrument performance^8^.

**Mass spectrometry analysis :** A total of 25µl samples were subjected to reverse-phase chromatography in C18 column (Thermo Scientific™25003102130: 3 µm, 2.1 mm, 100 mm) using ultra-high performance liquid chromatographic system (MS). Mobile phase A was 0.1 % formic acid and mobile phase B was 100% acetonitrile. In brief, the sample was passed through the column into the heated Electrospray (HESI) source of a Q-Exactive mass spectrometer (Thermo Scientific, San Jose, CA) and was analysed. The spray voltage was 3.7 kV in positive and −3.1 kV in negative ionisation mode. The heated capillary temperature was maintained at 360 °C and the sheath /auxiliary gas flow was set to 15 and 10 (arbitrary units), respectively.

Further, Compound Discoverer 3.3 was used to identify metabolite features (ThermoFisher Scientific, Waltham, United States). The features were annotated using ChemSpider, mzVault, and mzCloud. Identified and annotated features were subjected to log normalization and Pareto scaling using a MetaboAnalyst 6.0 (http://metaboanalyst.ca.) server. Each metabolite was annotated with its Kyoto Encyclopedia of Genes and Genomes (KEGG) or Human Metabolome Database (HMDB) ID. After filtration, the data were saved in .csv file format and subjected to statistical analysis^8^.

**Statistical Analysis for Metabolomics**

Statistical analysis were performed to identify differentially abundant metabolite features and assess their discriminatory potential among the study groups. Fold change (FC) analysis was performed to quantify the relative change in metabolite abundance between two groups, calculated as the ratio of the mean abundance of a metabolite in one group to that in the reference group. An FC value greater than 1.5 indicates increased abundance, whereas an FC value below 1.5 indicates decreased abundance. Statistical significance was assessed using p-values, with p<0.05 considered statistically significant. Wherever applicable, p-values were adjusted for multiple comparisons using the Benjamini-Hochberg method to control the false discovery rate (FDR), with an adjusted p-value (FDR)<0.05 considered statistically significant. Partial least squares-discriminant analysis (PLS-DA), a supervised multivariate classification method, was used to identify patterns in the metabolomic data and assess the separation between study groups. Heat map analysis was performed to visualize the relative abundance patterns and clustering of metabolite features. Random forest analysis, an ensemble machine-learning classification method based on multiple decision trees, was used to identify important metabolites contributing to group classification. Metabolite importance was evaluated using mean decrease in accuracy (MDA), which measures the reduction in model prediction accuracy when the values of an individual metabolite are randomly permuted. A higher MDA indicates a greater contribution of that metabolite to the classification performance

**Accuracy** = (TP + TN) / (TP + TN + FP + FN)

**Sensitivity** = TP / (TP + FN)

**Specificity** = TN / (TN + FP)

**Positive Predictive Value (PPV)** = TP / (TP + FP)

**Negative Predictive Value (NPV)** = TN / (TN + FN)

**SHAP-based model interpretation:**

To improve the interpretability of the machine learning models, **SHAP (SHapley Additive exPlanations) analysis** was subsequently performed for the Random Forest model using **R version 4.4.3**. The randomForest**,** kernelshap **and** shapviz packages were used for model construction, SHAP value estimation, and visualization, respectively.

A Random Forest model was trained using the processed metabolomic dataset. SHAP values were calculated using the **Kernel SHAP approach**, with the model output defined as the predicted probability of the **target** class. The resulting SHAP values quantified the contribution of individual metabolites to the model predictions. **Mean absolute SHAP values** were calculated for each metabolite and used to rank features according to their overall contribution to model prediction.

**Absolute quantification of Metabolite biomarkers**

Citrulline (CAS Number: 13594-51-9) and Cadaverine (CAS Number: 462-94-2) were purchased from SIGMA. Solutions of different concentrations were prepared for both Citrulline and cadaverine. Duplicates of each concentration were analysed using LC-MS/MS. A linear calibration curve was constructed with concentration on x-axis and relative abundance on y-axis. Concentration of citrulline and cadaverine in SAH patients were calculated using the R^2^> 0.995 value from the straight line equation.

**Neutrophil isolation and Functional studies :** Peripheral blood (20 mL) was obtained from healthy adult donors and neutrophils were isolated using GranuloSep™ GSM 1119 and HiSep™ LSM 1077 by density gradient centrifugation in 15 ml falcon. The sample was centrifuged at 700g for 35 minutes, granulocyte layer was carefully transferred to a new tube, washed with PBS, and centrifuged again at 2500 rpm for 5 minutes. The yield was evaluated using microscopy, flow cytometry.

**Treatment :** 1 × 10⁶ cells/mL. neutrophils were incubated under standard culture conditions (37 °C, 5% CO₂) and treated for 2 h with increasing concentrations of cadaverine (20-300 ng) and citrulline (20-300 µM) , alongside stimulation with mitogens, including lipopolysaccharide (LPS; 10 ng/mL) and phorbol 12-myristate 13-acetate (PMA; 10 ng/mL), while untreated neutrophils served as controls.

**Flow Cytometry**

Following treatment, neutrophils were fixed, permeabilised, and stained with fluorochrome-conjugated antibodies against activation, adhesion, migration, and inflammatory markers, including CD11b, CD16, CD62L, CD63, CD66b, CD10, CD45, CD18 , CD49d, CD35, CXCR2, TNF-α, and IL-10. Data were acquired and analyzed using flow cytometry to evaluate neutrophil activation and immune responses.

For surface marker staining, cells were washed with phosphate-buffered saline (PBS) and incubated with fluorochrome-conjugated monoclonal antibodies against surface markers of activation, migration, adhesion, and degranulation for 30 min at room temperature in the dark. The antibody panel included CD62L (BUV395, CAS: 565219), CD11b (BUV496, CAS: 569702), CD16 (BV510, CAS: 563830), TNF-α (BV650, CAS: 563418), CXCR2 (BV786, CAS: 744200), CD66b (PerCP-Cy5.5, CAS: 570599), CD63 (PE-Cy7, CAS: 561982), and IL-10 (APC-R700, CAS: 567013), CD18 (APC, CAS :551060) , CD49d (BV421, CAS:565277) , CD45( APC.CY7,CAS: 561863) ,CD10 (BV605,CAS: 663986) and CD35 (FITC,CAS: 555452). Following surface staining, cells designated for intracellular cytokine detection were fixed and permeabilized using 140 µL of Cytofix/Cytoperm solution (BD Biosciences, Cat. #554714) for 10 min at room temperature. Cells were then washed with 1× Perm/Wash buffer (BD Biosciences) and incubated with fluorochrome-conjugated antibodies against intracellular targets for 20 min at room temperature in the dark.

After staining, cells were washed, resuspended in PBS, and subjected to single-color compensation controls. Data acquisition was performed on a BD FACSAria™ Fusion II flow cytometer (BD Biosciences). A minimum of 100,000 events per sample were collected using identical instrument settings across all experimental runs.

Flow cytometric data were analyzed using FlowJo software version 10.8 (BD Biosciences). Quality control steps included time-based gating, exclusion of debris, doublet discrimination (FSC-A vs. FSC-H), and live/dead cell discrimination. Neutrophils were identified based on forward- and side-scatter properties and CD16/CD66b expression. Gating strategies were standardized and applied uniformly to all samples to ensure consistency and reproducibility.

**Neutrophil Proteomics**

Protein lysates (50 μg) from isolated neutrophils were reconstituted in 200 μL ammonium bicarbonate (ABC) buffer, reduced with 20 μL 10 mM dithiothreitol (DTT) at 60°C for 1 h, then alkylated with 15 μL 10 mM iodoacetamide (IAA) for 30 min in the dark. Samples were digested with 10 μL sequencing-grade trypsin (Promega, Cat. No. V5280) at 37°C for 20–24 h, and digestion was stopped with 5 μL concentrated formic acid. Post-digestion, peptides were purified using C18 stage tips (Sigma™, Cat. No. 66883-U) to remove salts, detergents, and other impurities that could interfere with mass spectrometric analysis.. The cleaned peptide mixtures were then lyophilized to dryness and subsequently reconstituted in 0.1% formic acid before LC-MS/MS analysis^11^.

**Mass spectrometry analysis:**

High-resolution mass spectrometric analysis was performed on a Vanquish™ Neo Ultra High-Performance Liquid Chromatography (UHPLC) system (Thermo Scientific, CA) interfaced online with a Q Exactive™ Plus Hybrid Quadrupole Orbitrap™ Mass Spectrometer (Thermo Scientific, CA). Chromatographic separation was initially performed using a PepMap Neo Trap Cartridge (100 Å, 5μm, 0.3 × 5 mm, Thermo Fisher Scientific), followed by analytical separation on a PepMap RSLC C18 reverse-phase nano LC column (75 μm × 50 cm, 2 μm, 100 Å, Thermo Fisher Scientific). The separation was carried out at a flow rate of 300 nL/min using a binary gradient system: mobile phase A (0.1% formic acid in water) and mobile phase B (80% acetonitrile with 0.1% formic acid in water). The peptides were analyzed using a mass spectrometer with the collision-induced dissociation mode with the electrospray voltage was 2.3 kV. Analysis on the orbitrap was performed with full scan MS spectra with a resolution of 70,000 from m/z 350 to 1800. The MS/MS data was analyzed by Proteome Discoverer (version 2.3, Thermo Fisher Scientific, Waltham, MA, United States) using the uniprot homo sapiens (Human) database (UP000005640) and human proteome with Mascot algorithm (Mascot 2.4, Matrix Science). Significant proteins were identified at (p < 0.05) and q values (p < 0.05). The threshold of false discovery rate was kept at 0.05. The identified proteins were subjected to standard statistical analysis and pathway analysis^11^.

**Statistical Methods for Proteomic Analysis**

Data for proteome analysis was log normalized and subjected to Pareto scaling this was followed by calculation of Log2 Fold change for each pair of comparing group. Differentially expressed proteome, were identified at p<0.05 and fold change >± 1.5 FC.. To interpret the biological relevance of observed changes, pathway enrichment analyses were conducted using the Kyoto Encyclopedia of Genes and Genomes (KEGG) and Reactome databases.

**Fig. S2**	ddMS2 Spectra of 84 Metabolites illustrating their fragmentation patterns with assigned ions and corresponding molecular structures, identified in EBC pool samples (Quality control)

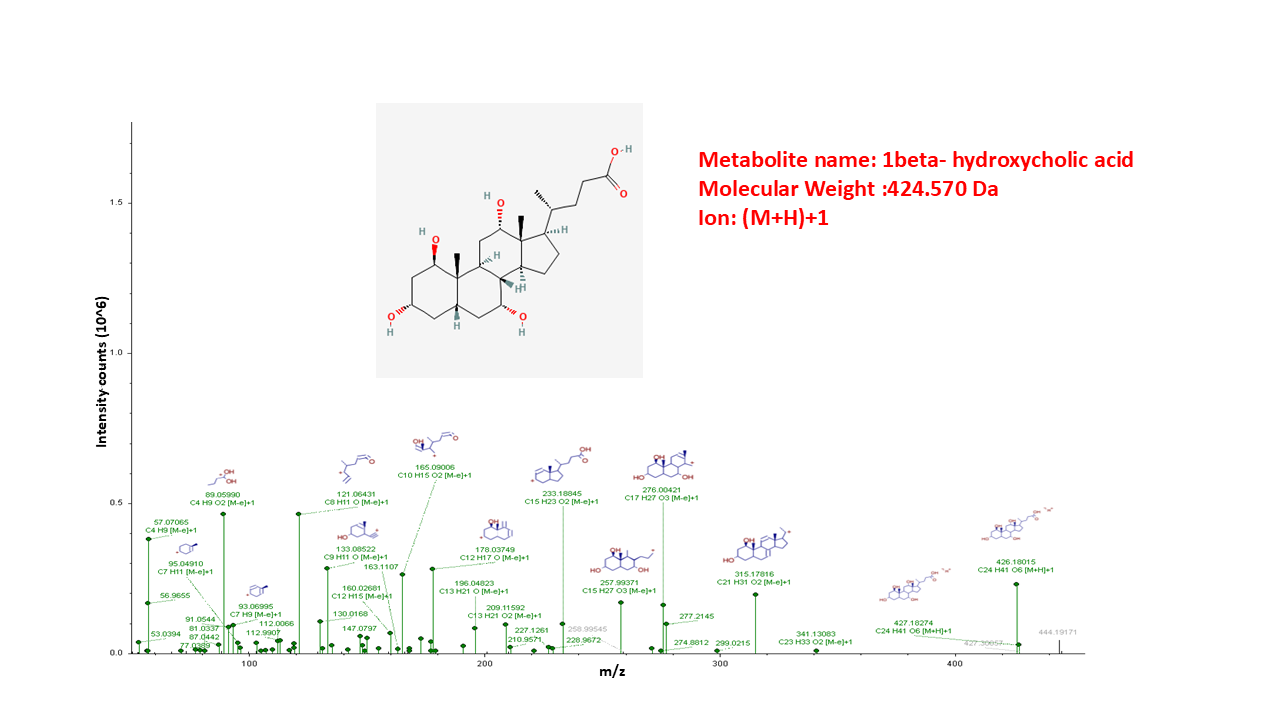
**1.**

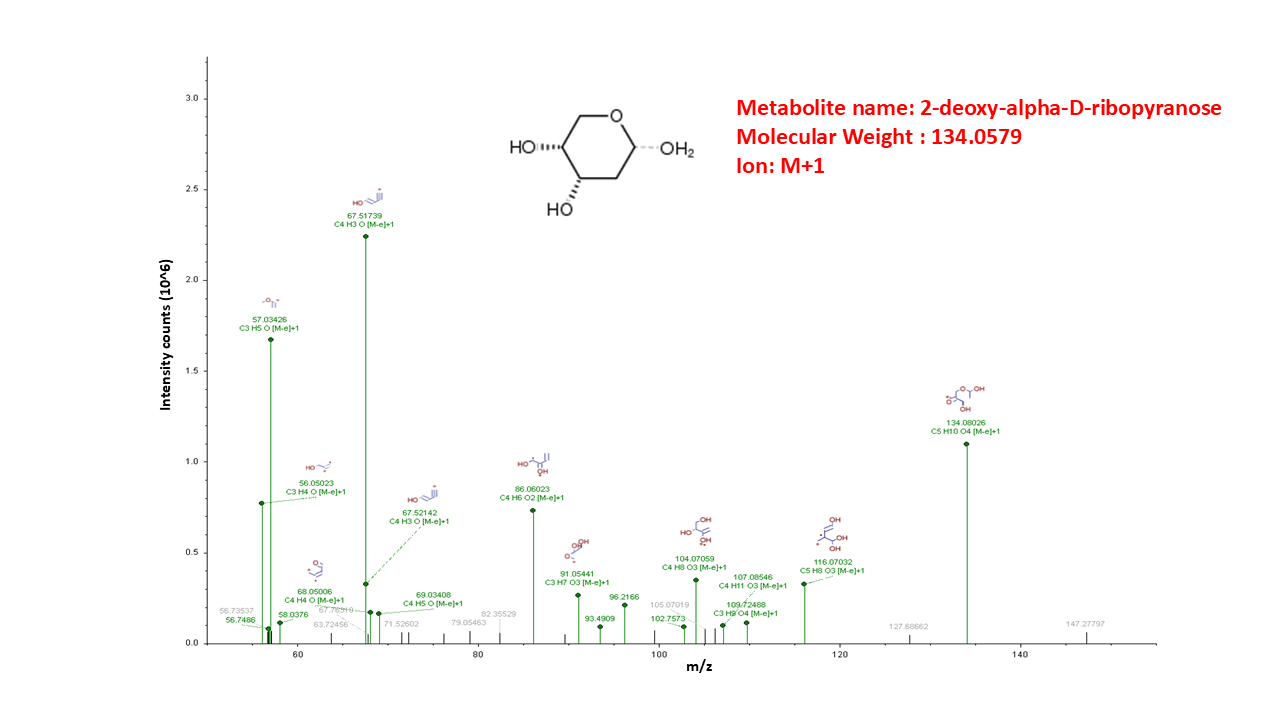

**2.**

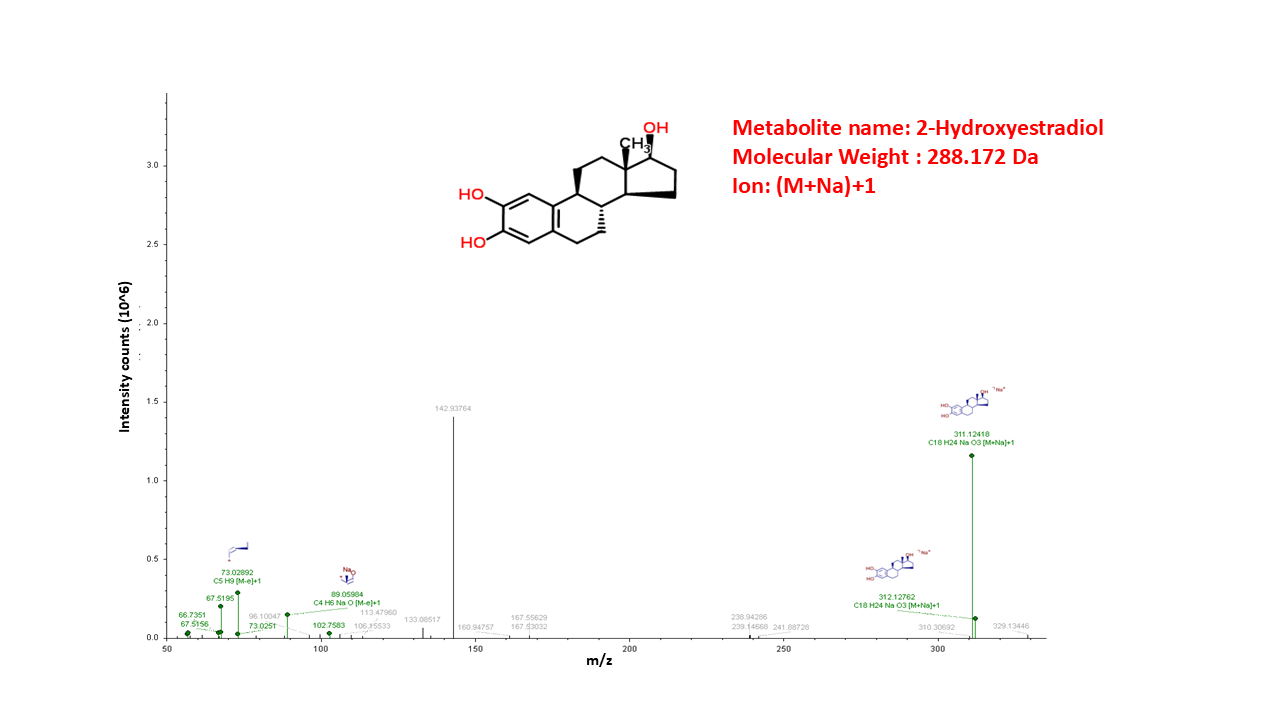
**3.**

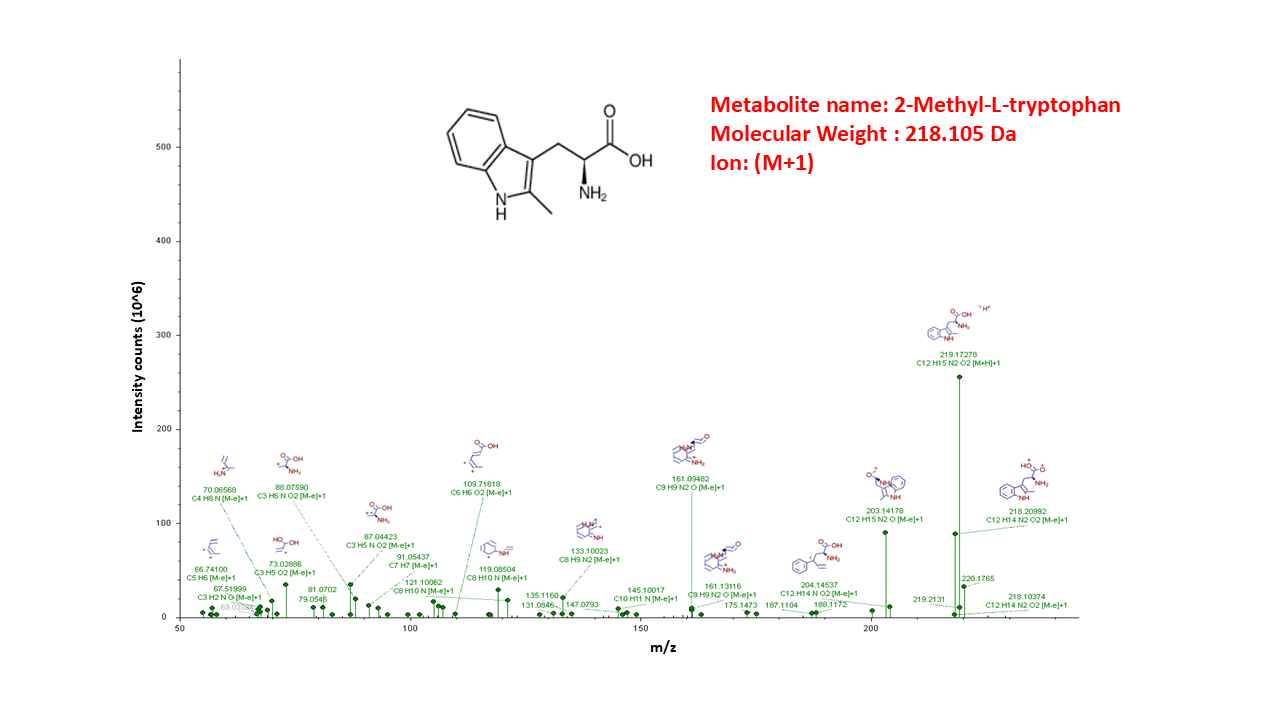

**4.**

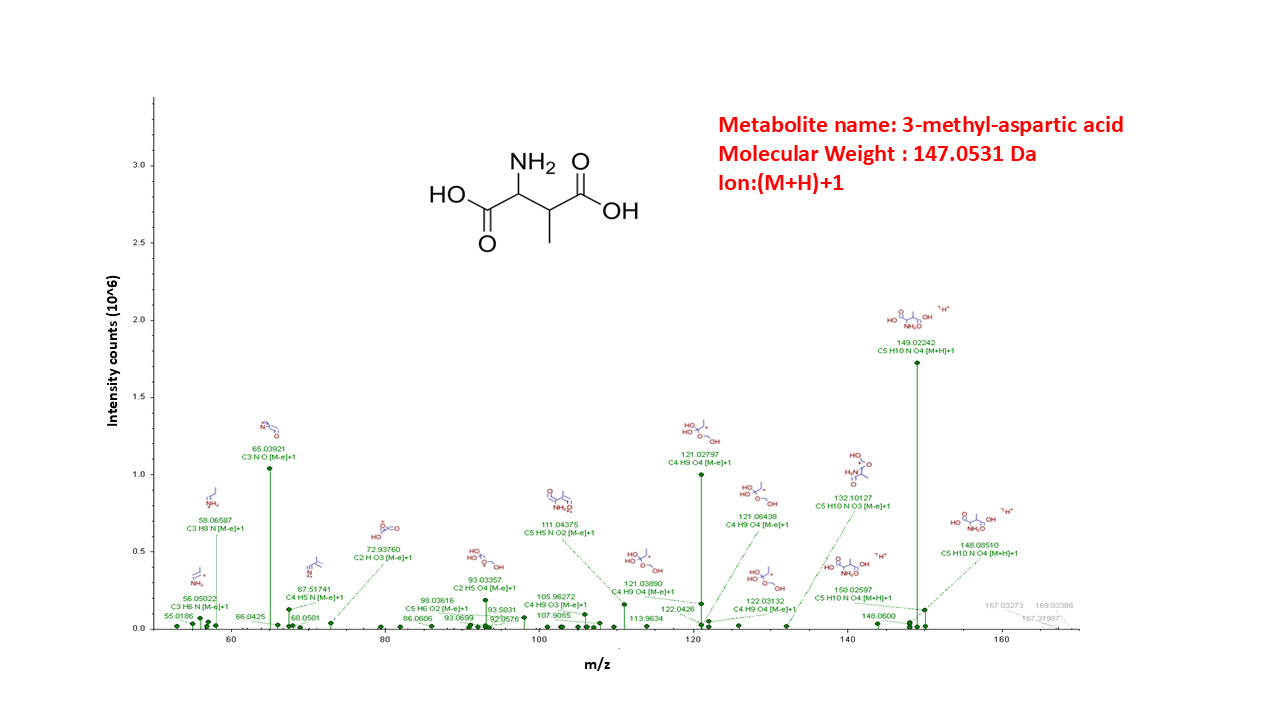
**5.**

**6.**

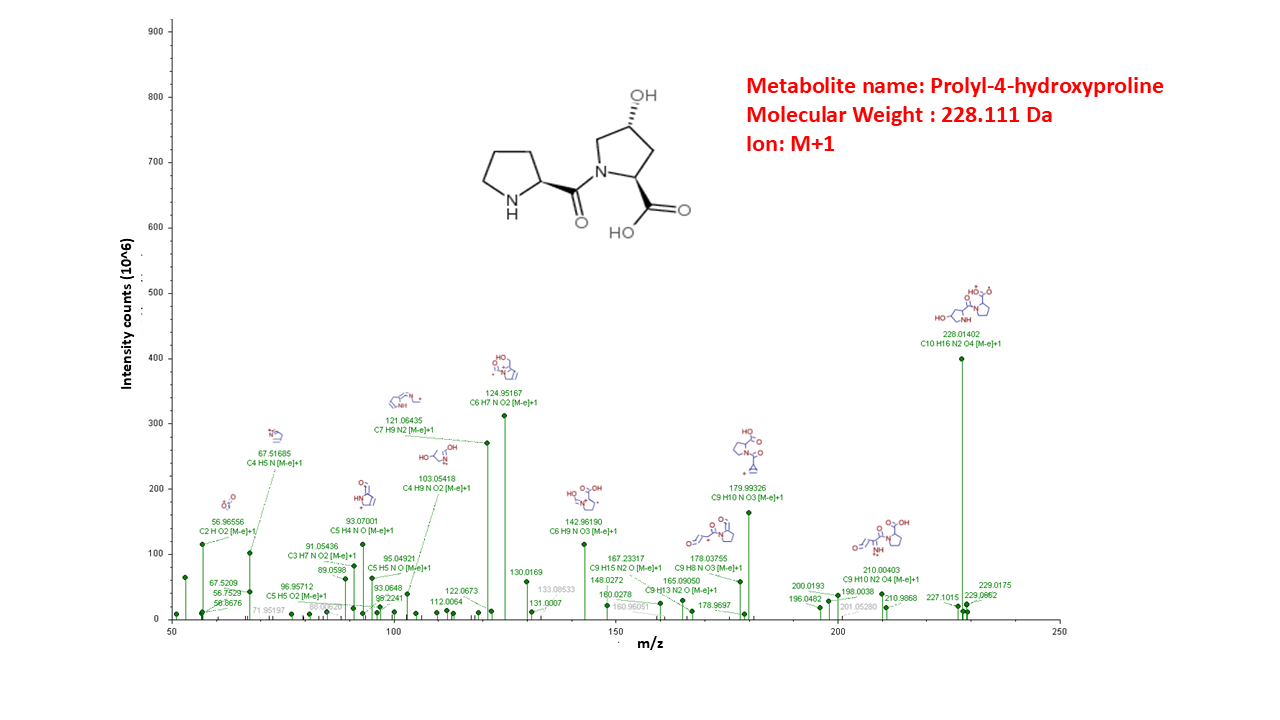

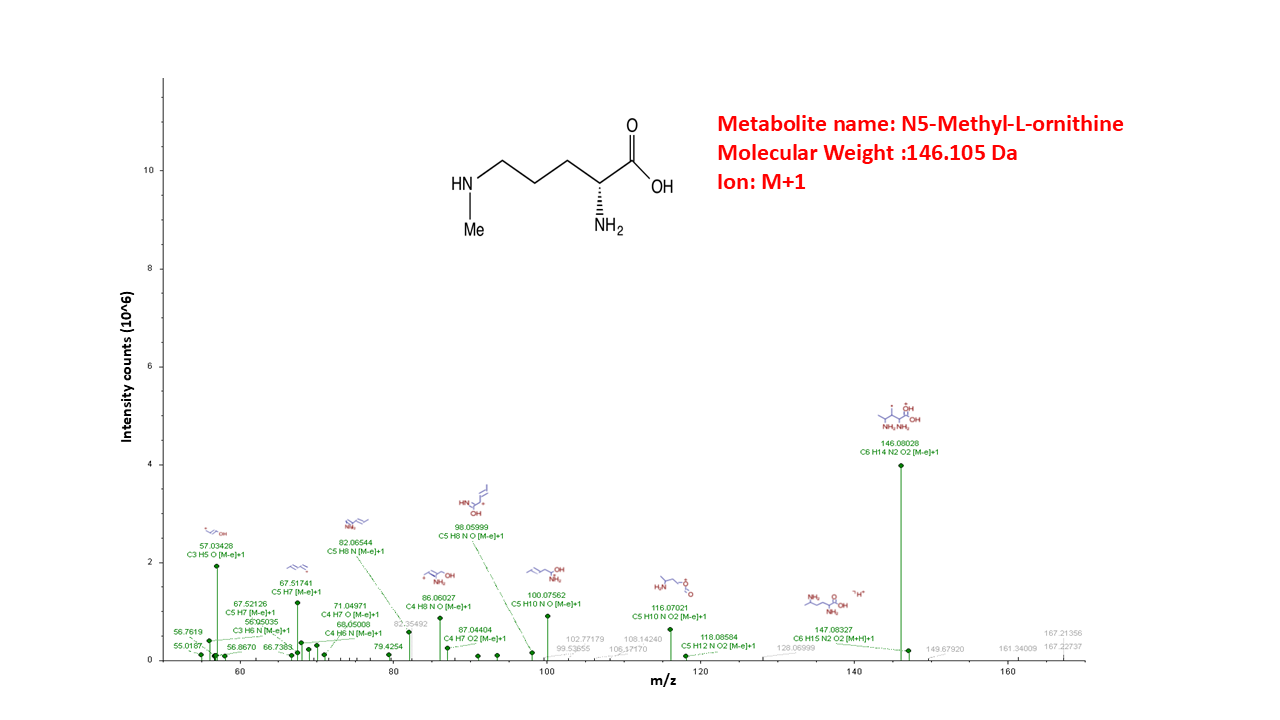
**7.**

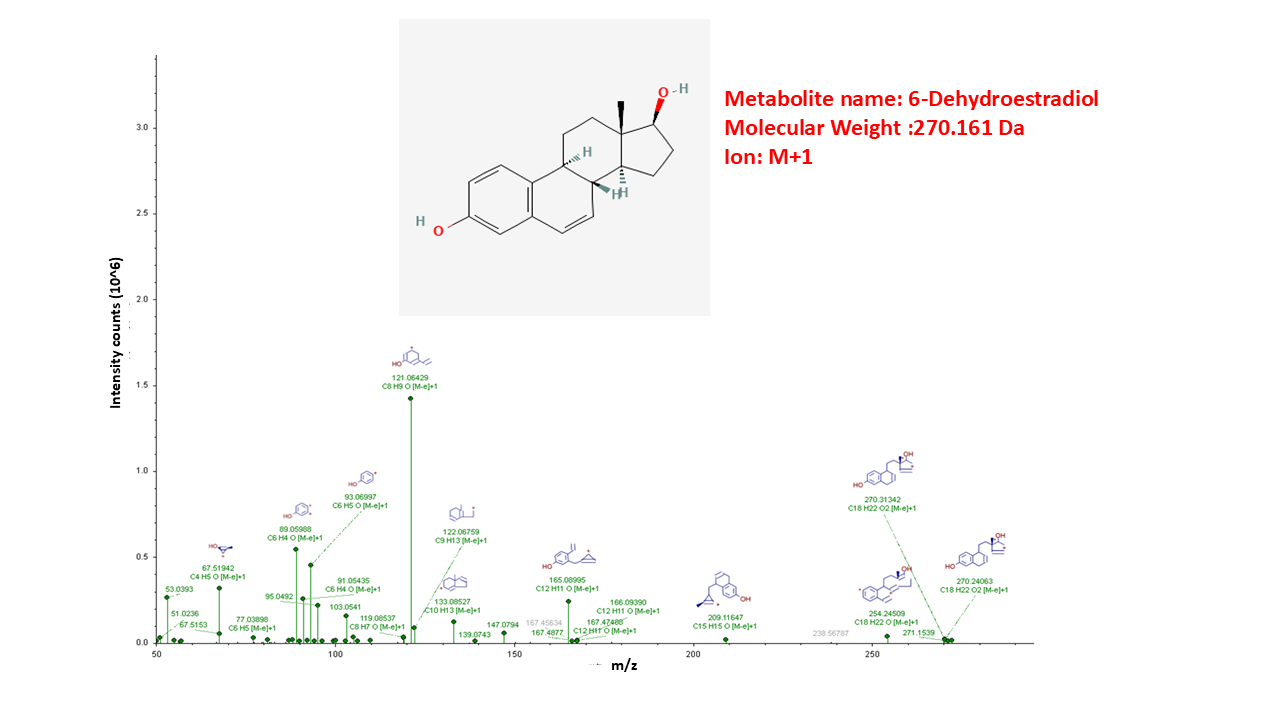

**8.**

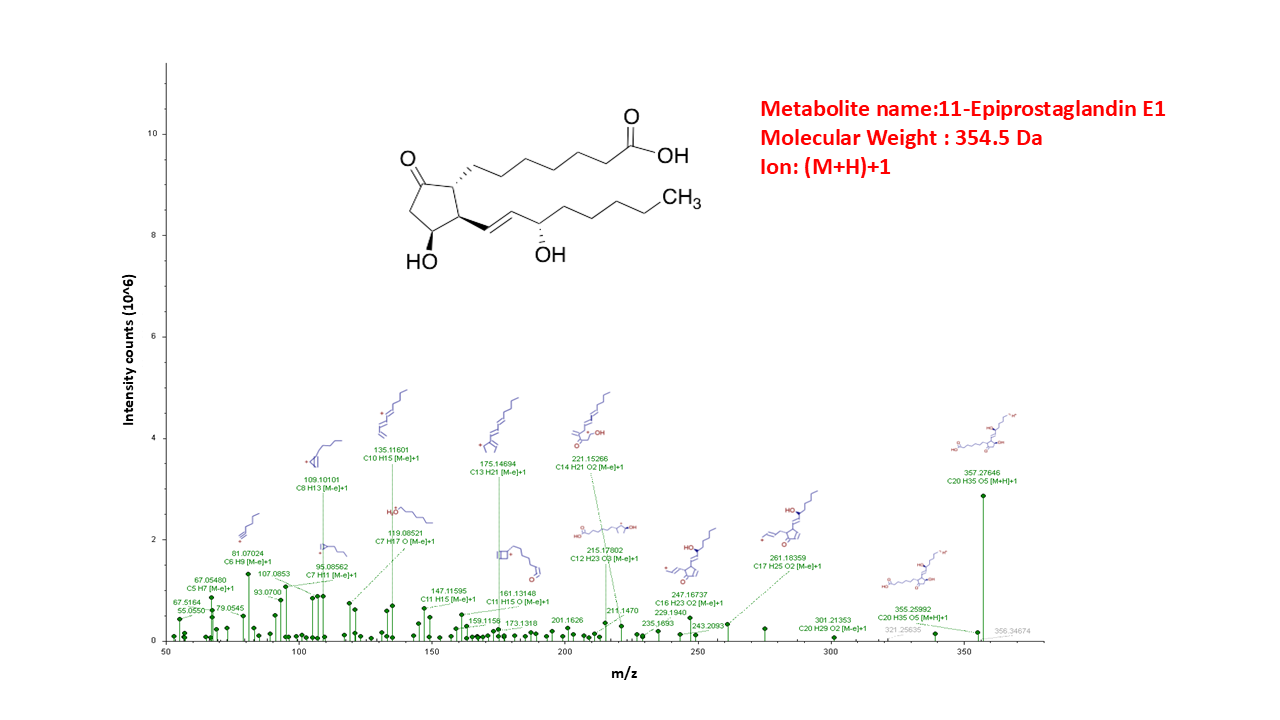

**9.**

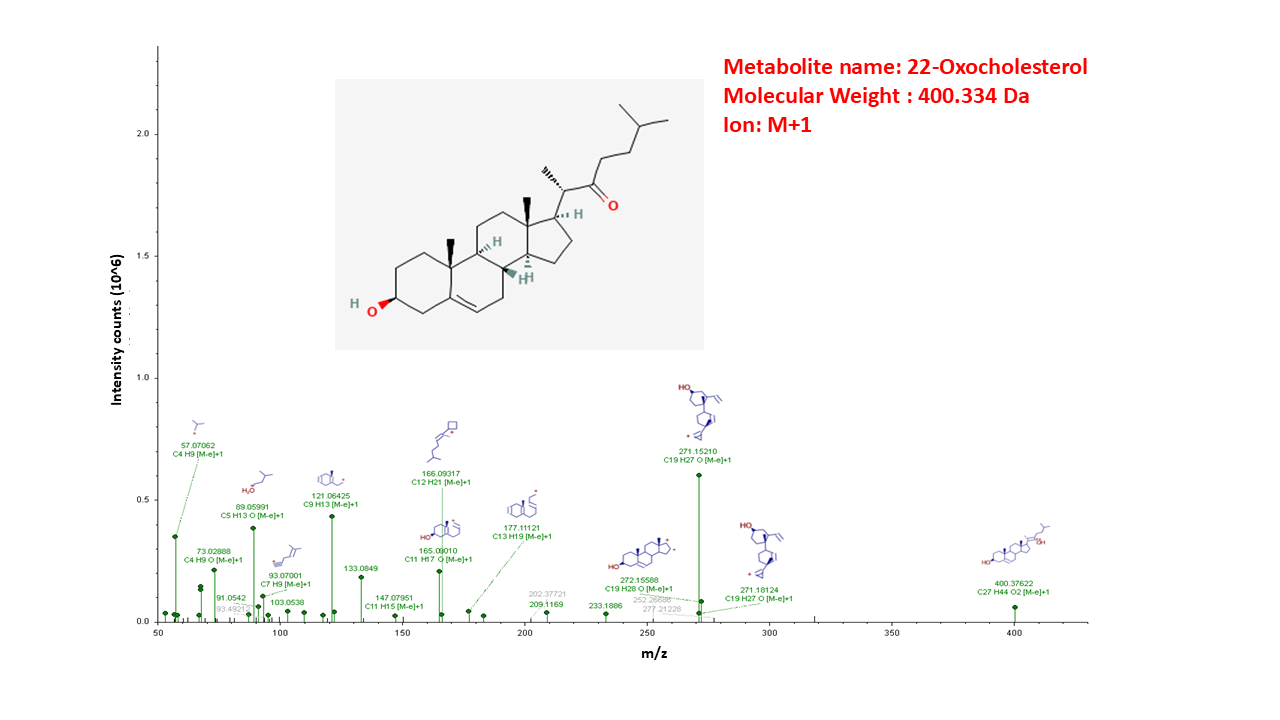

**10.**

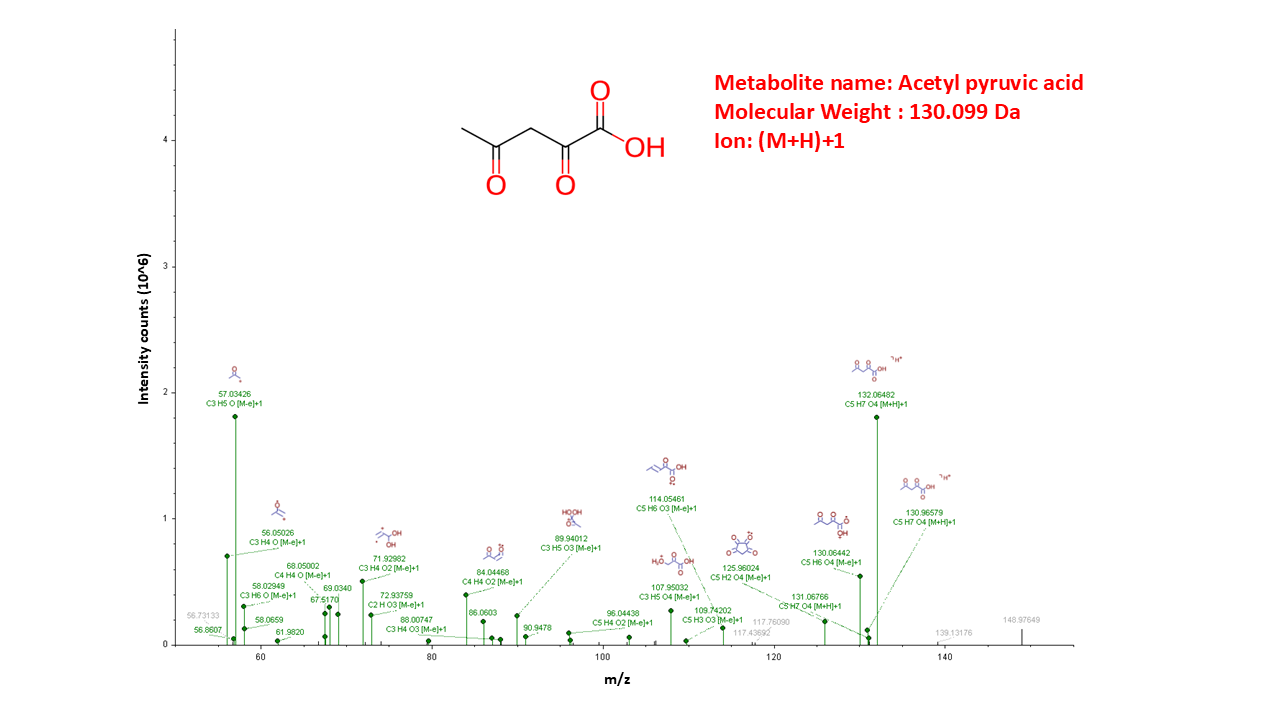

**11.**

**12.**

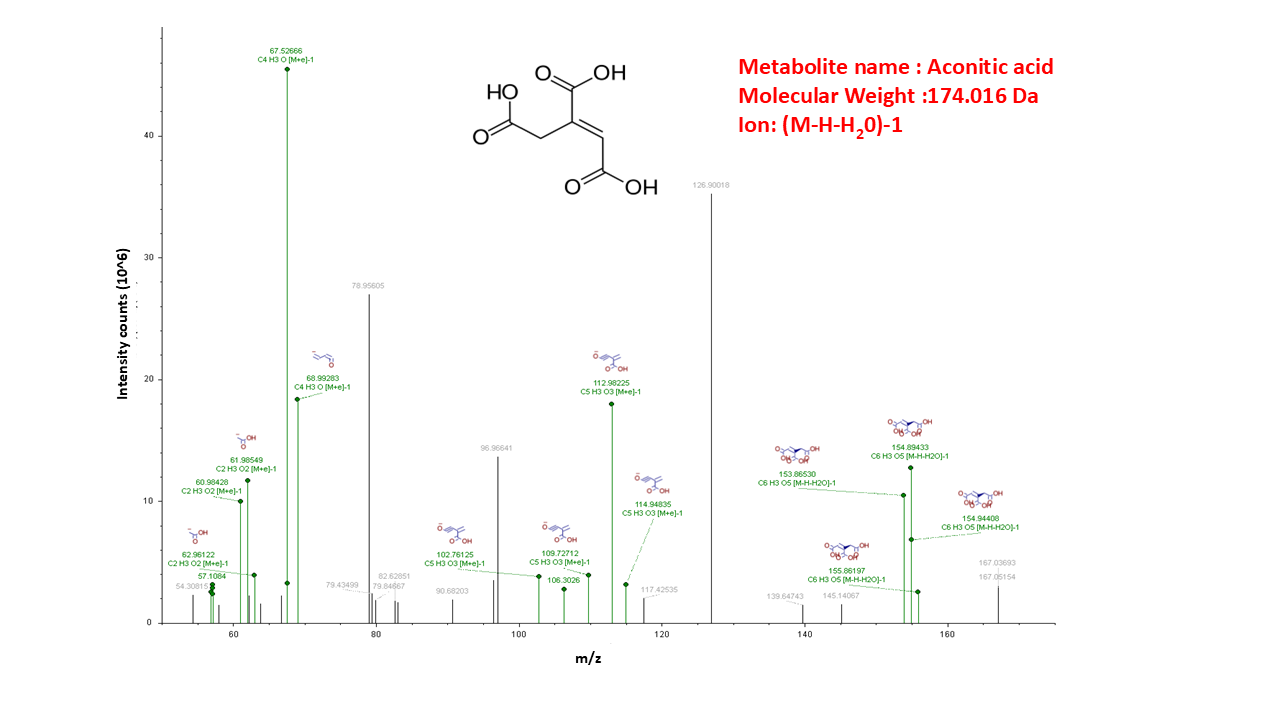

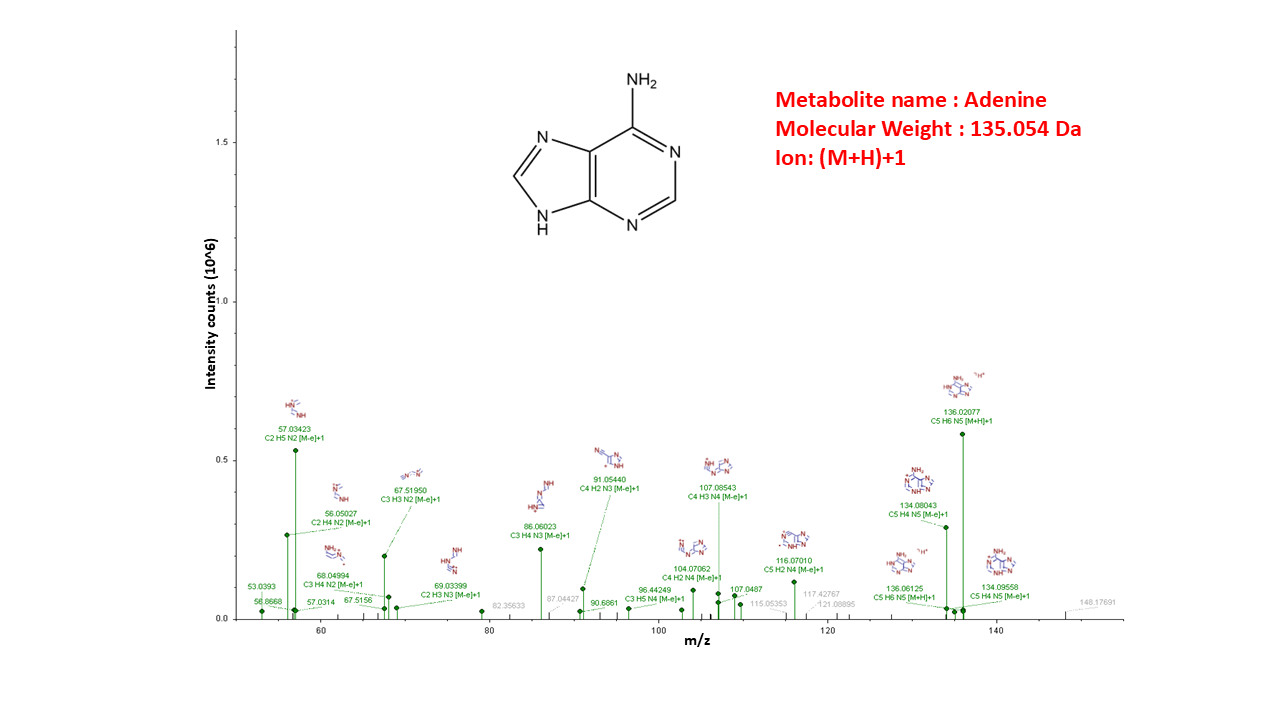

**13.**

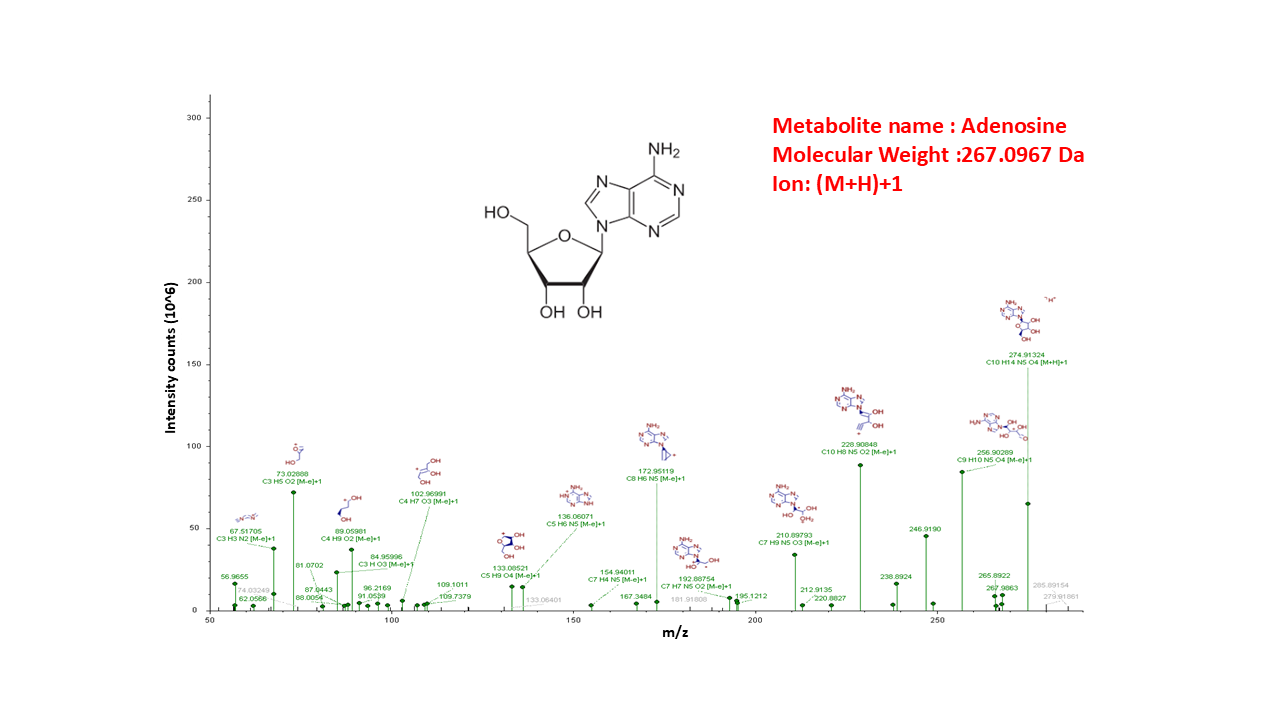

**14.**

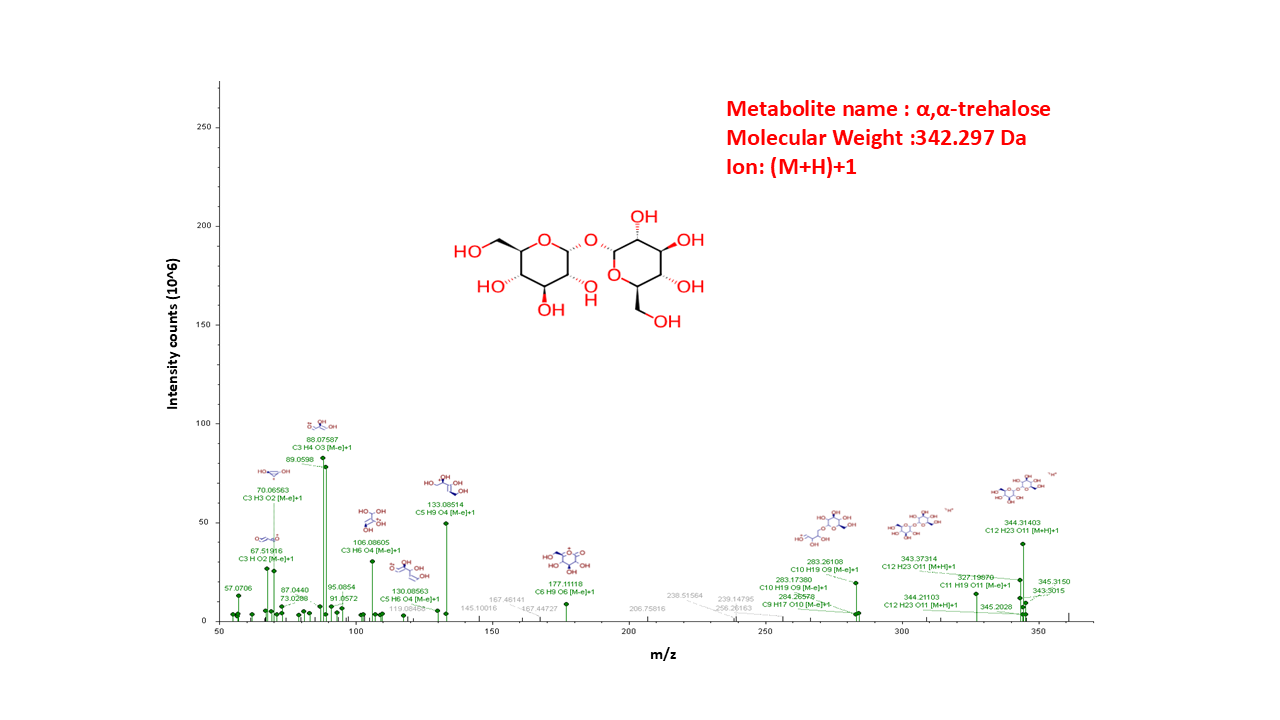

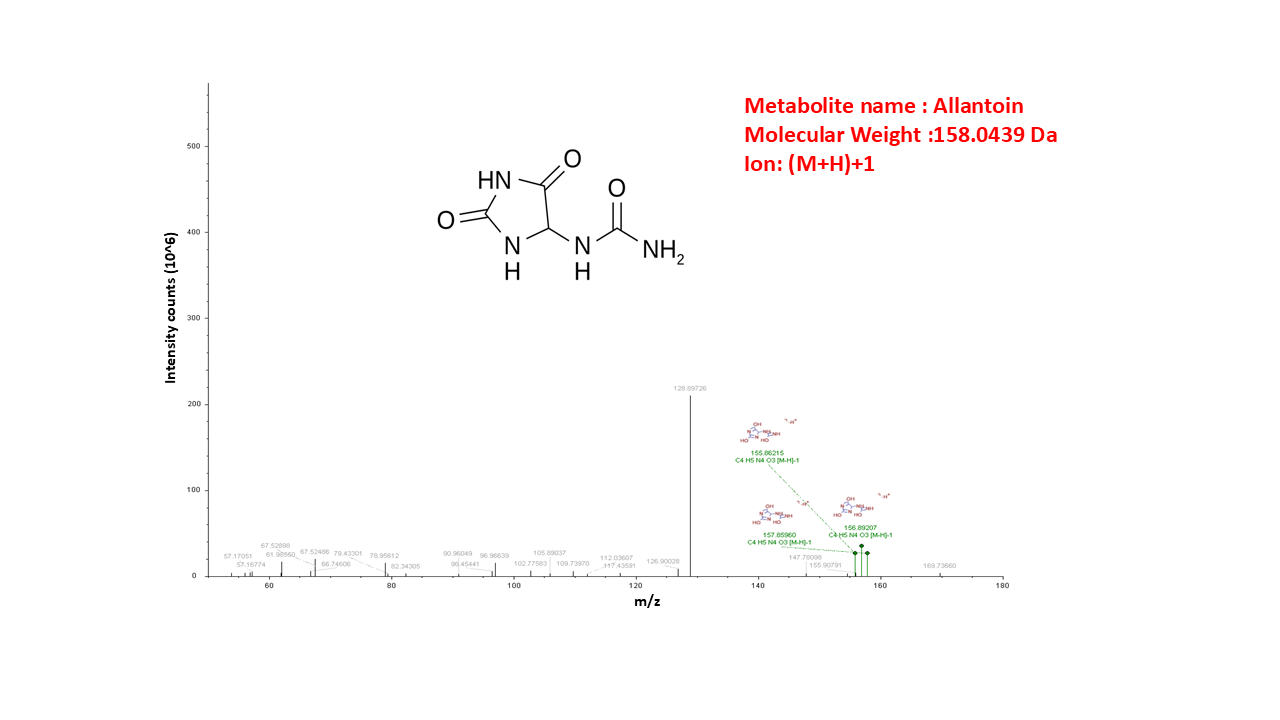

**16.**

**15.**

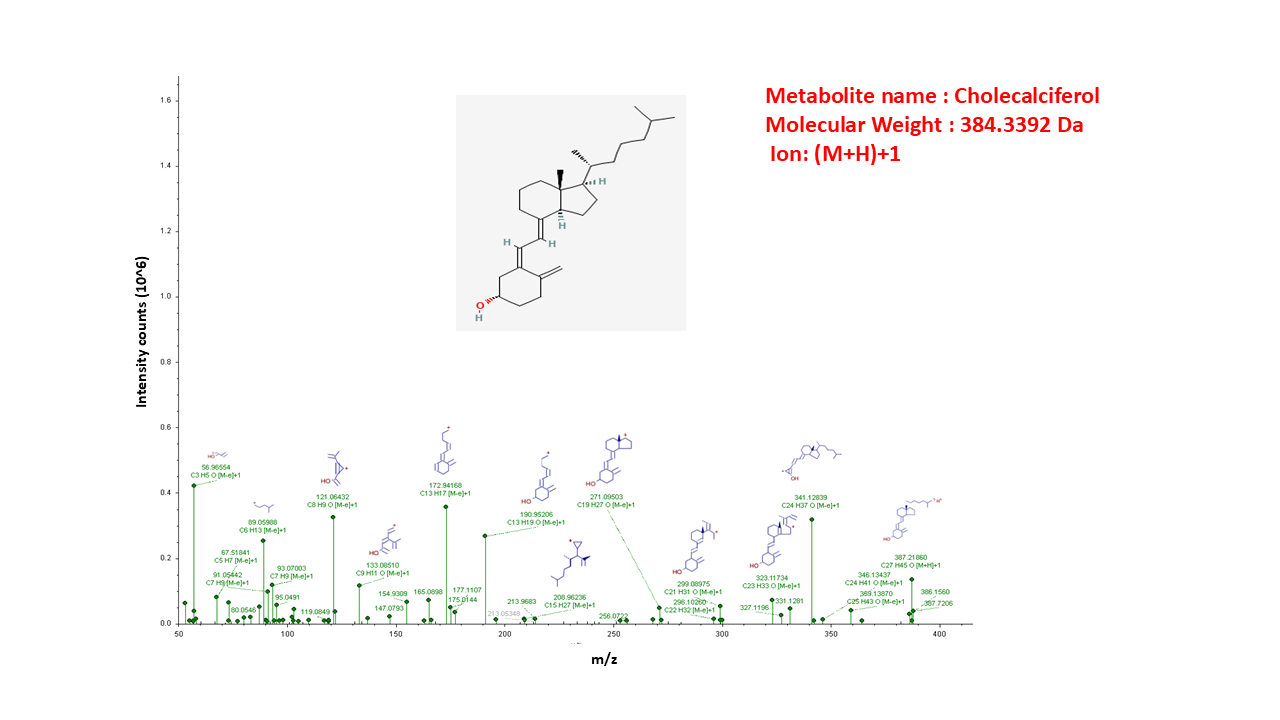

**17.**

16.

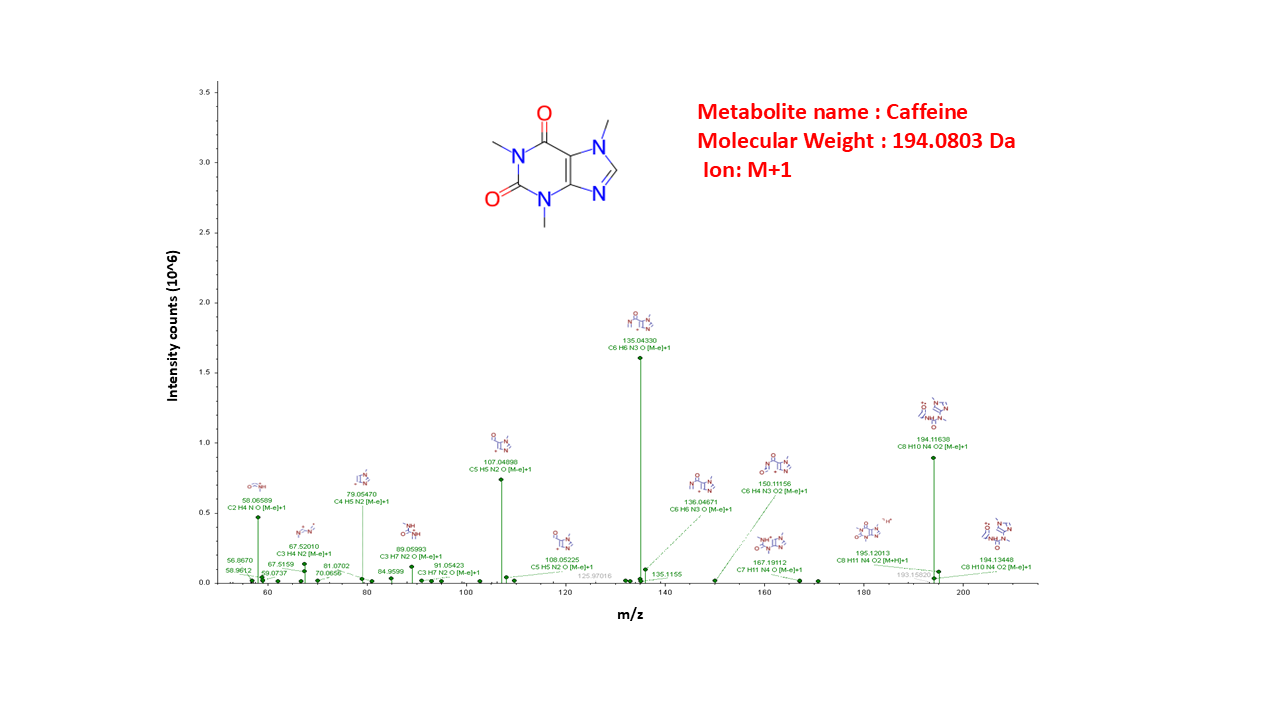

**18.**

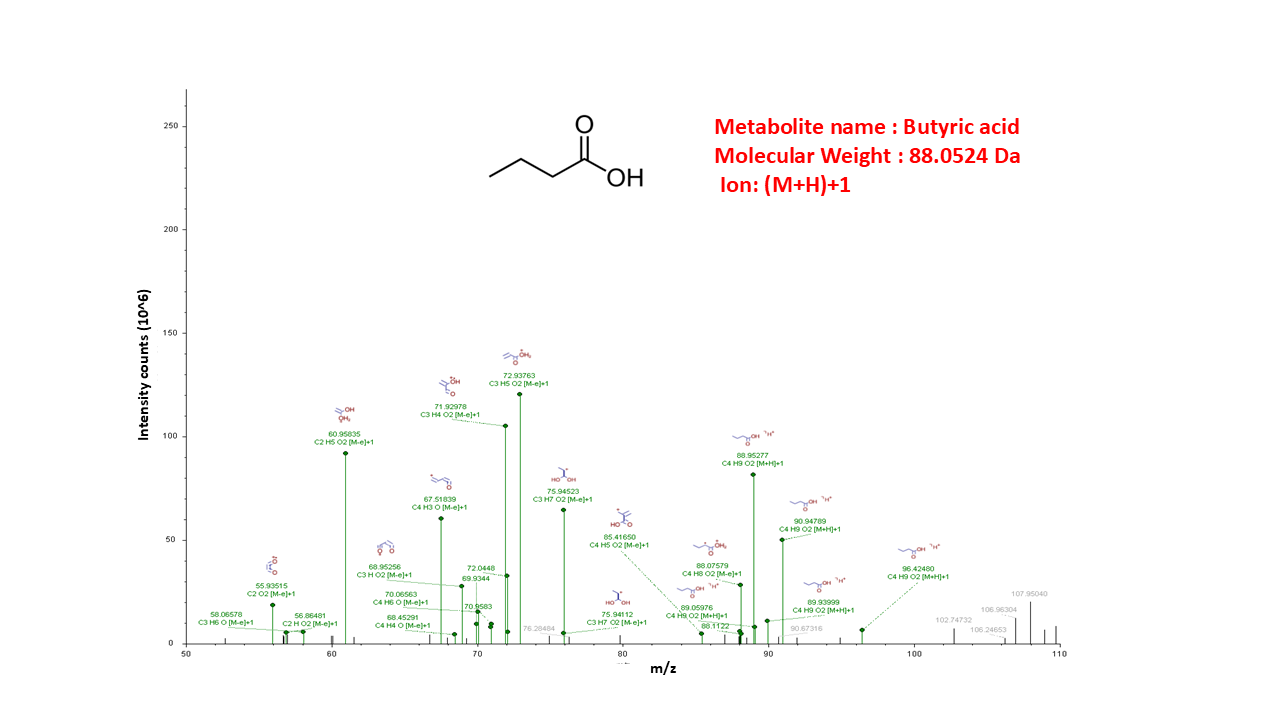

**19.**

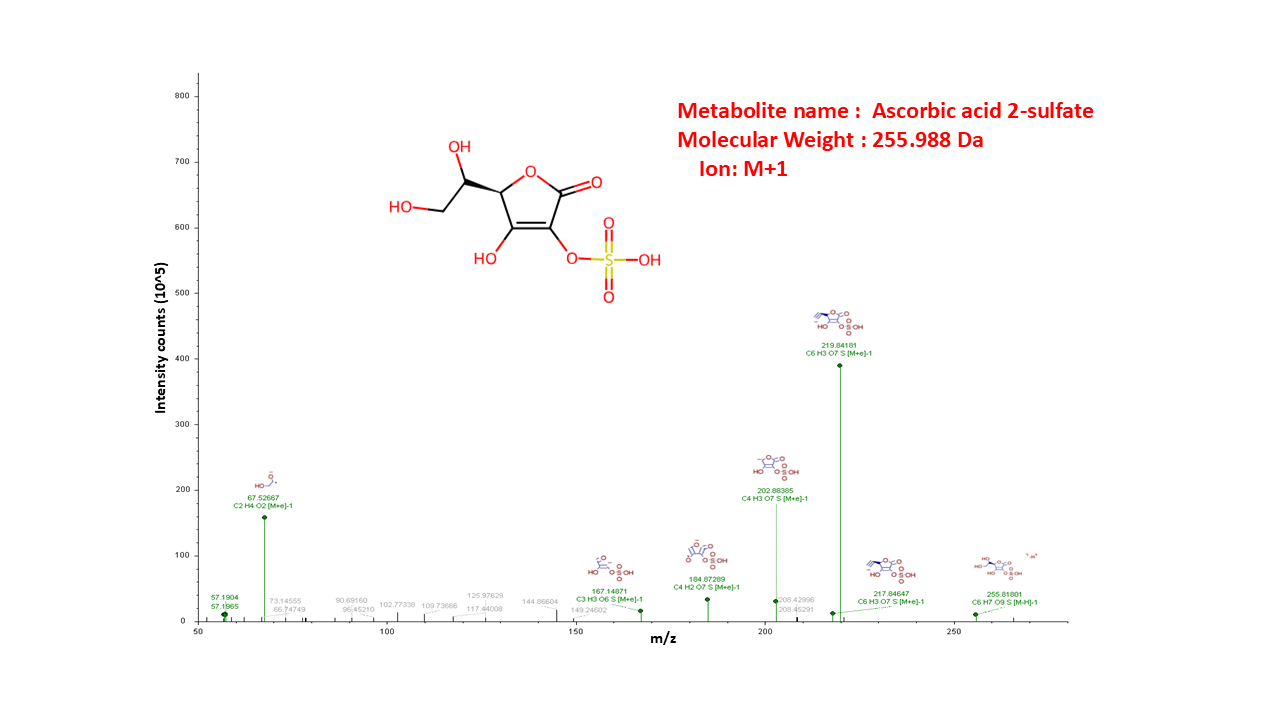

**20.**

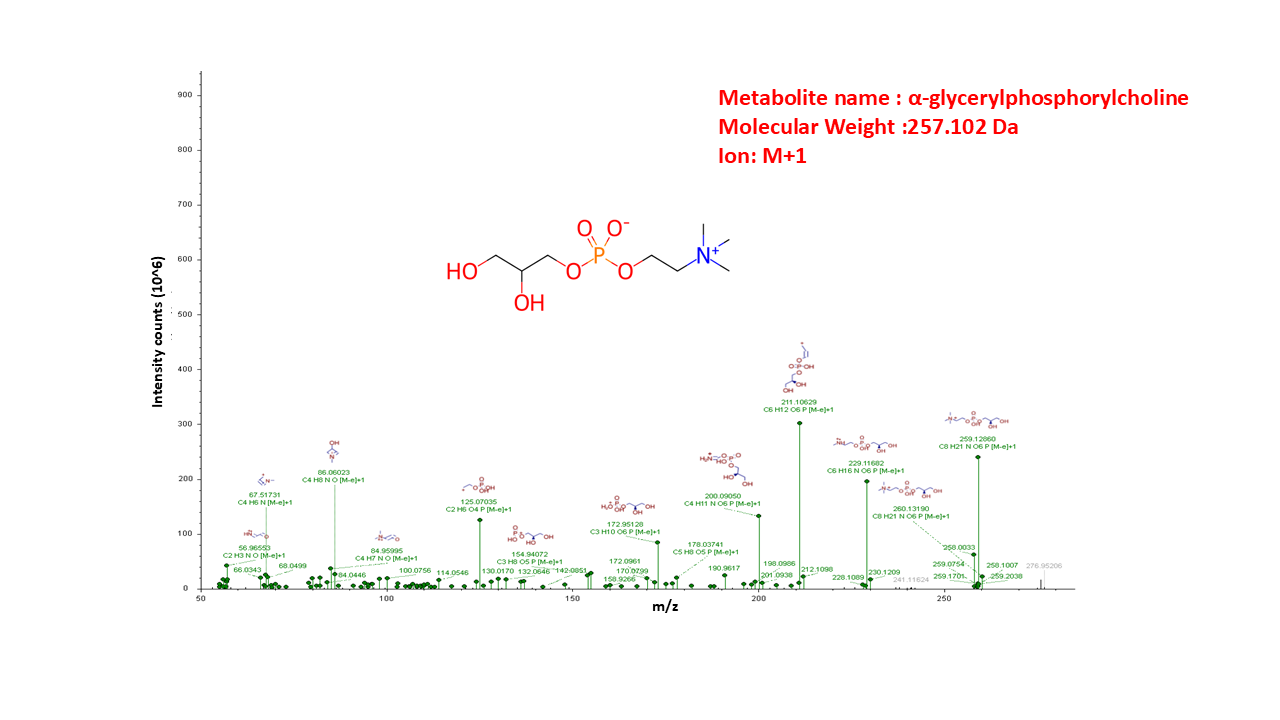

**21.**

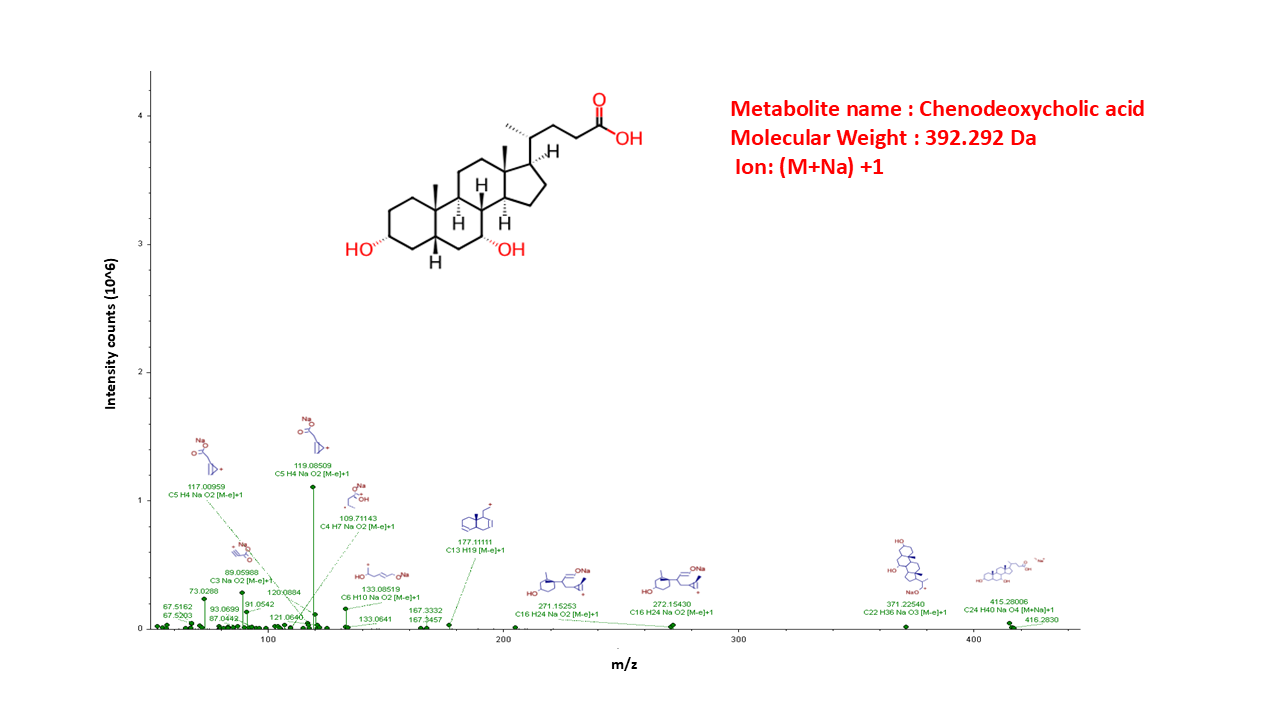

**22.**

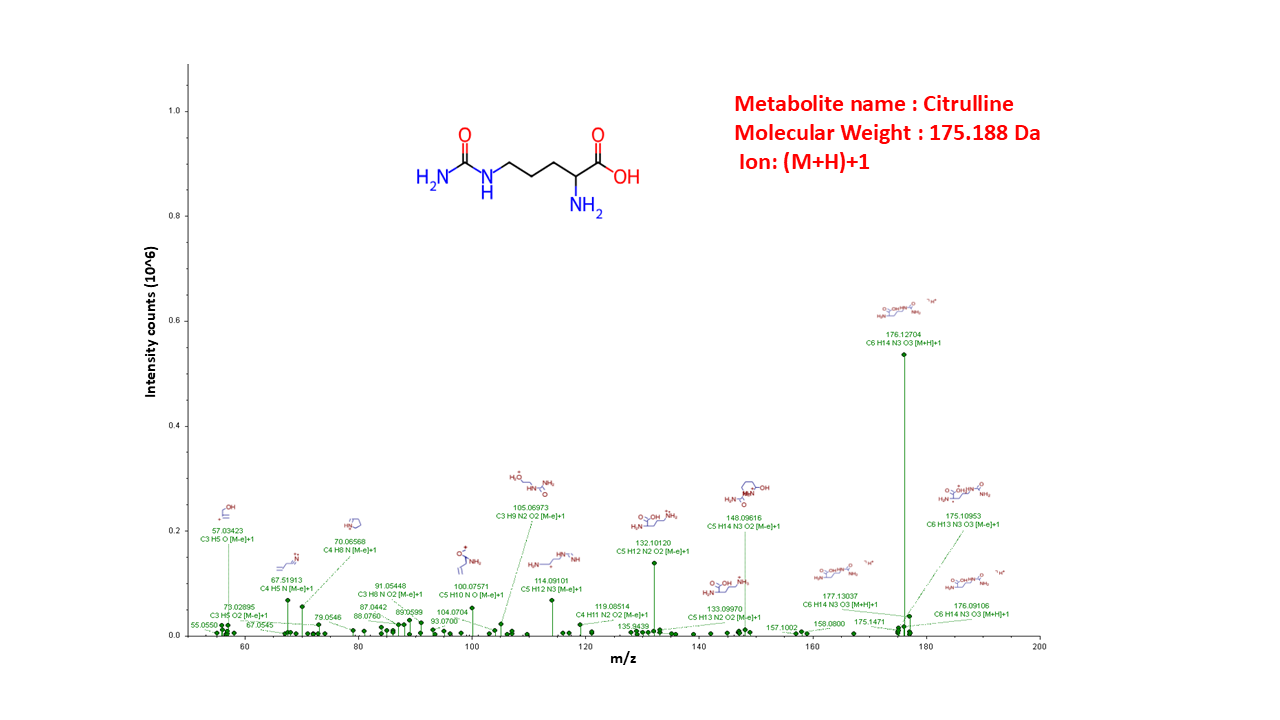

**23.**

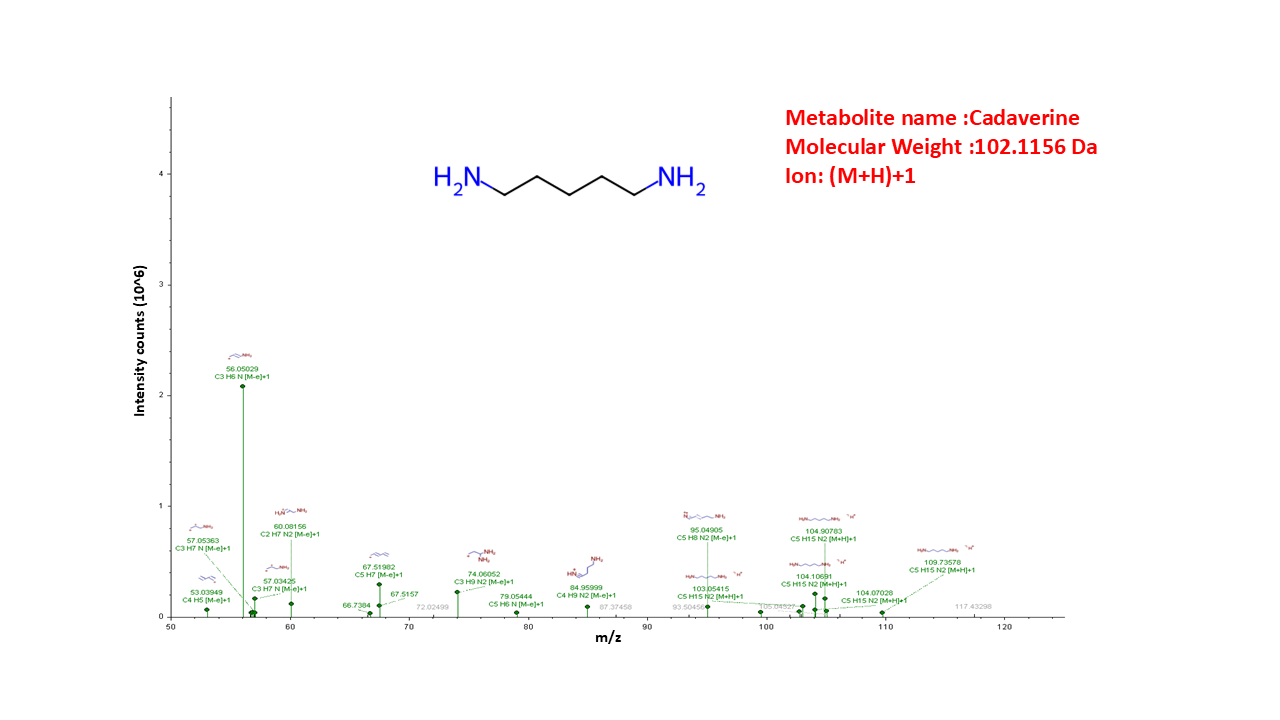

**24.**

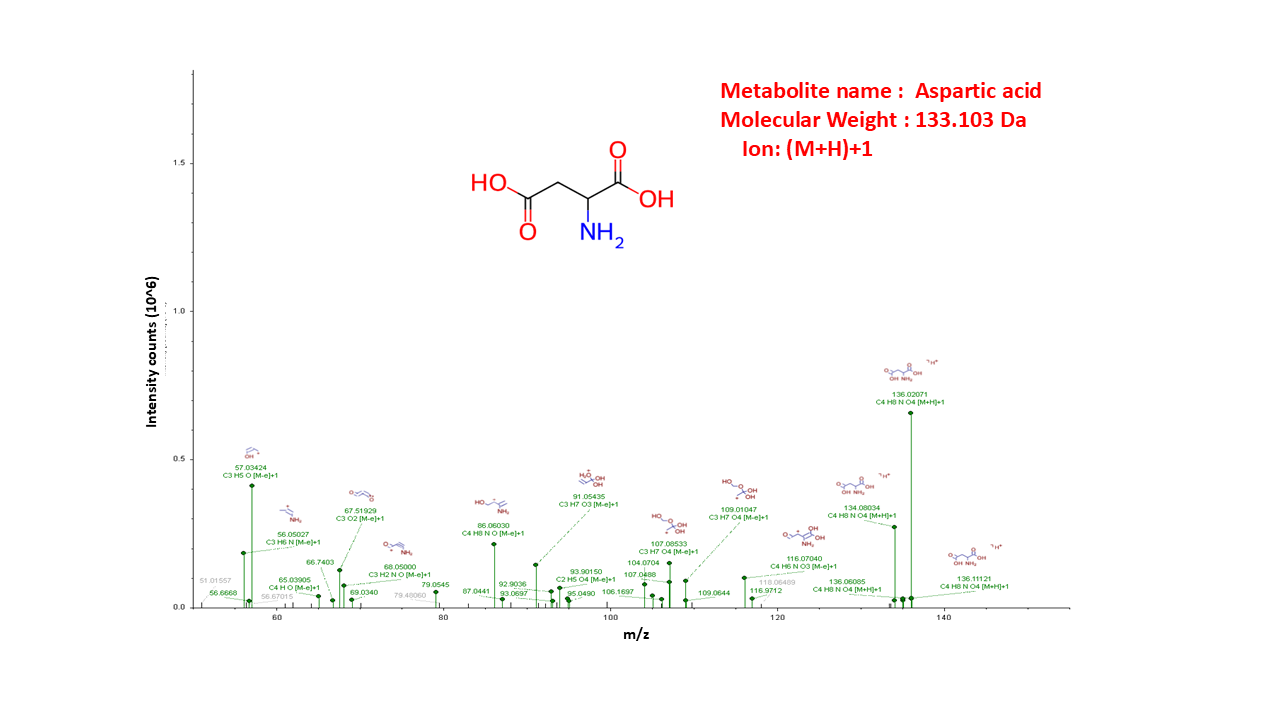

**25.**

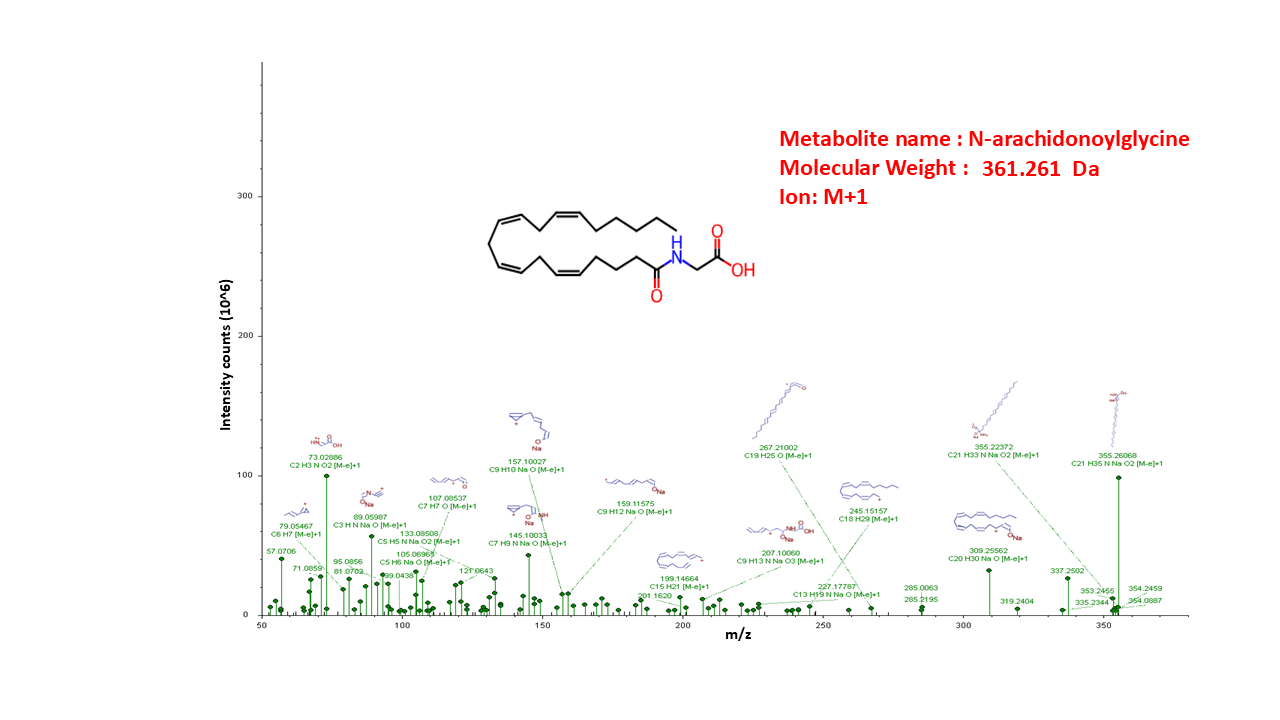

**26.**

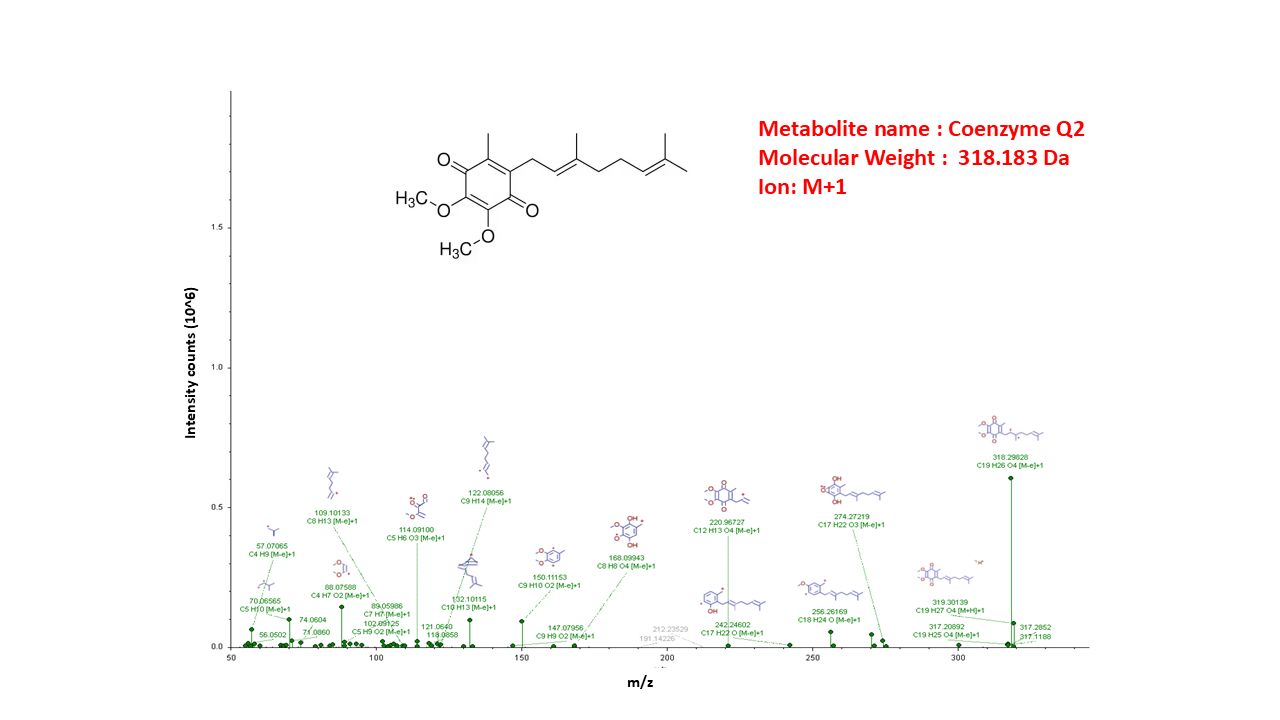

**27.**

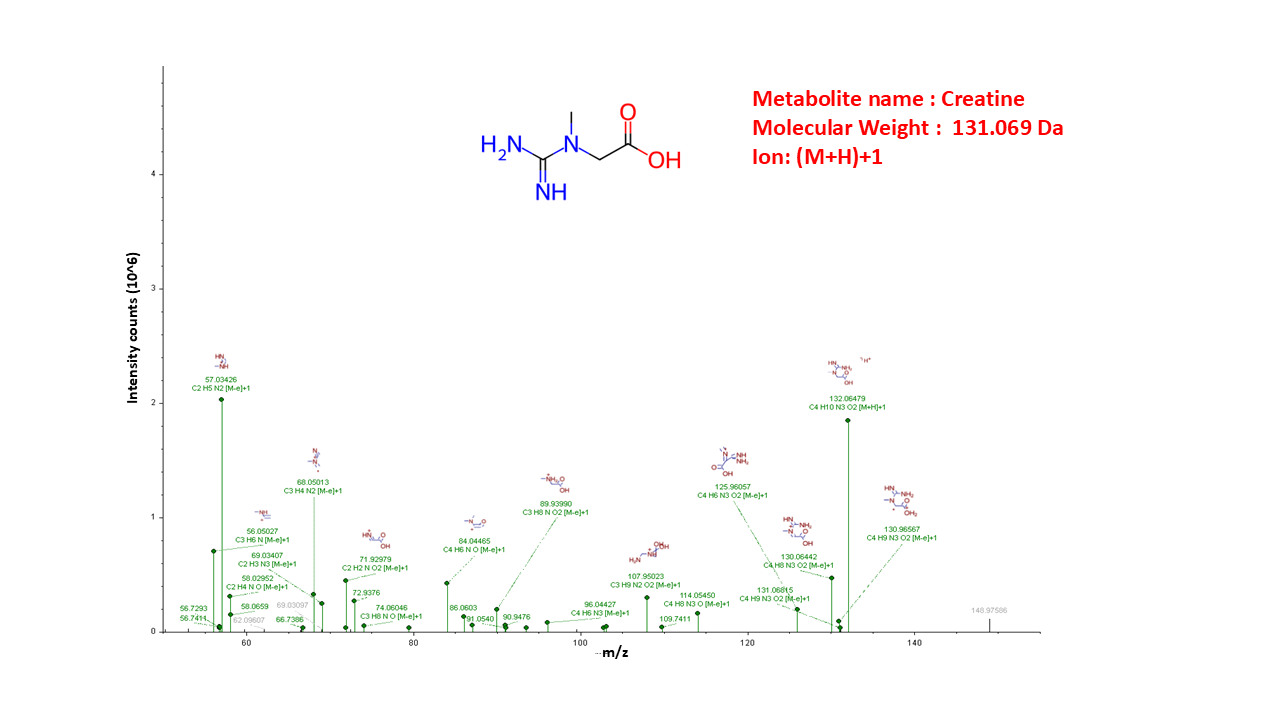

**28.**

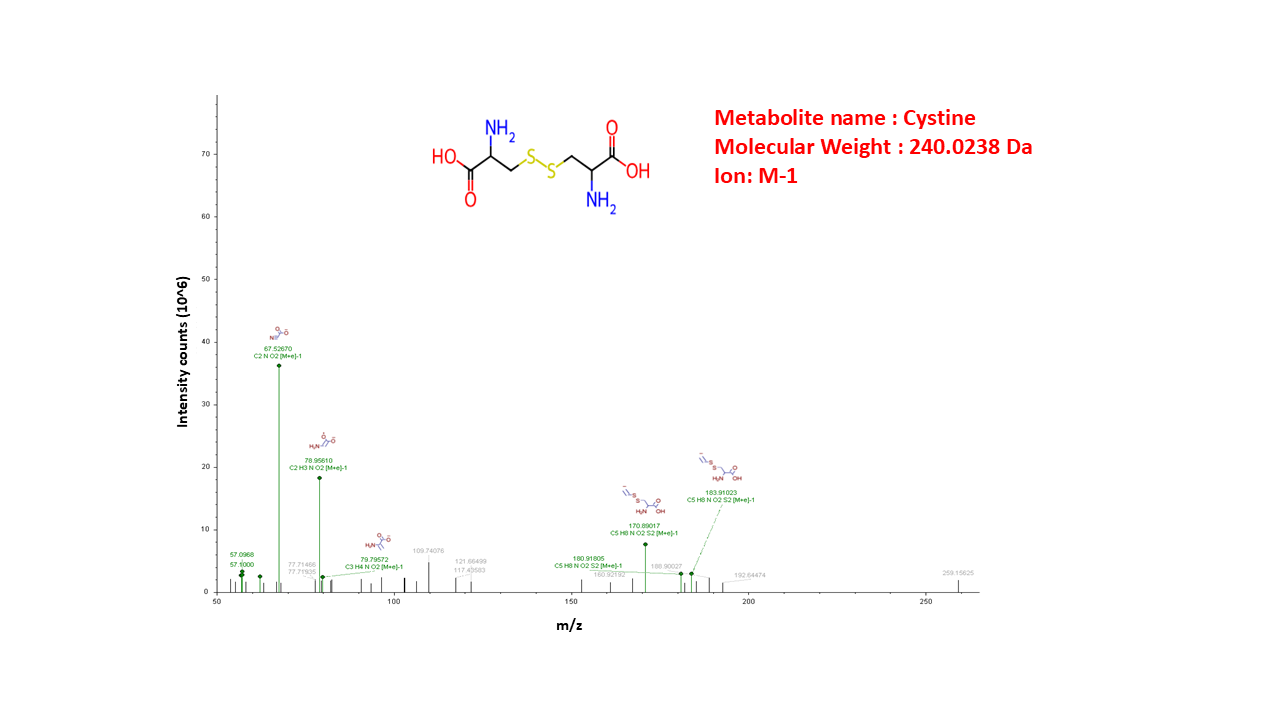

**29.**

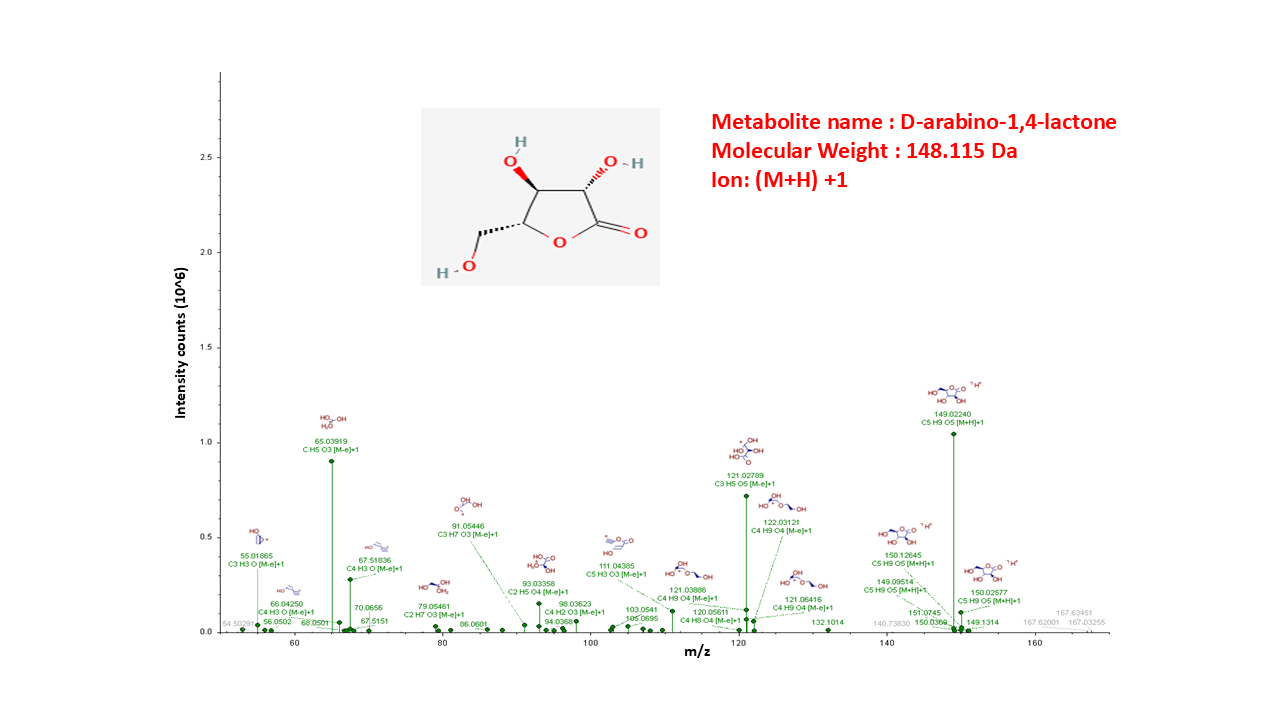

**30.**

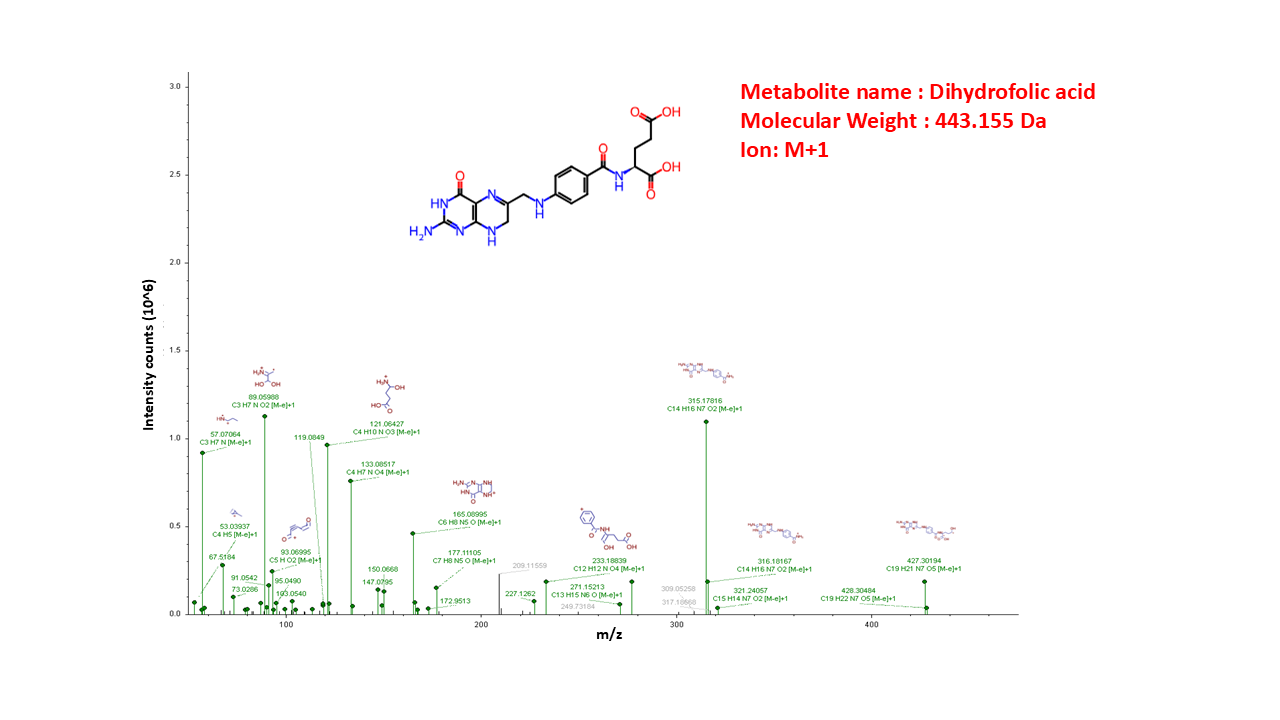

**31.**

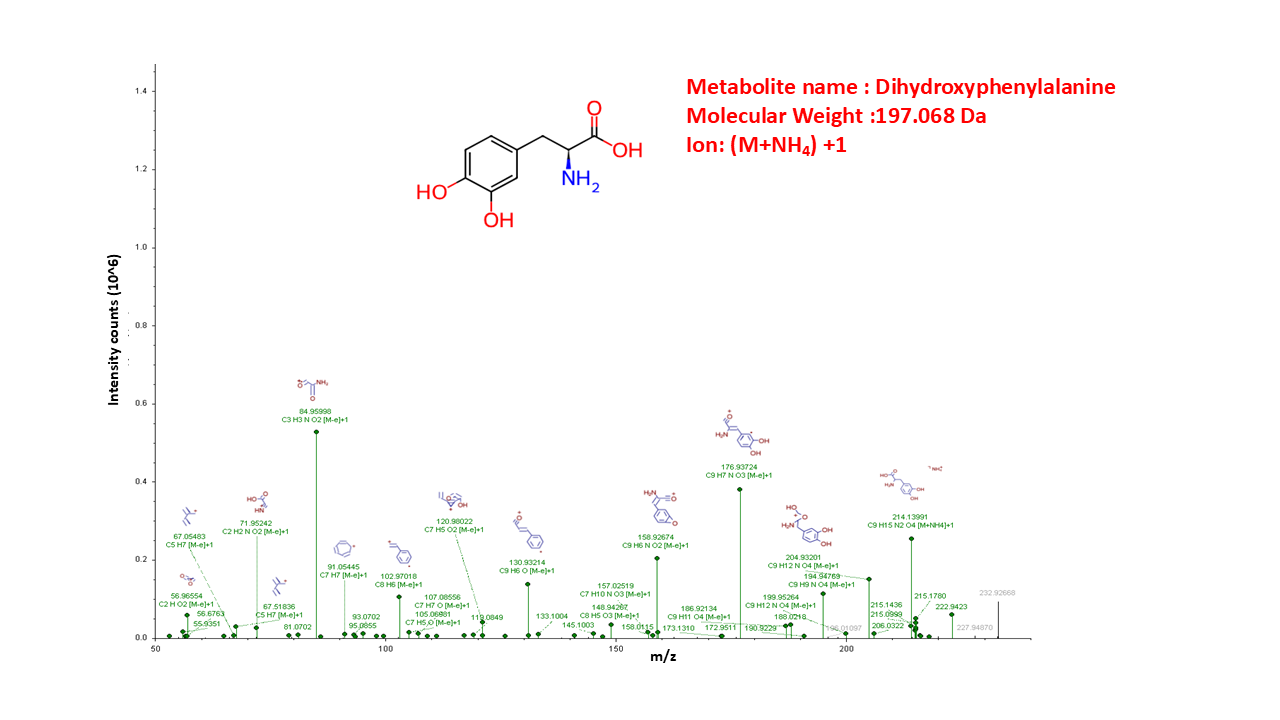

**32.**

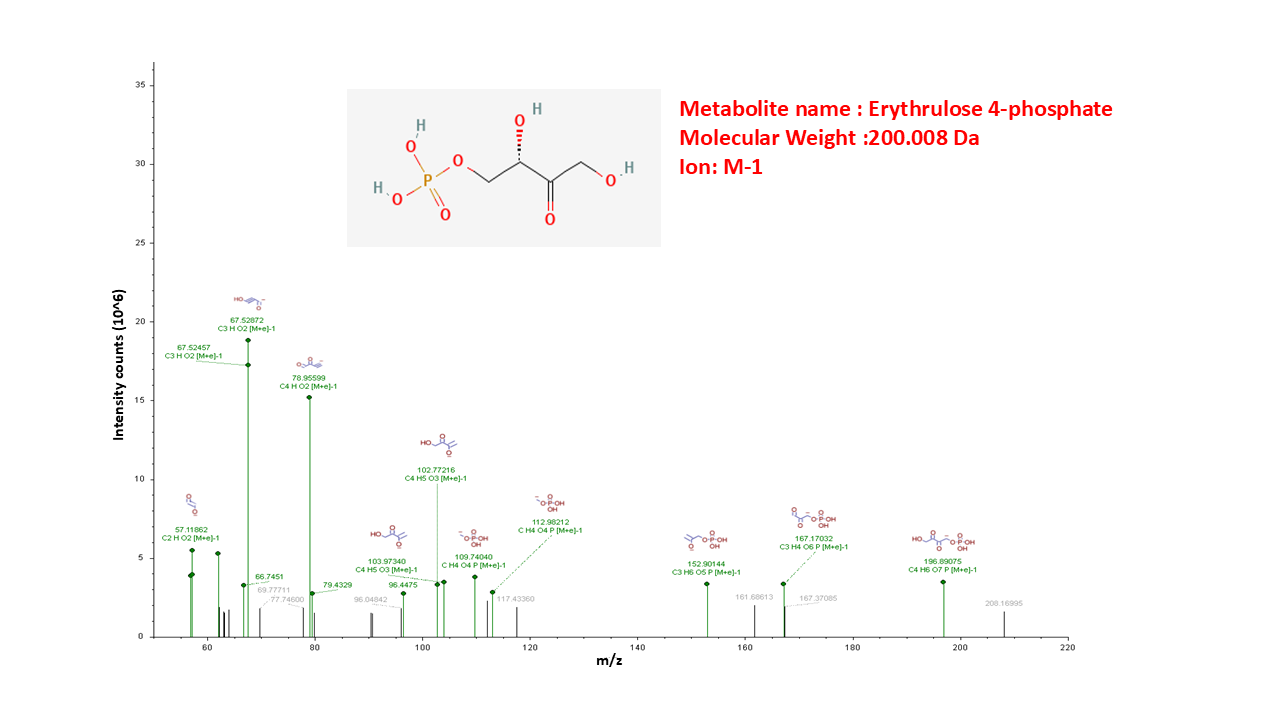

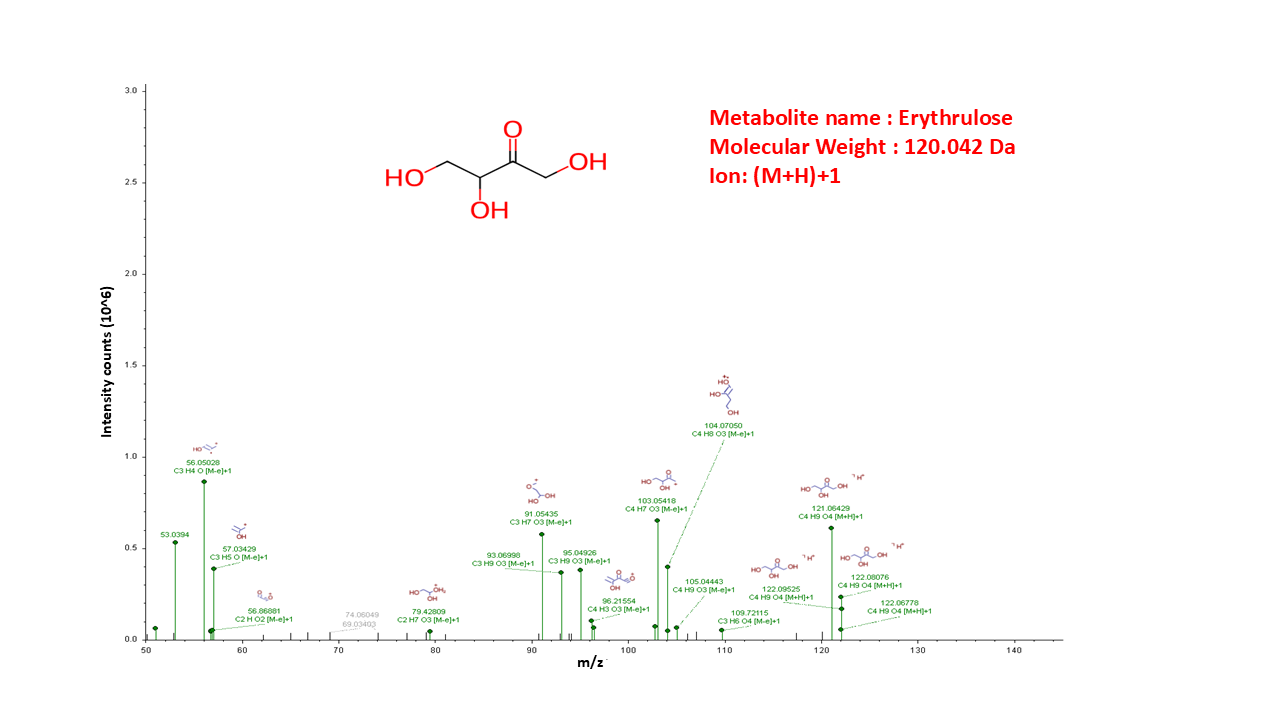

**34.**

**33.**

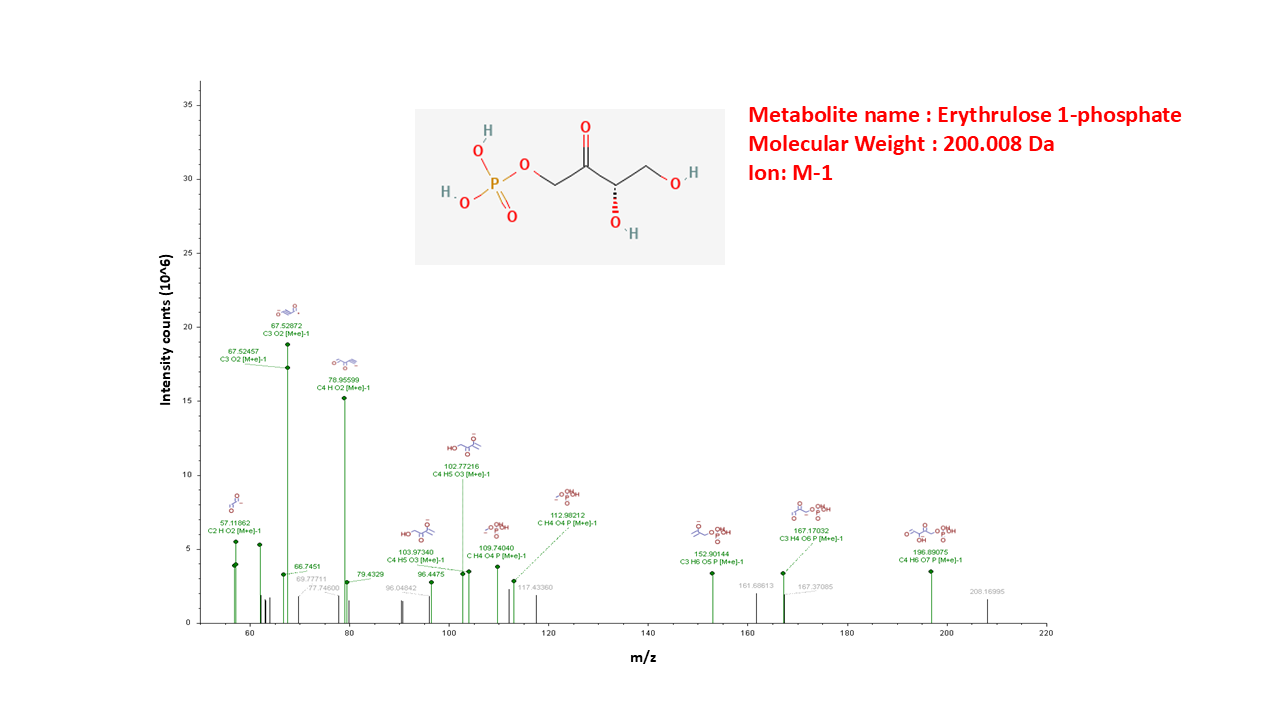

**35.**

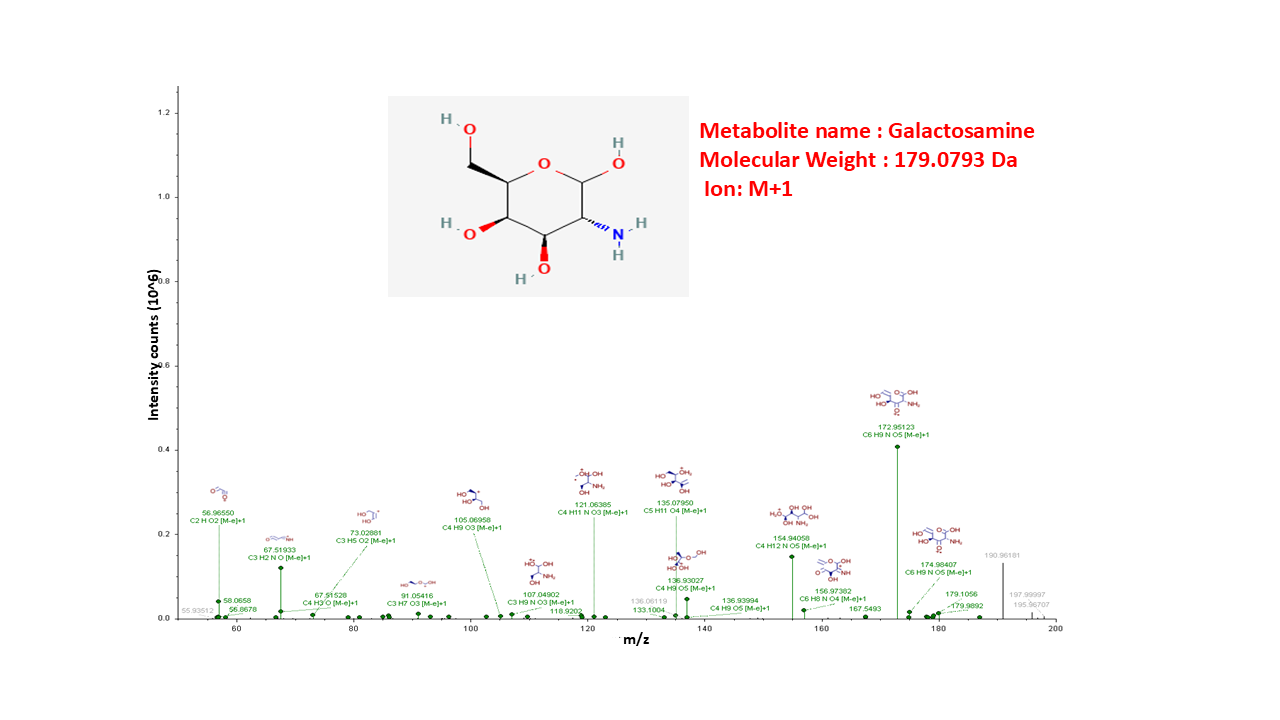

**36.**

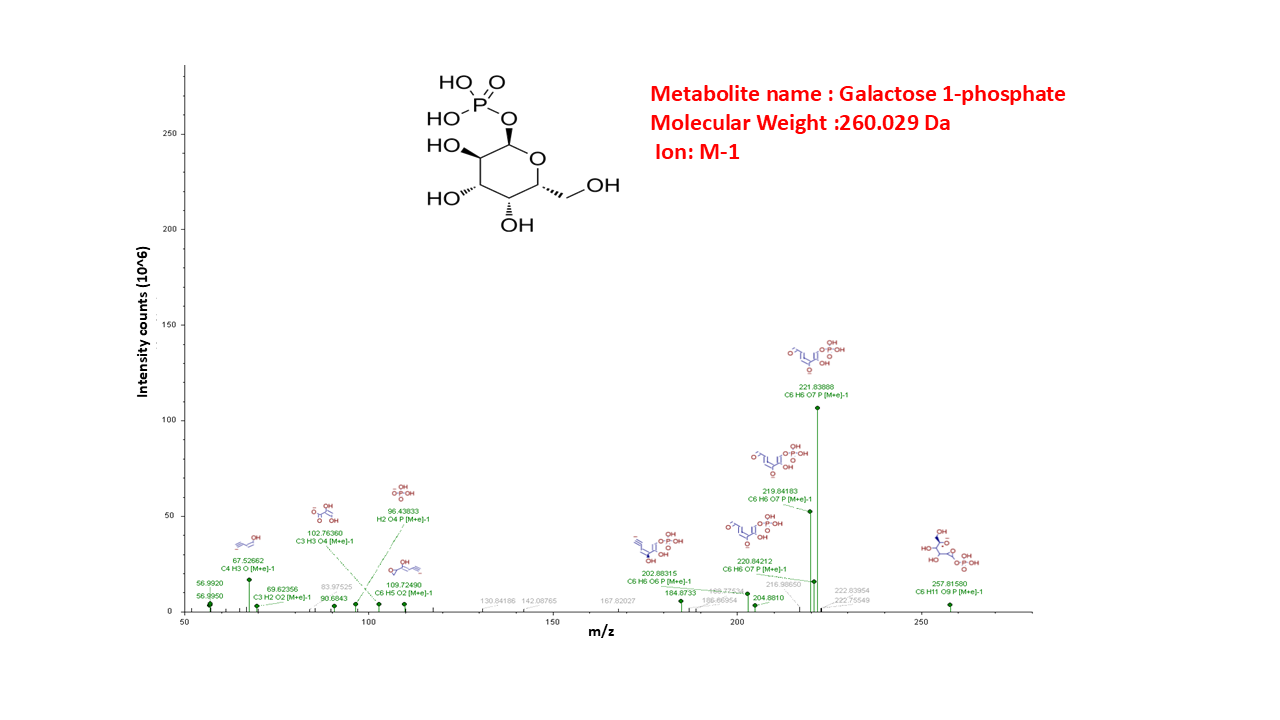

**38.**

**37.**

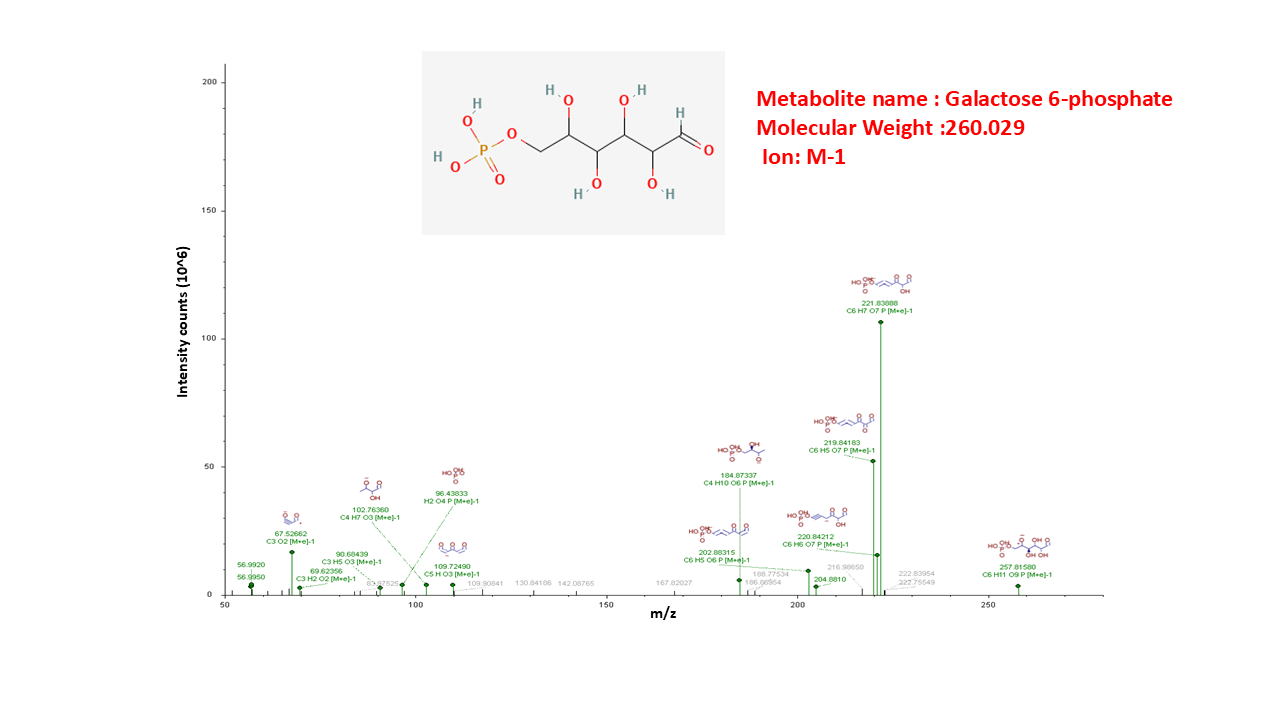

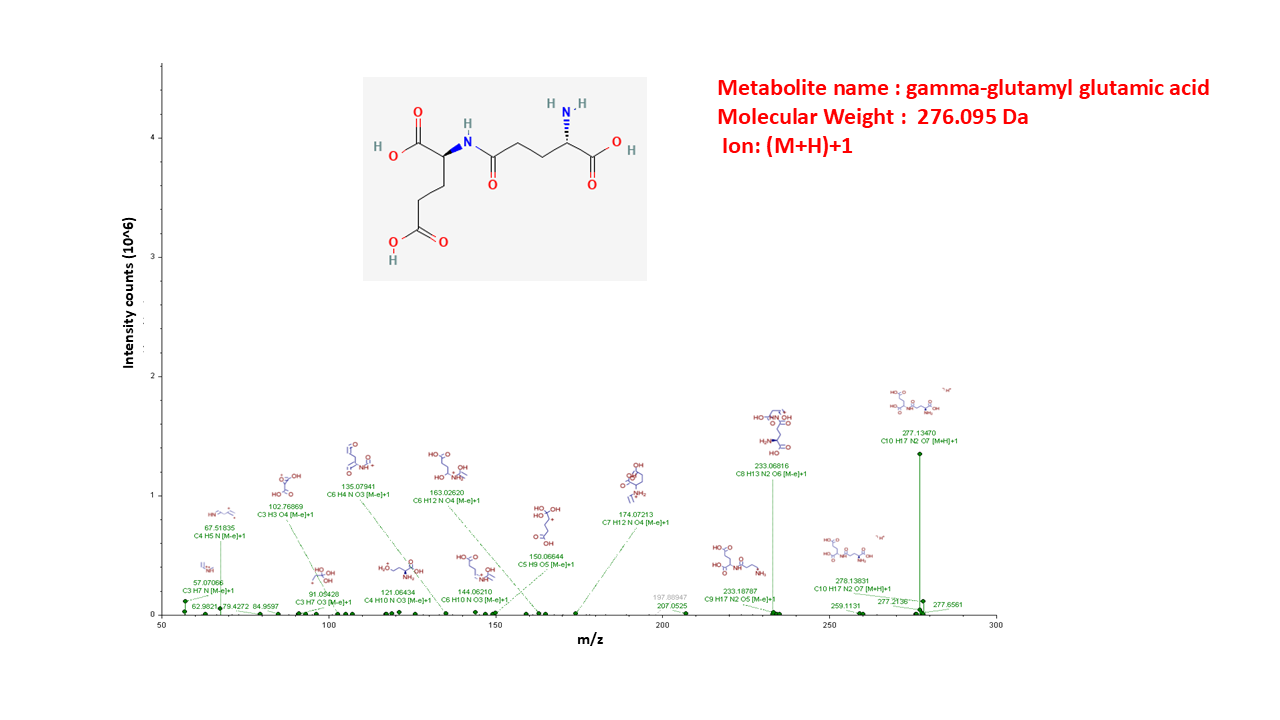

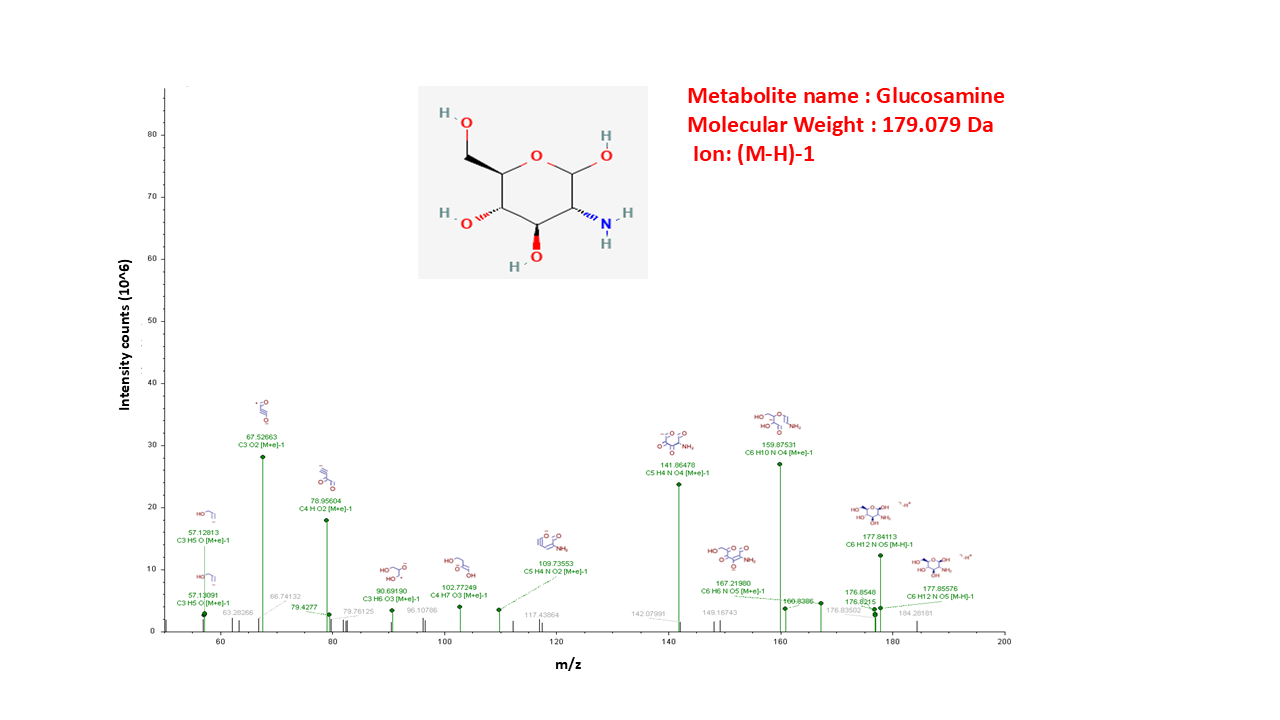

**40.**

**39.**

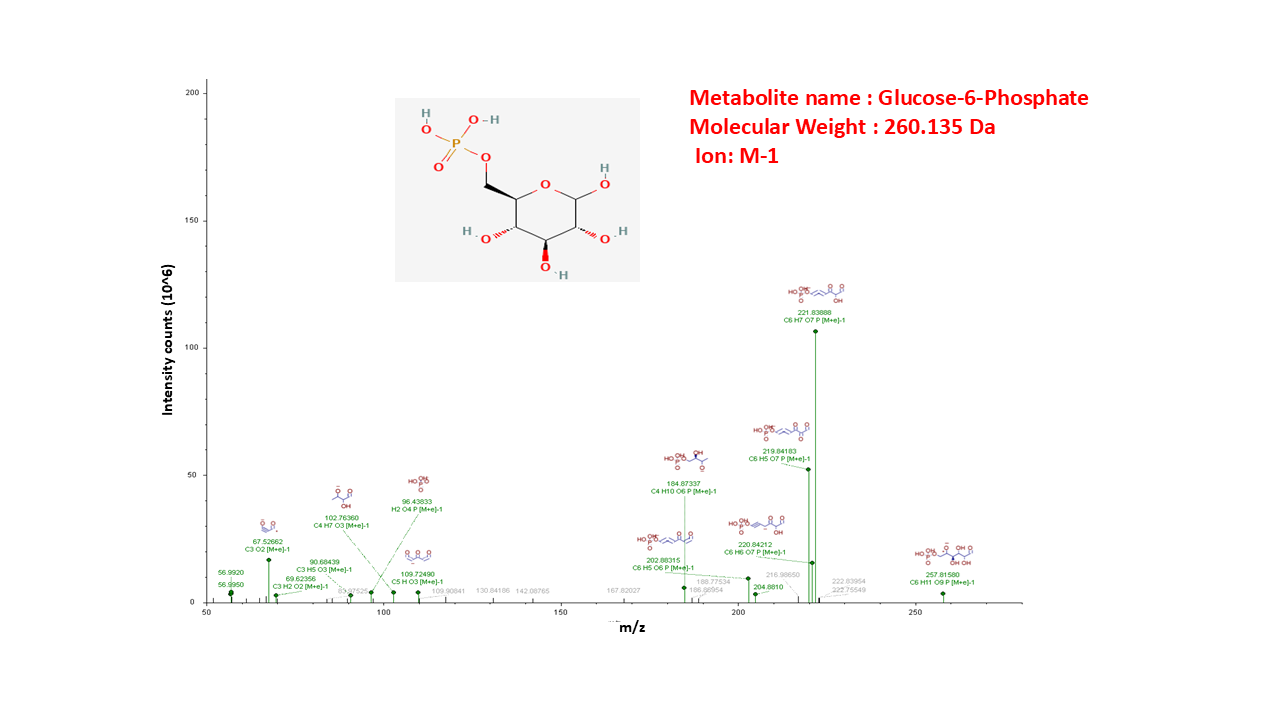

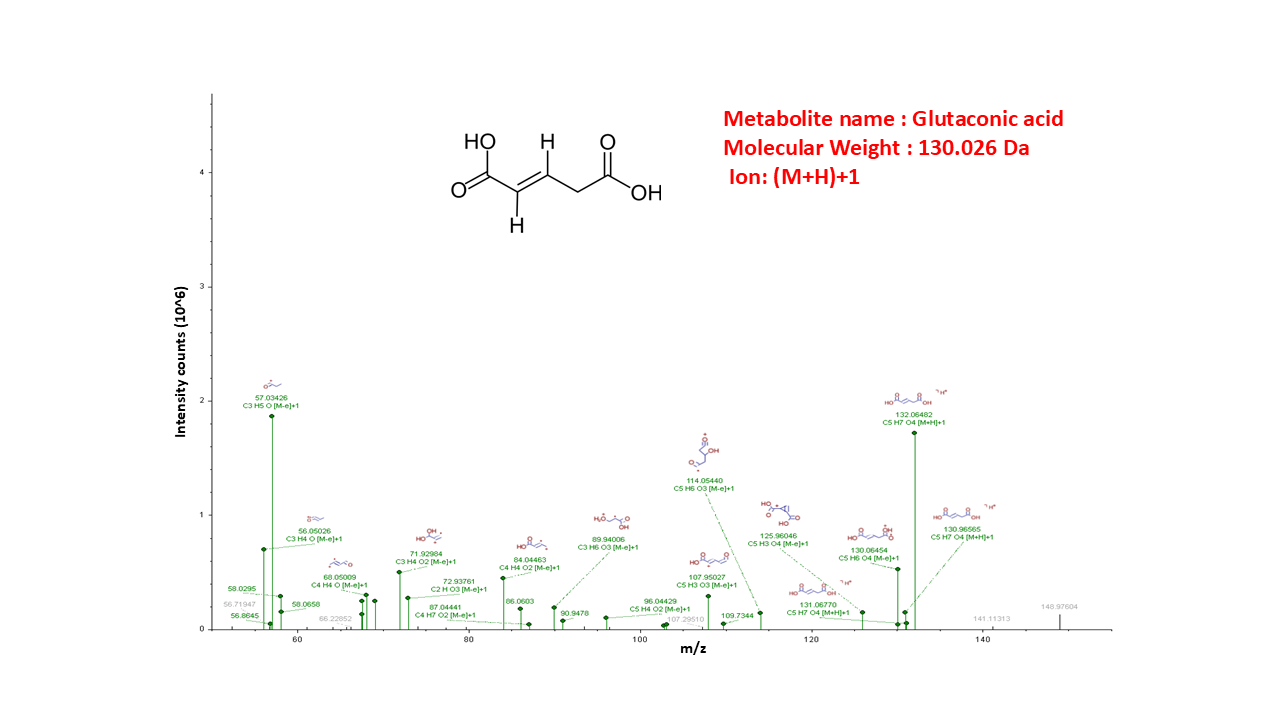

**41.**

**42.**

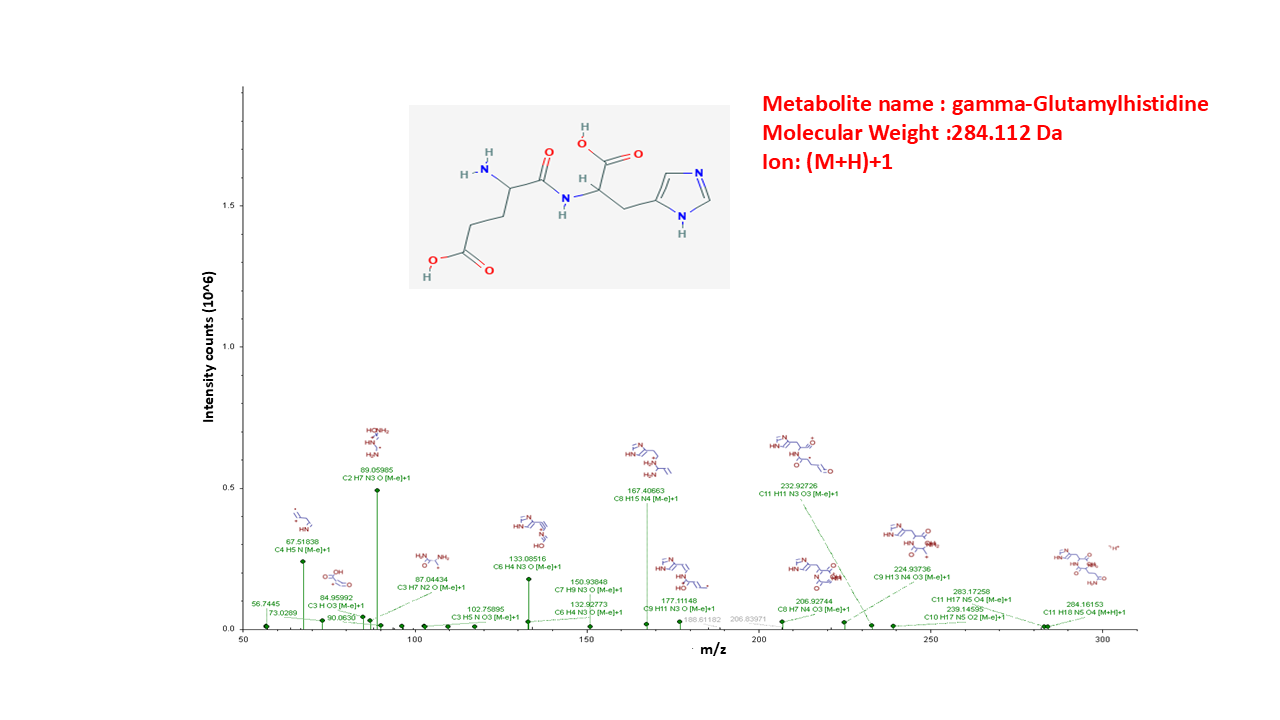

**43.**

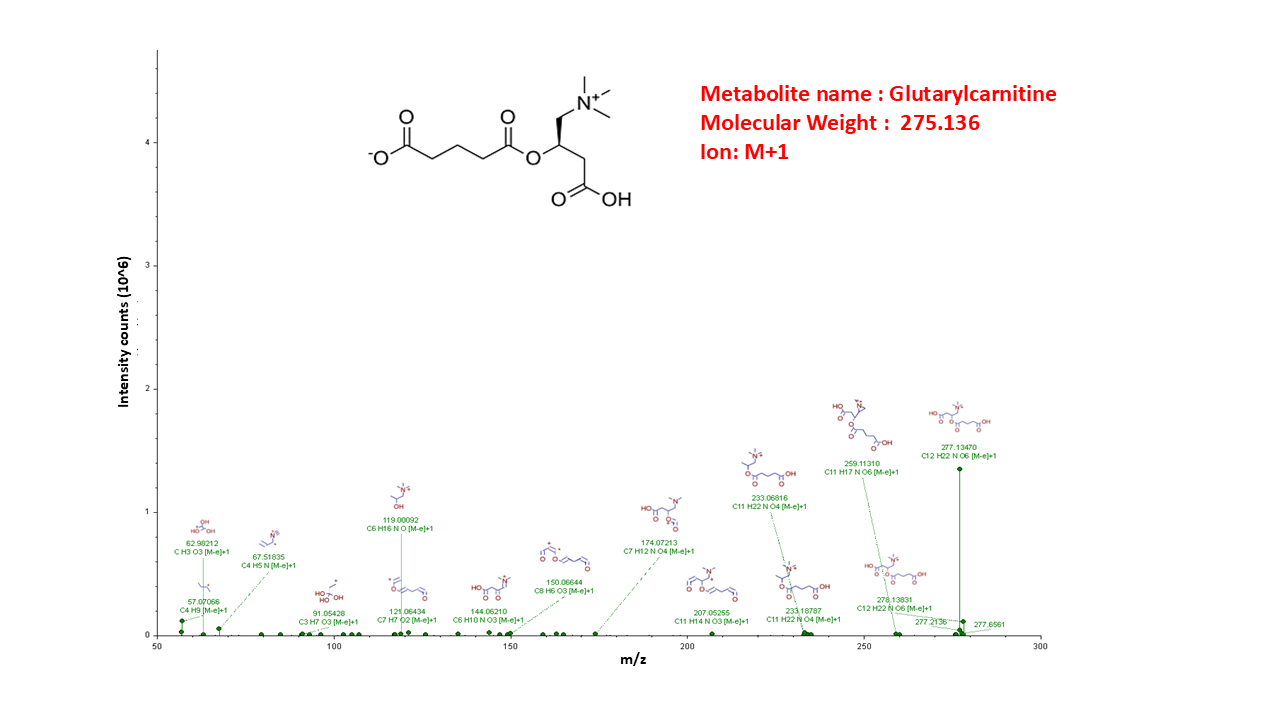

**44.**

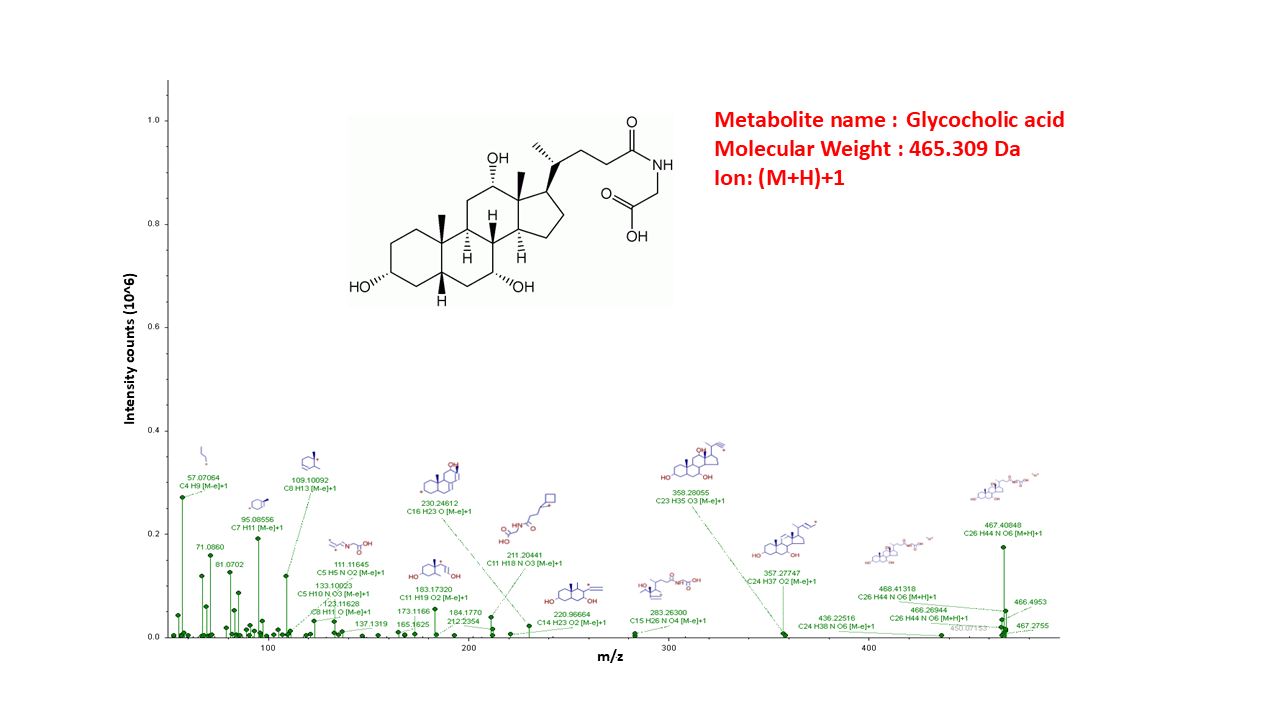

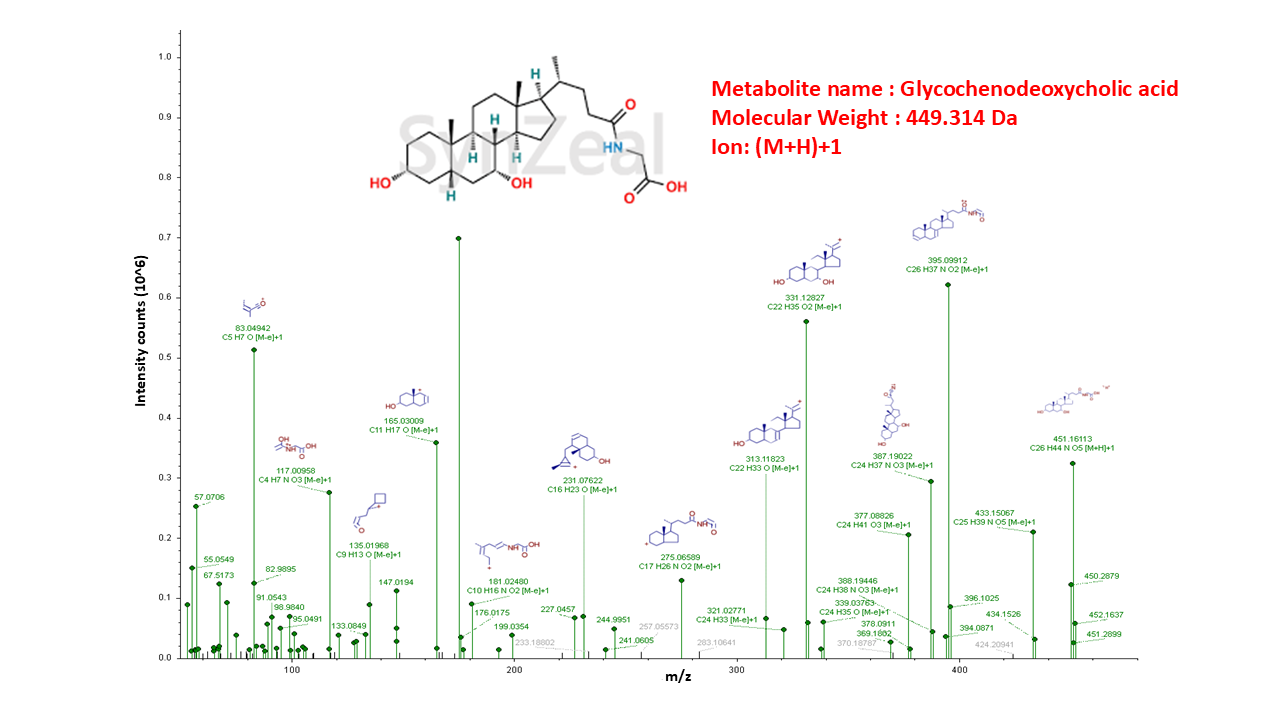

**46.**

**45.**

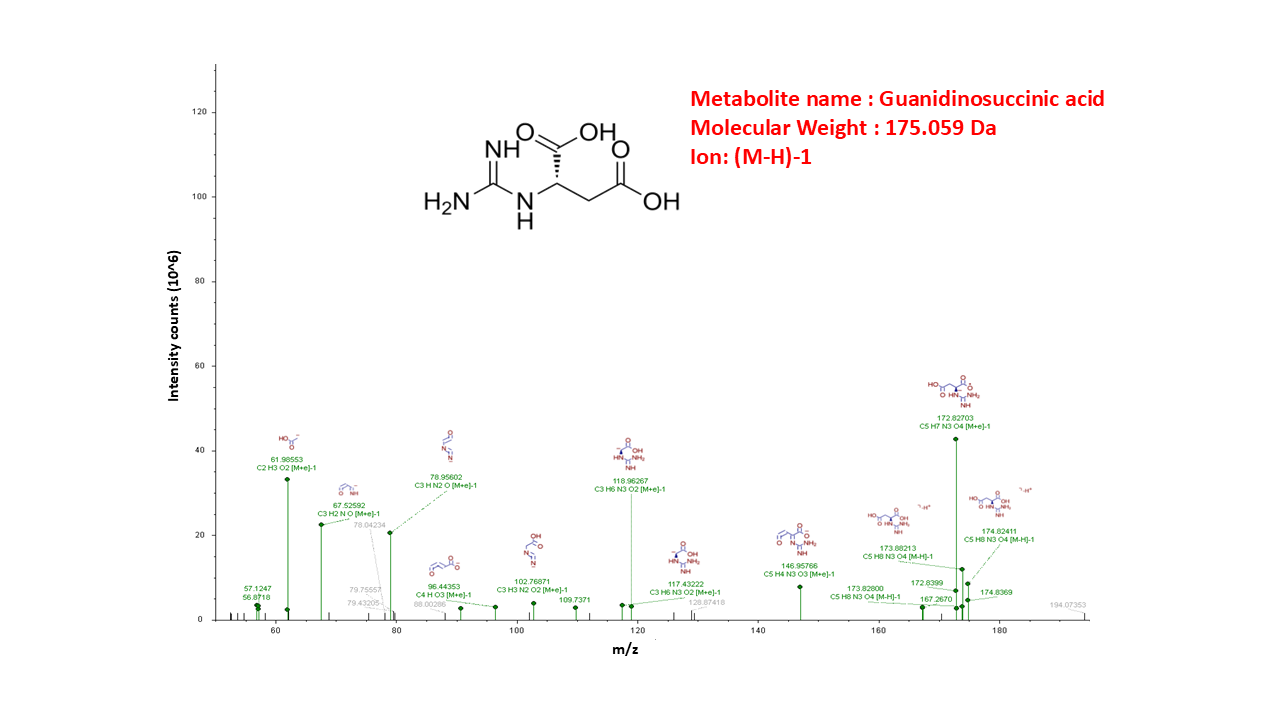

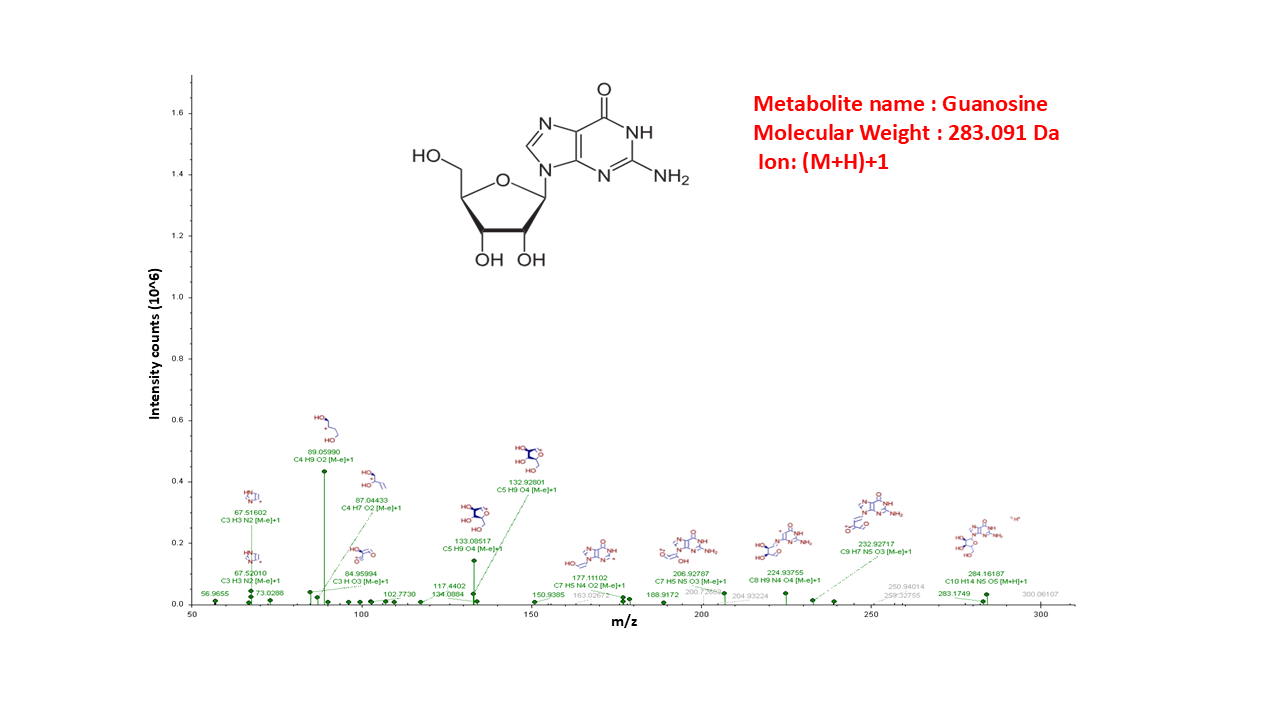

**48.**

**47**.

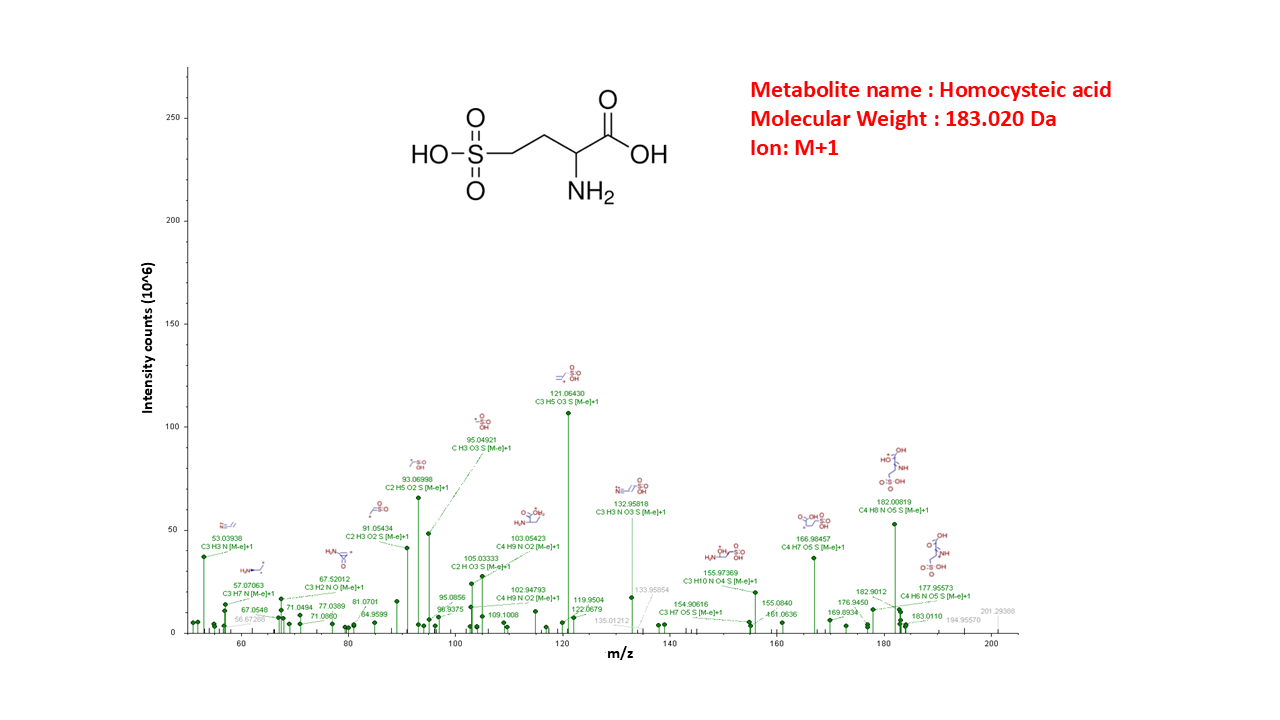

**49.**

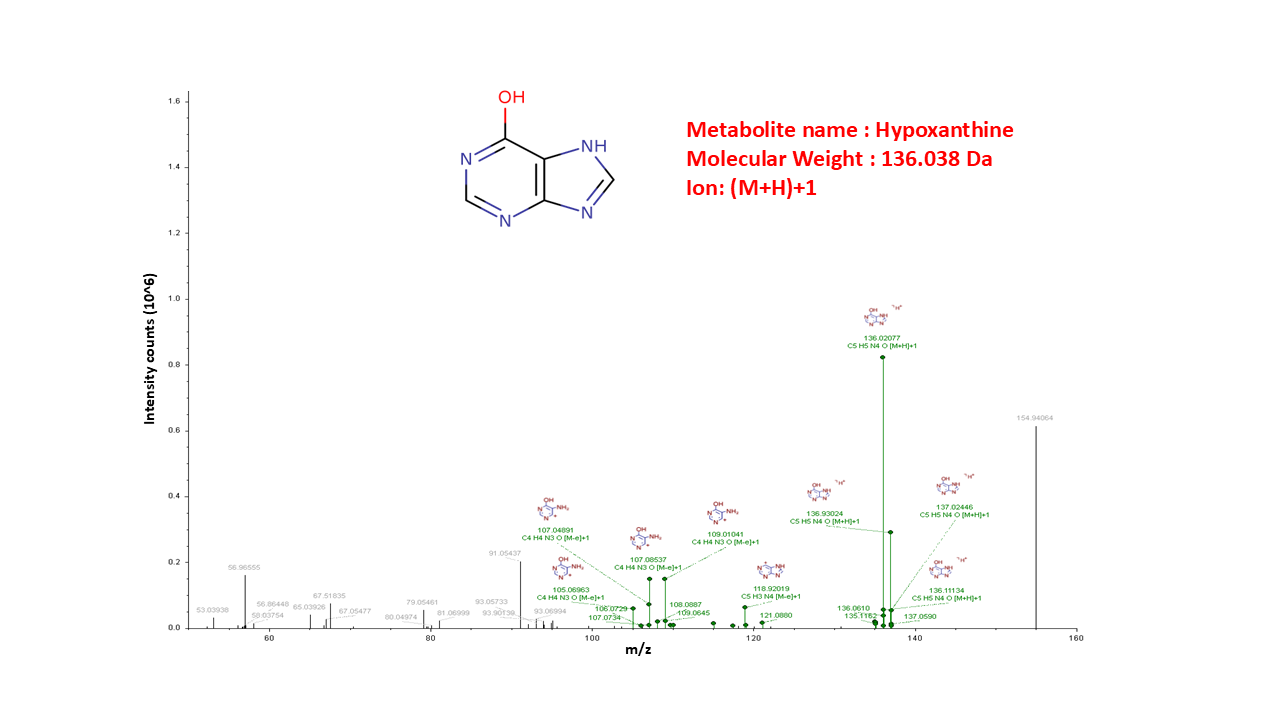

**50.**

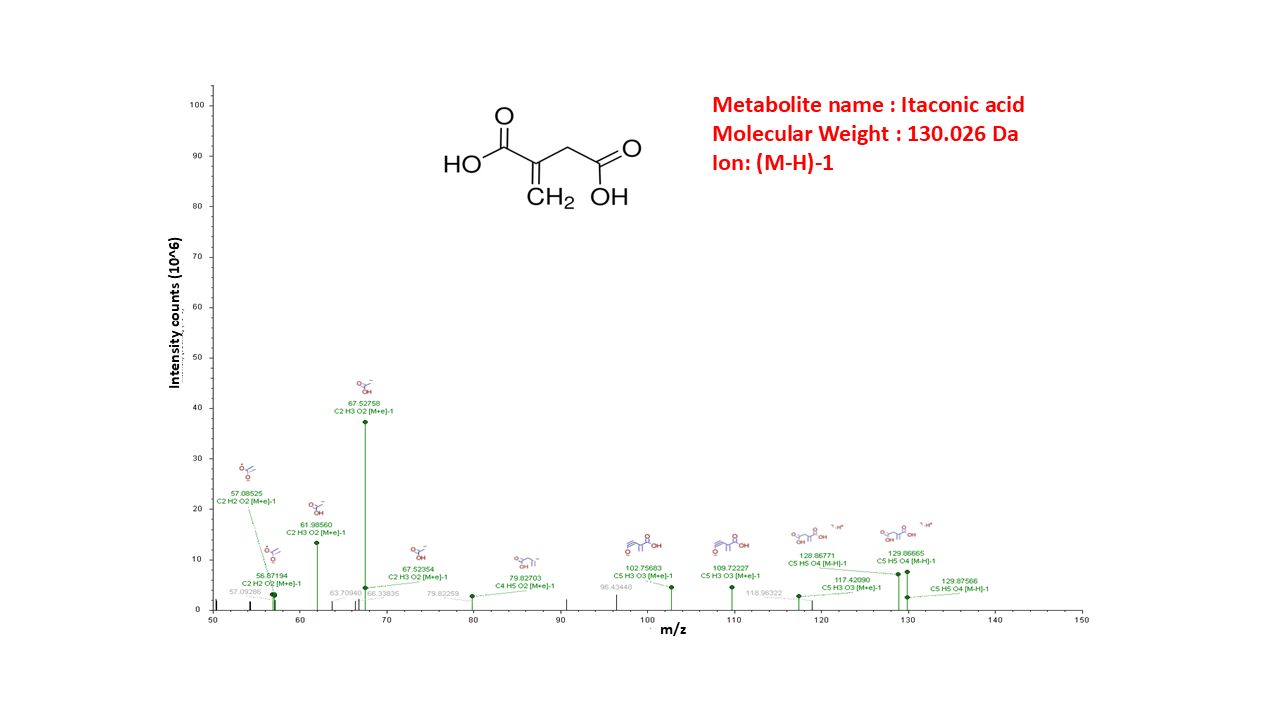

**51.**

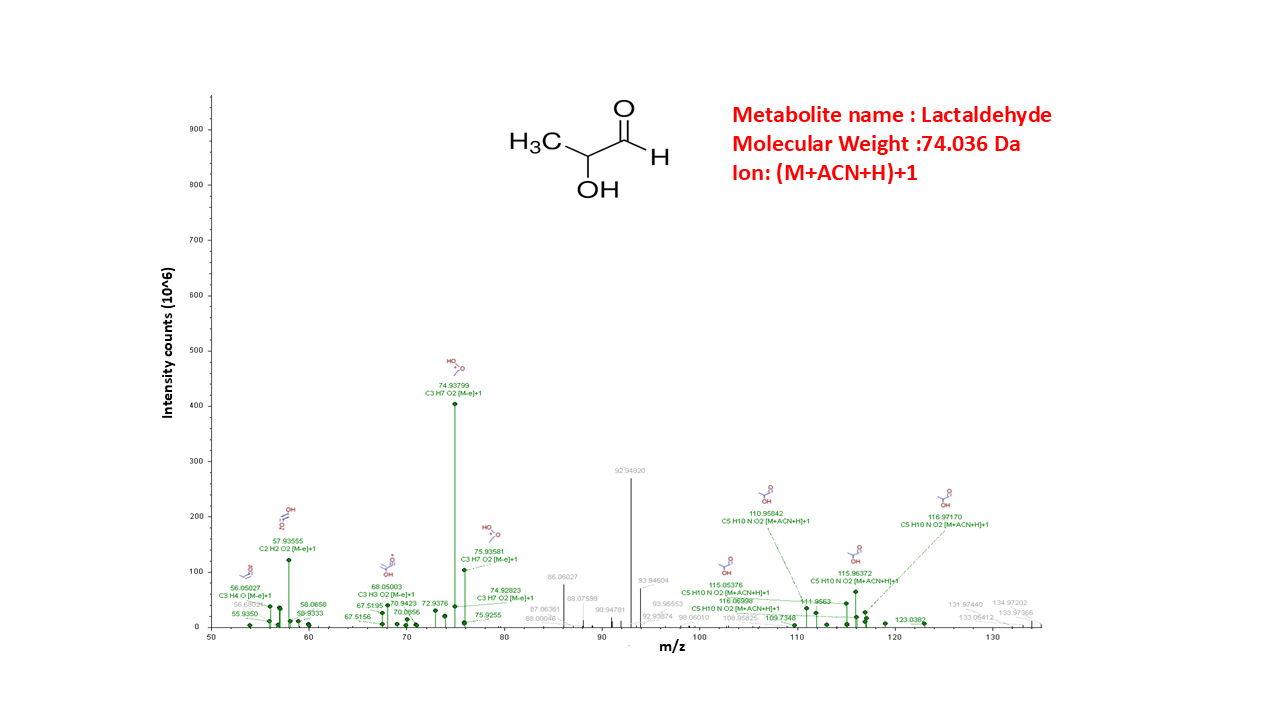

**52.**

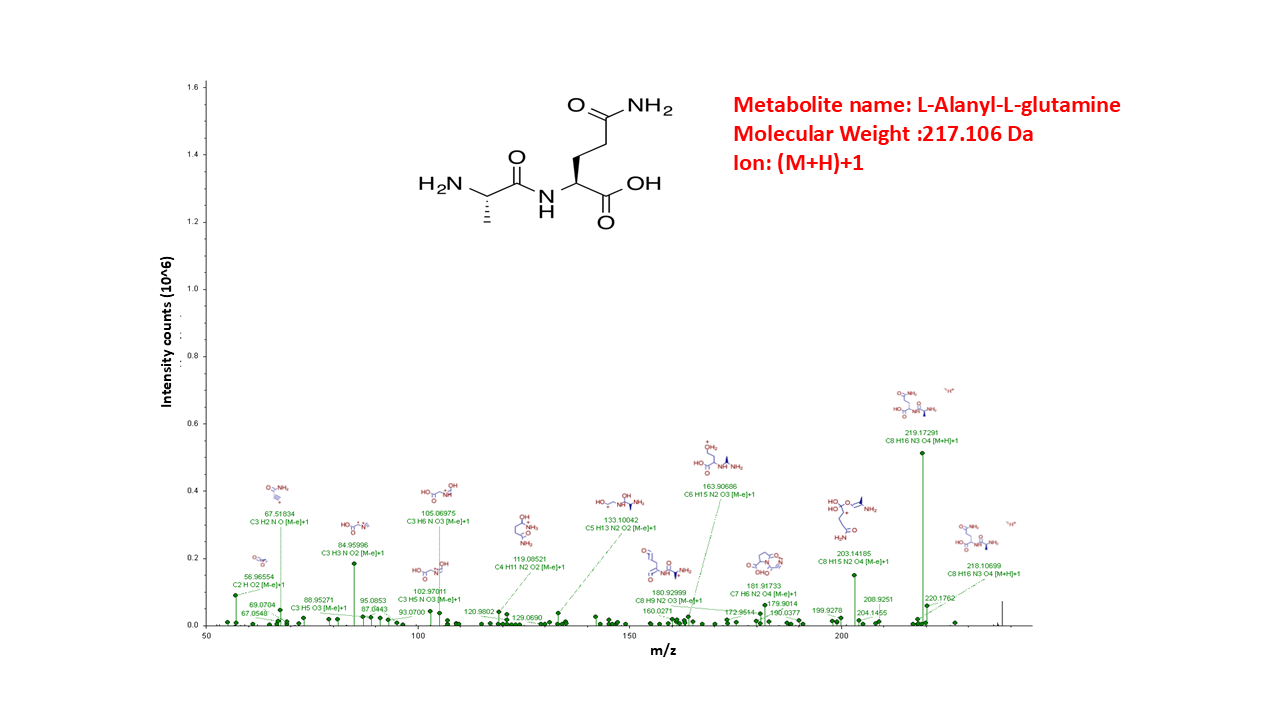

**53.**

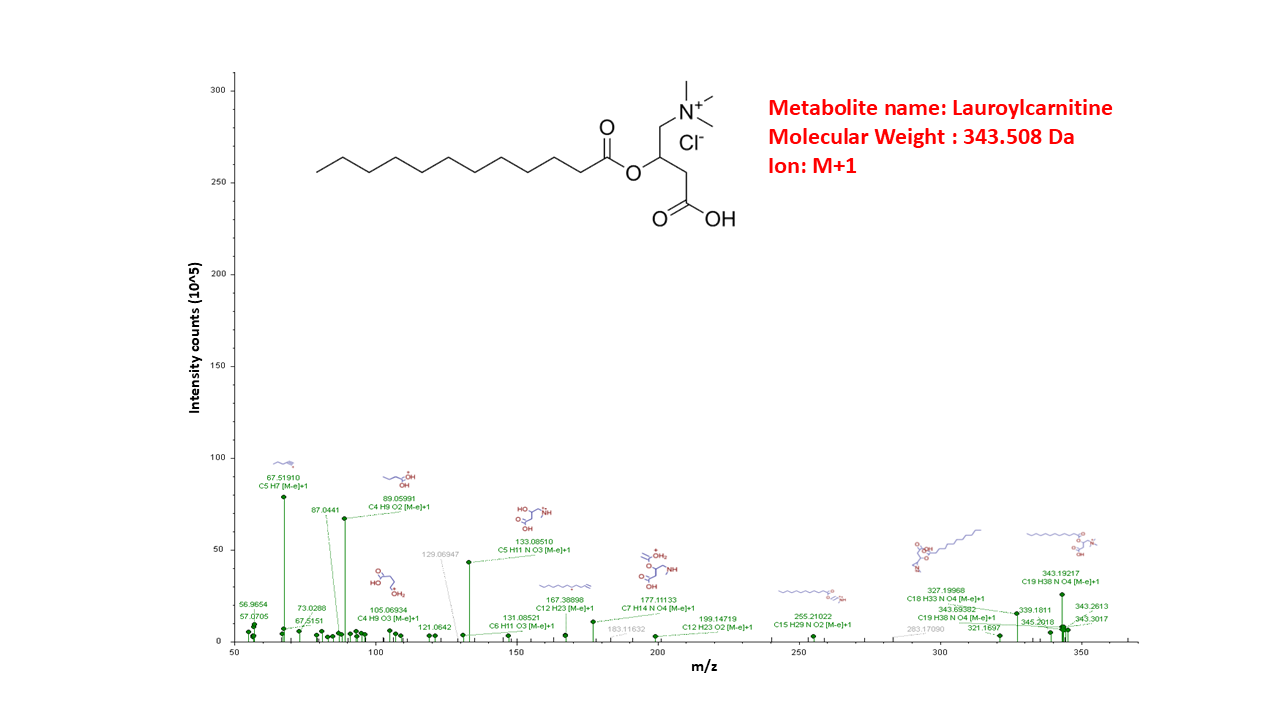

**54.**

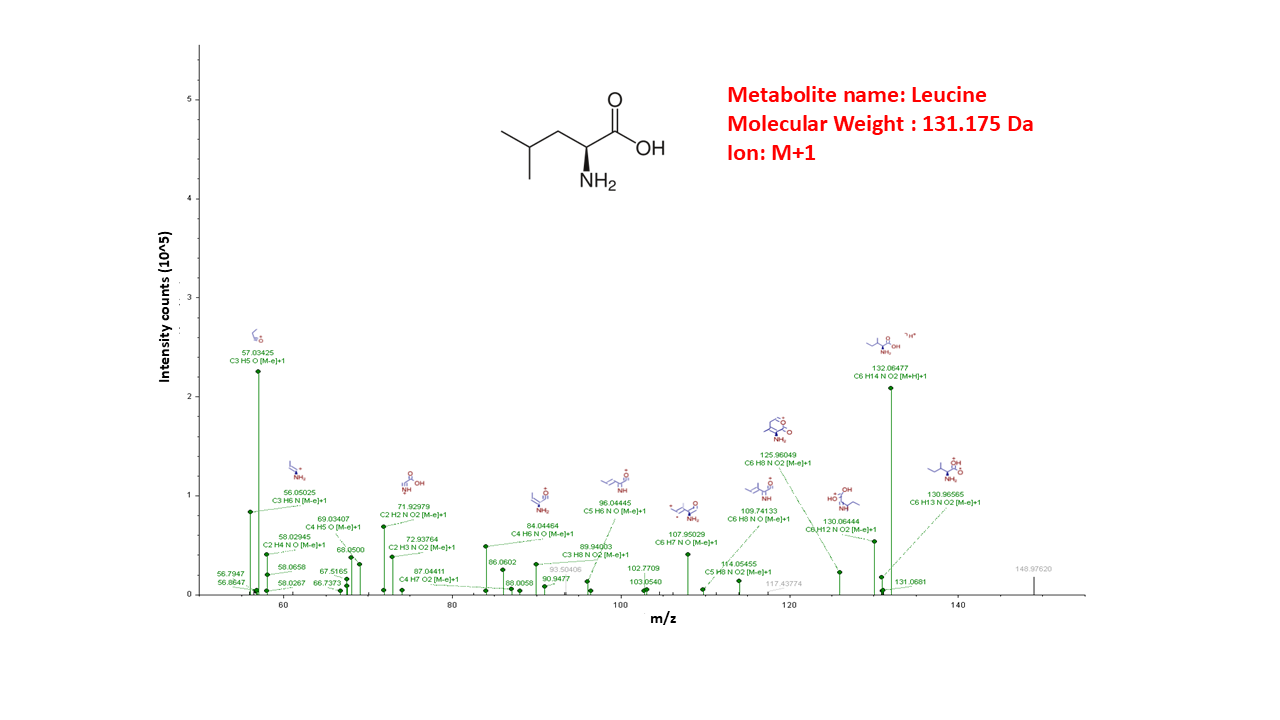

**55.**

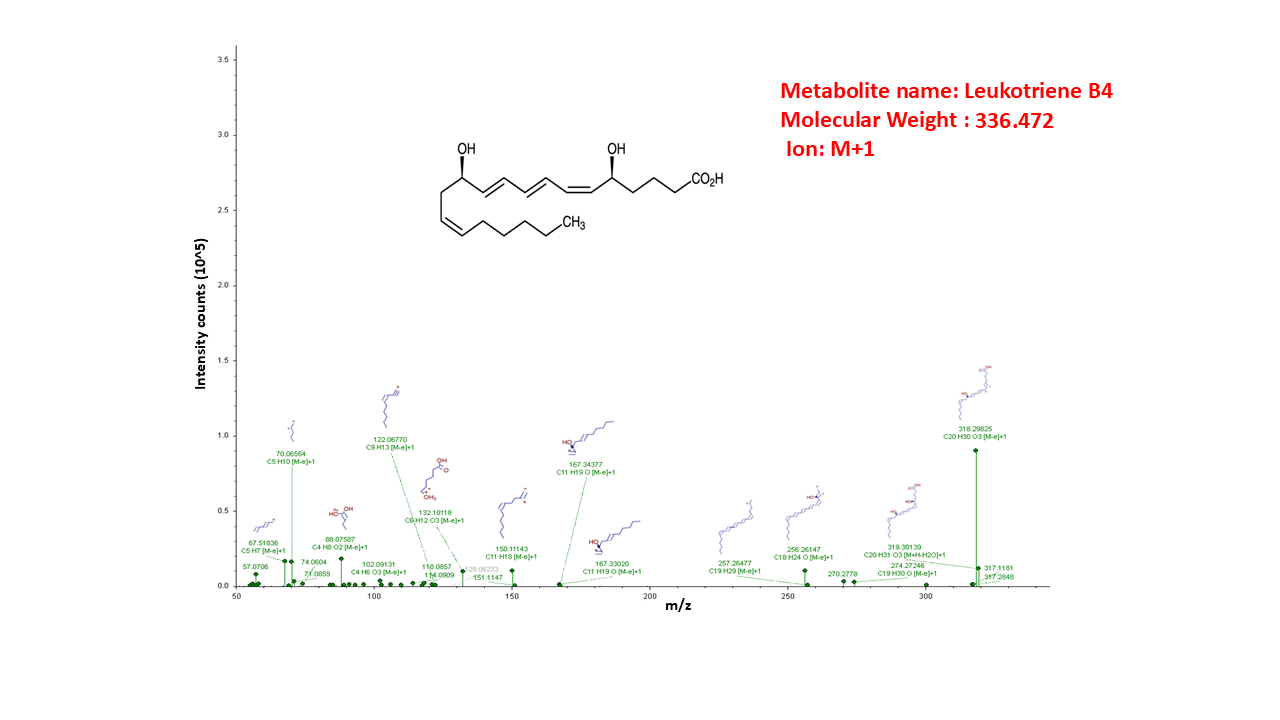

**56.**

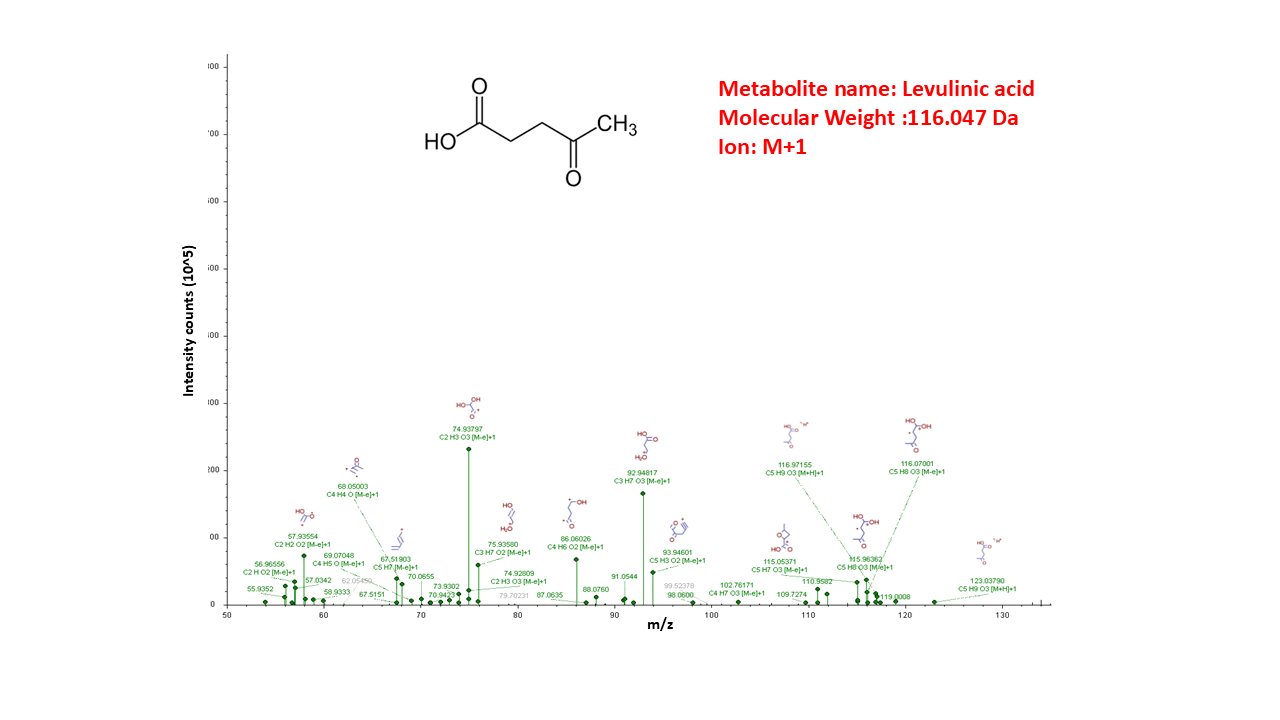

**57.**

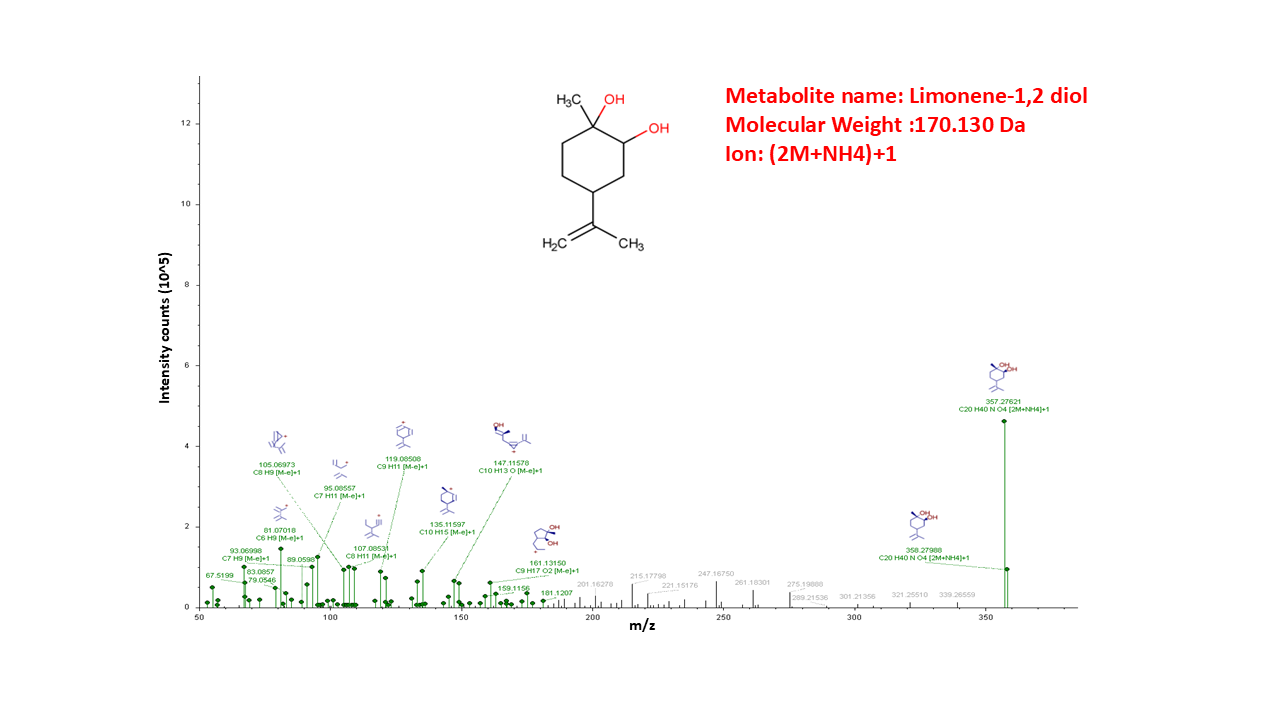

**58.**

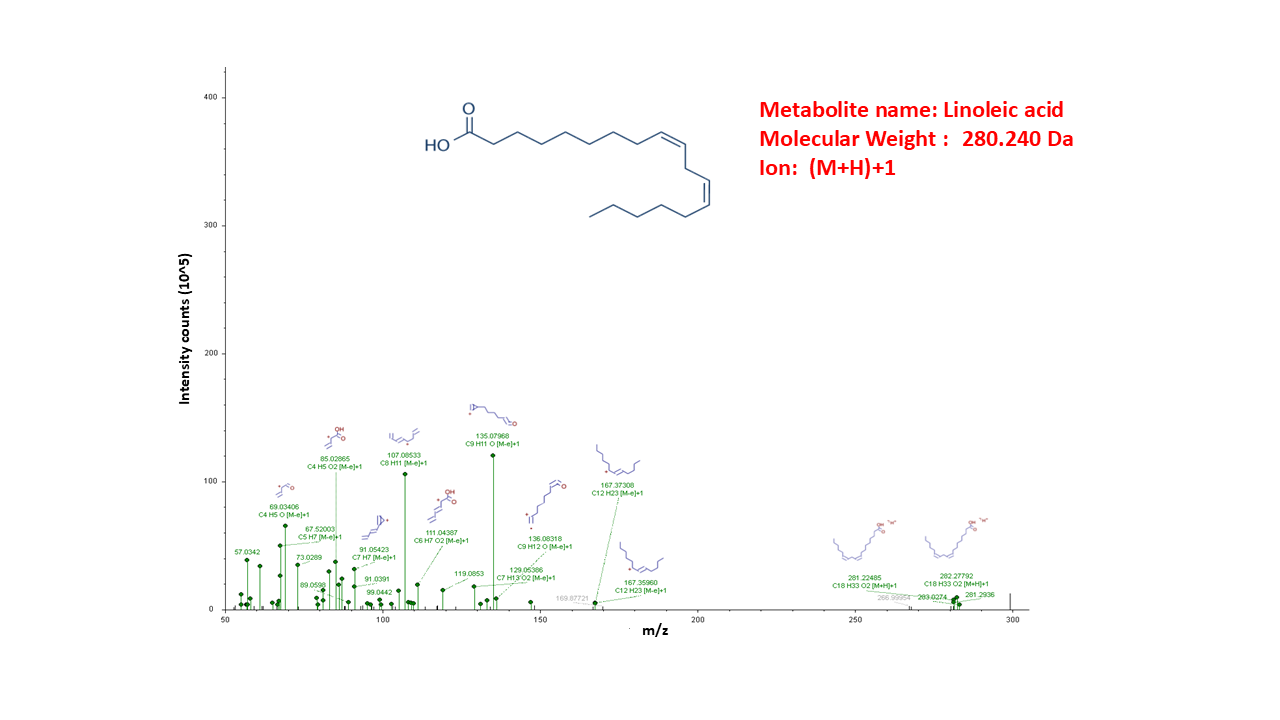

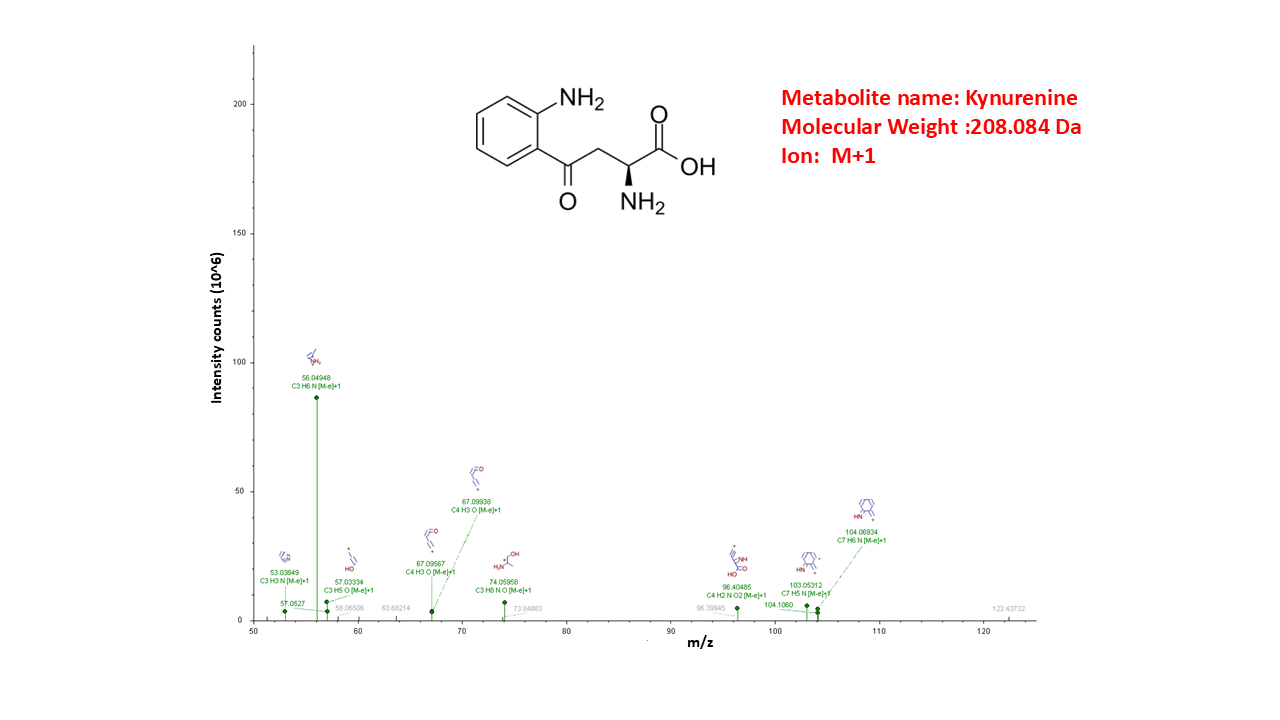

**59.**

**60.**

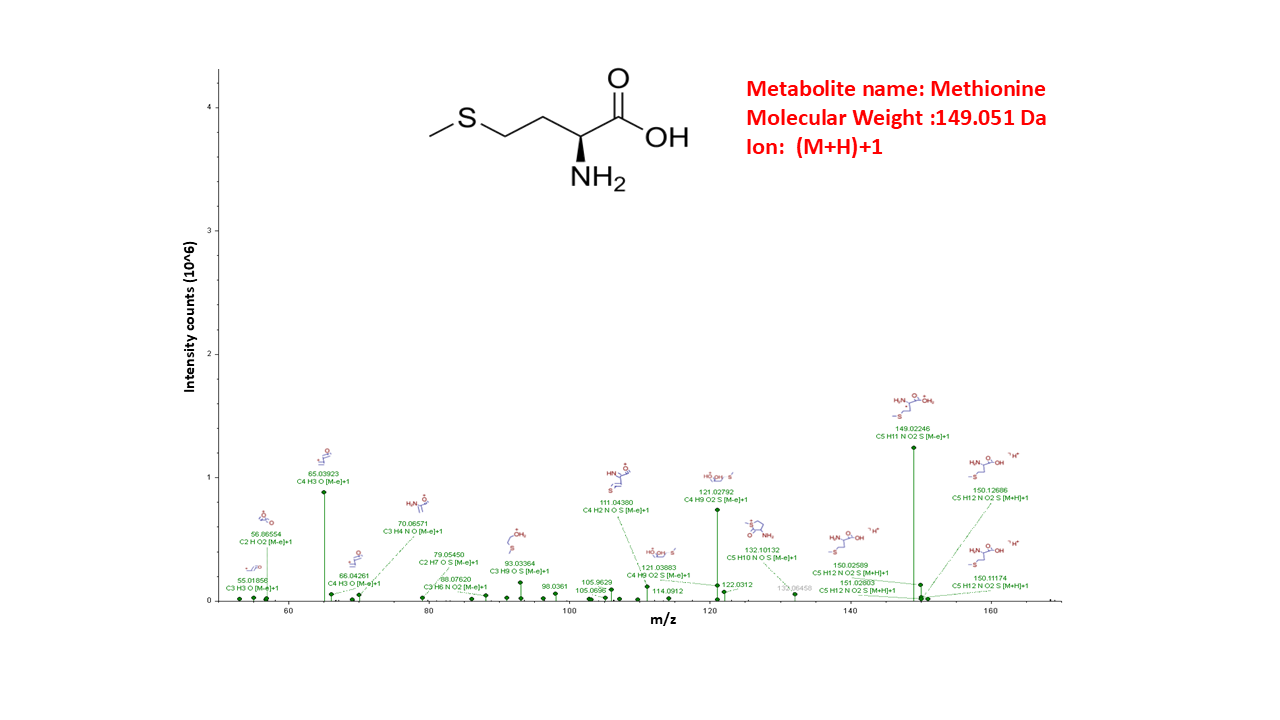

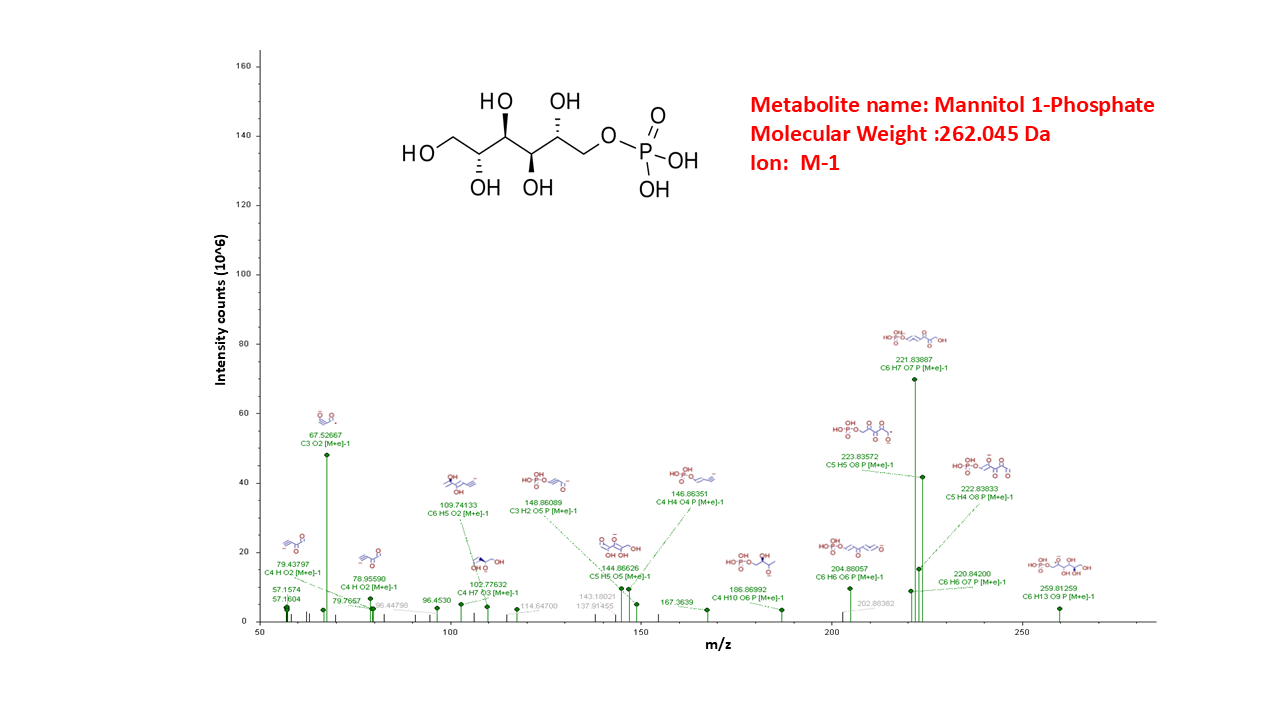

**62.**

**61.**

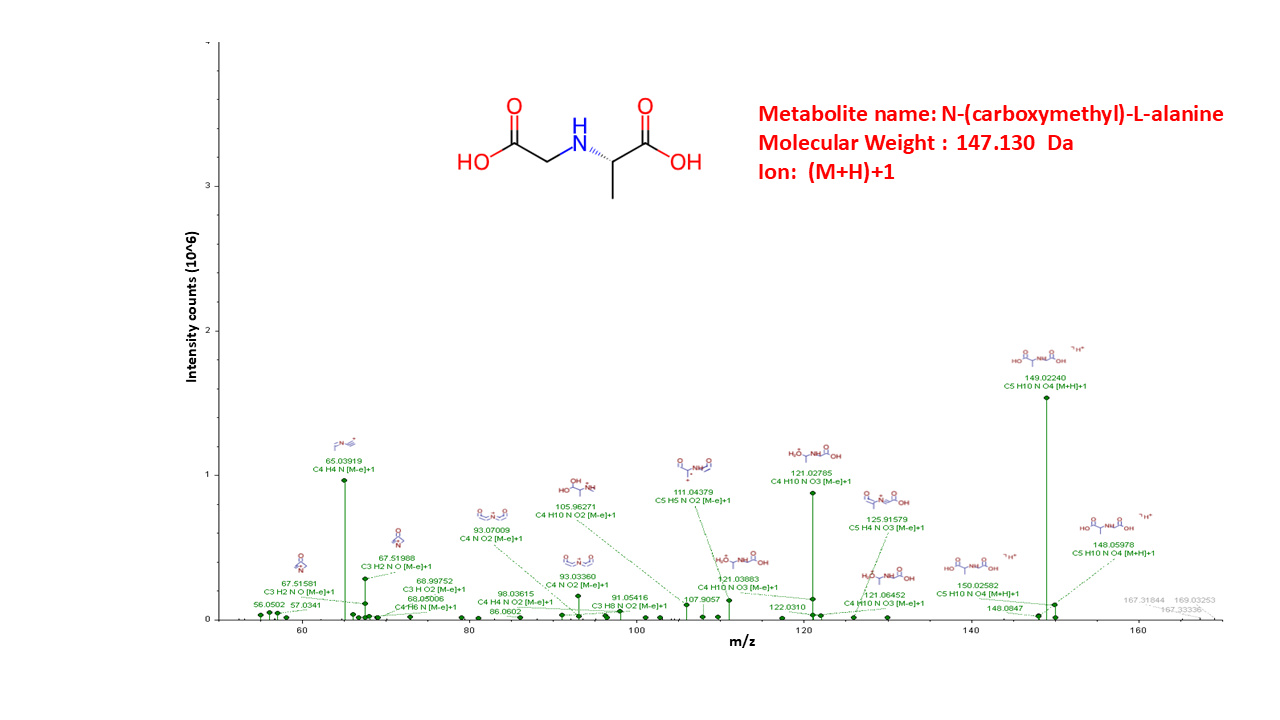

**63.**

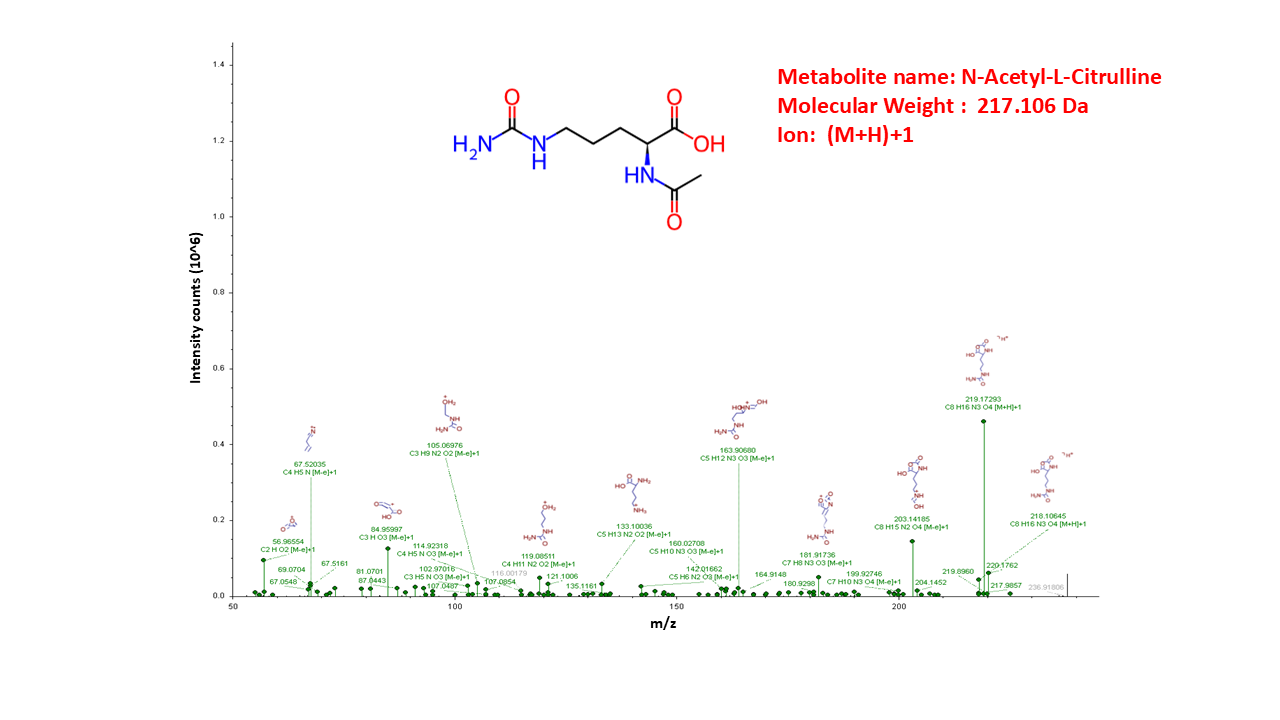

**64.**

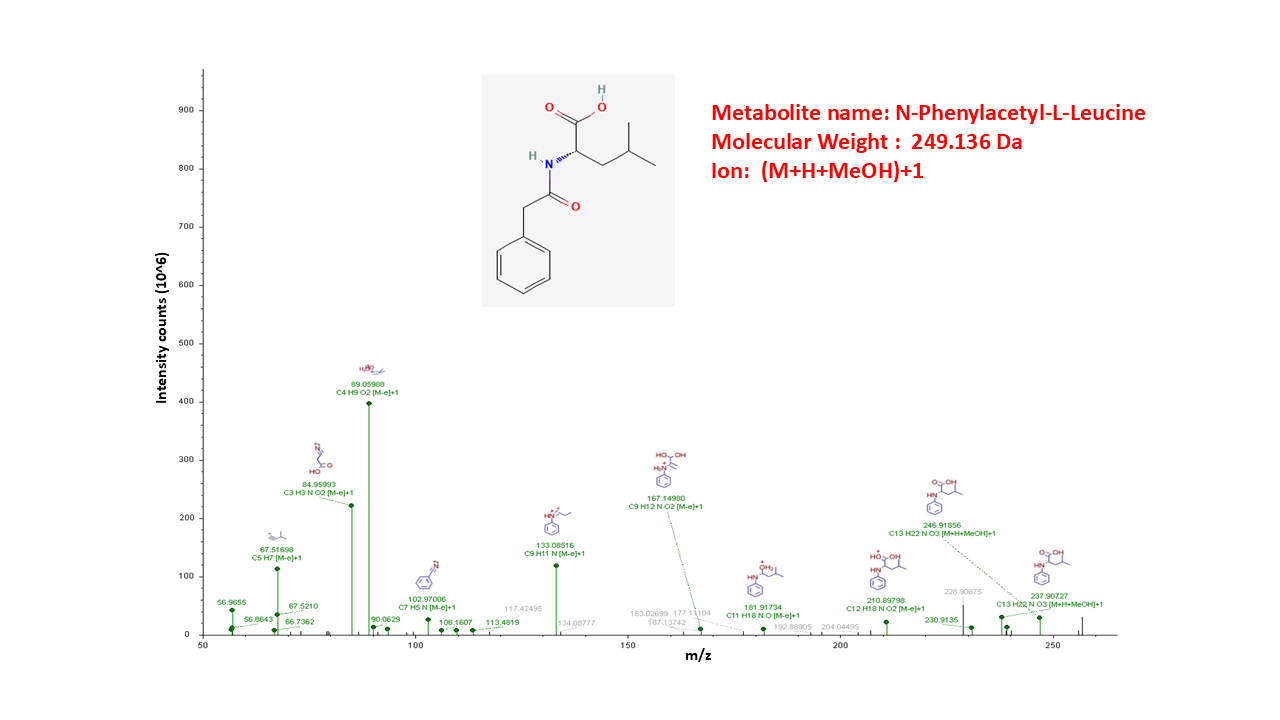

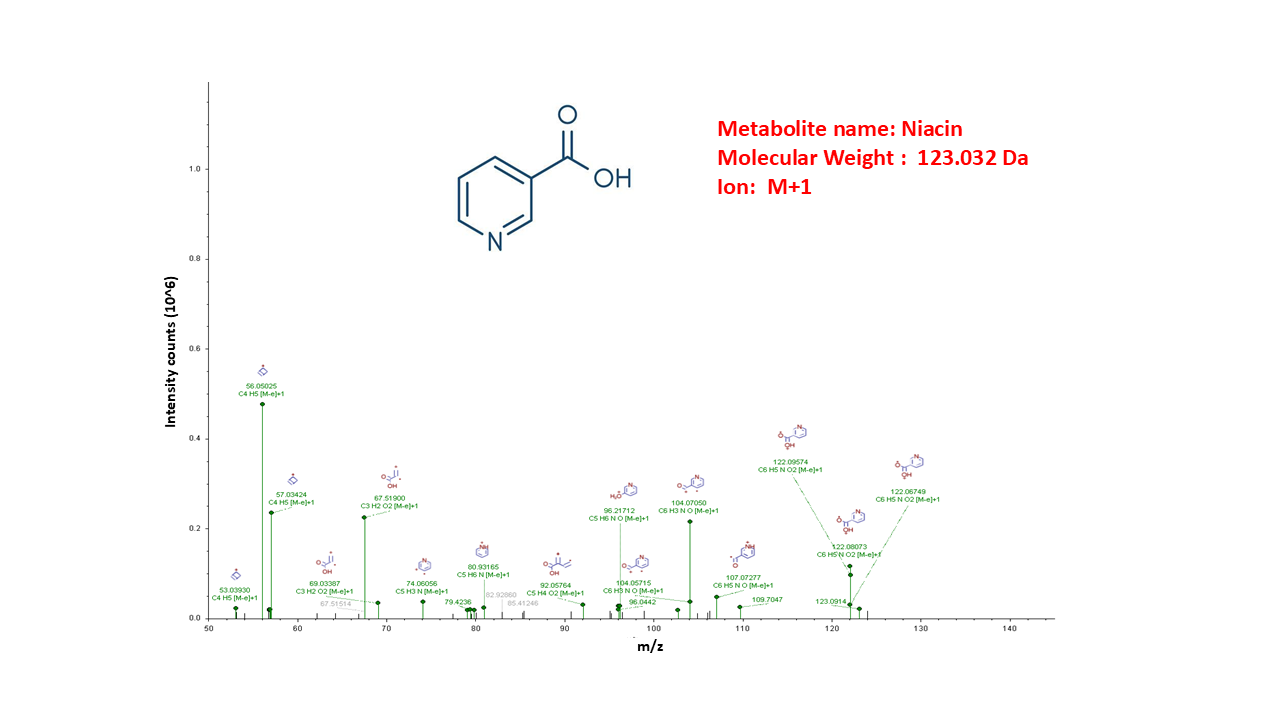

**66.**

**65.**

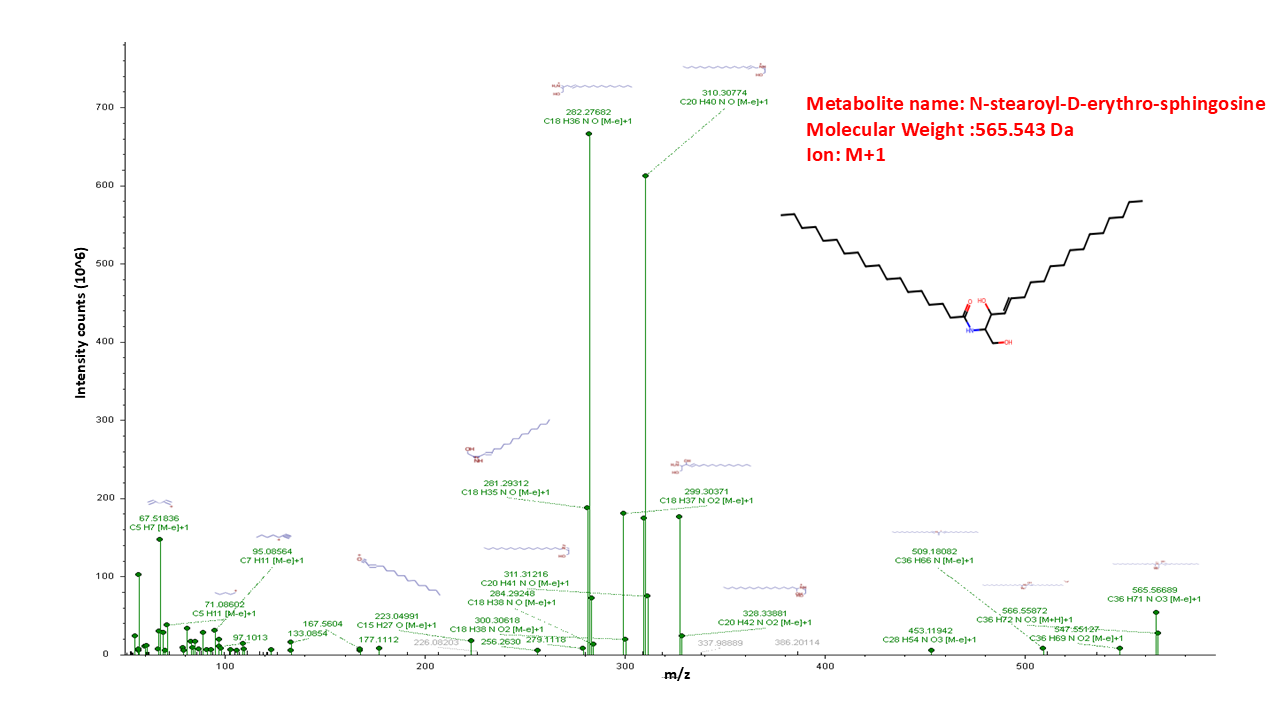

**67**.

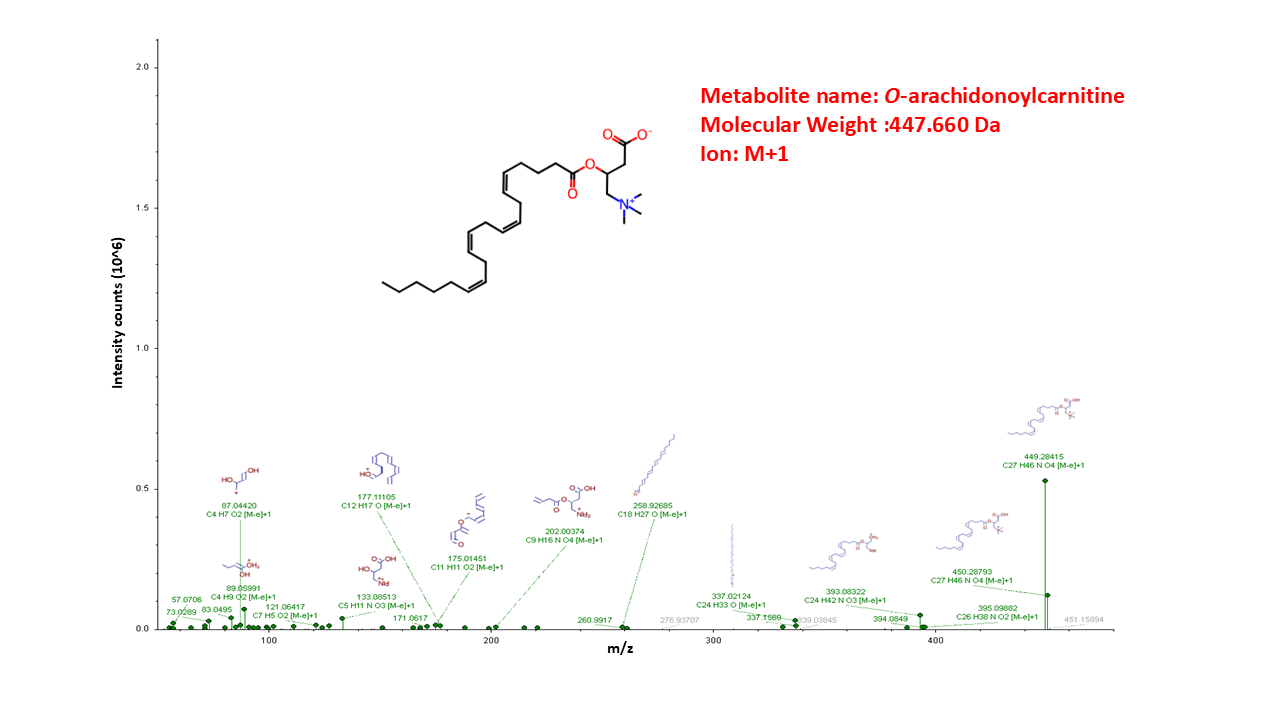

**68.**

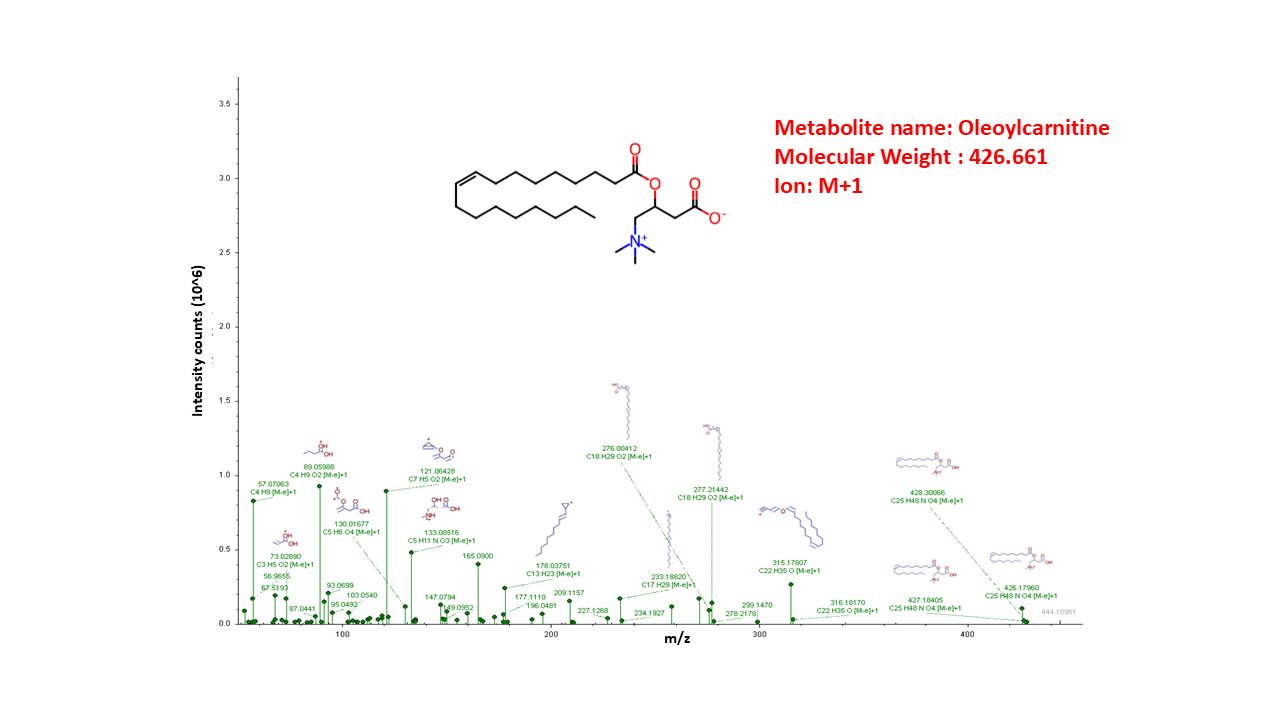

**69.**

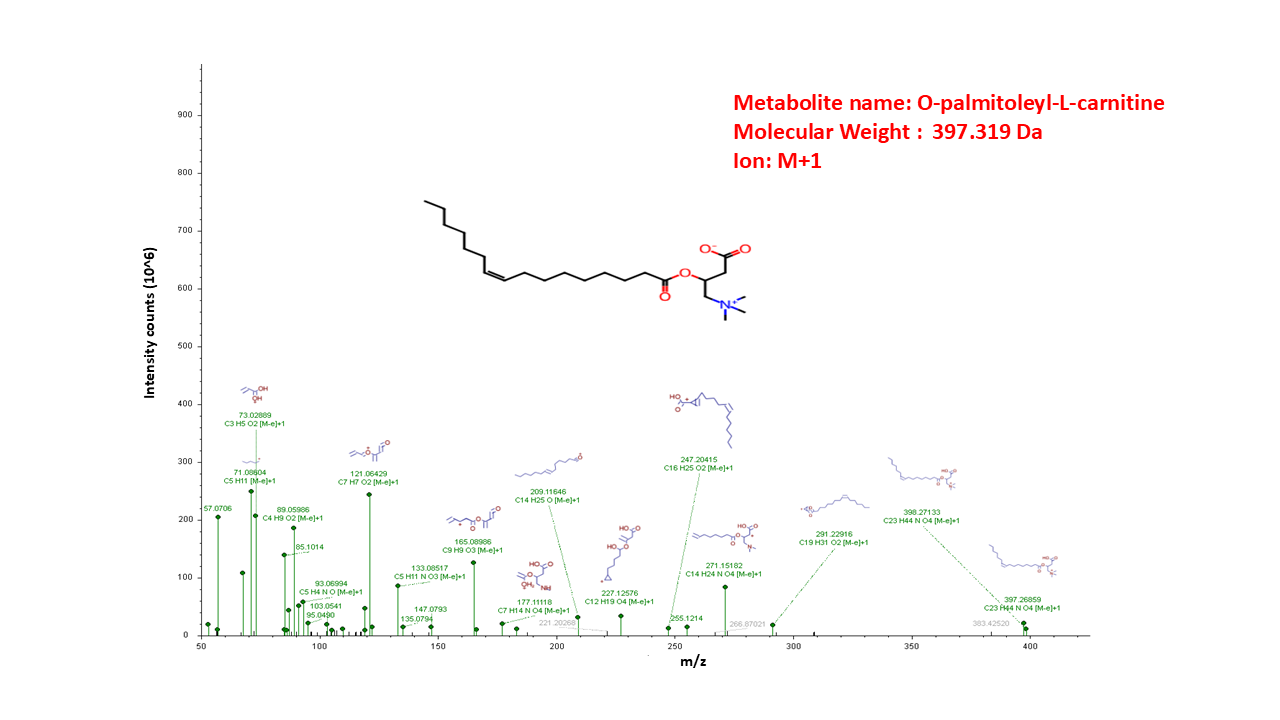

**70.**

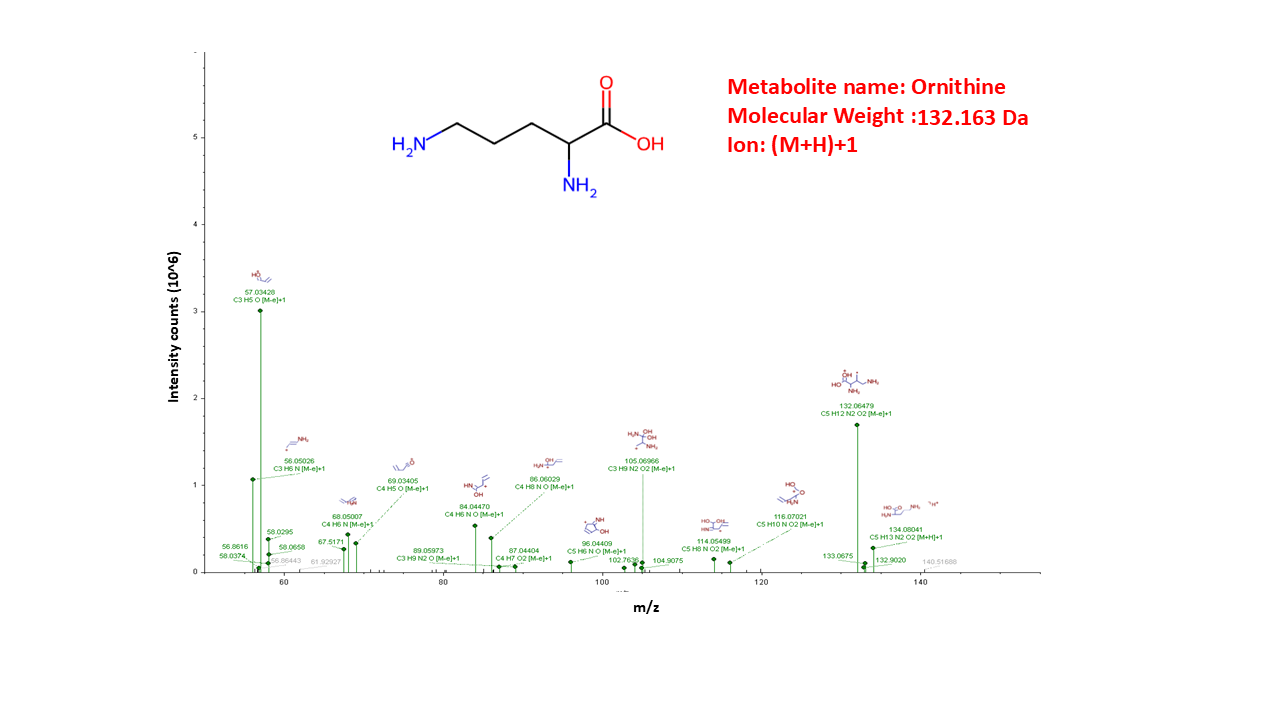

**71.**

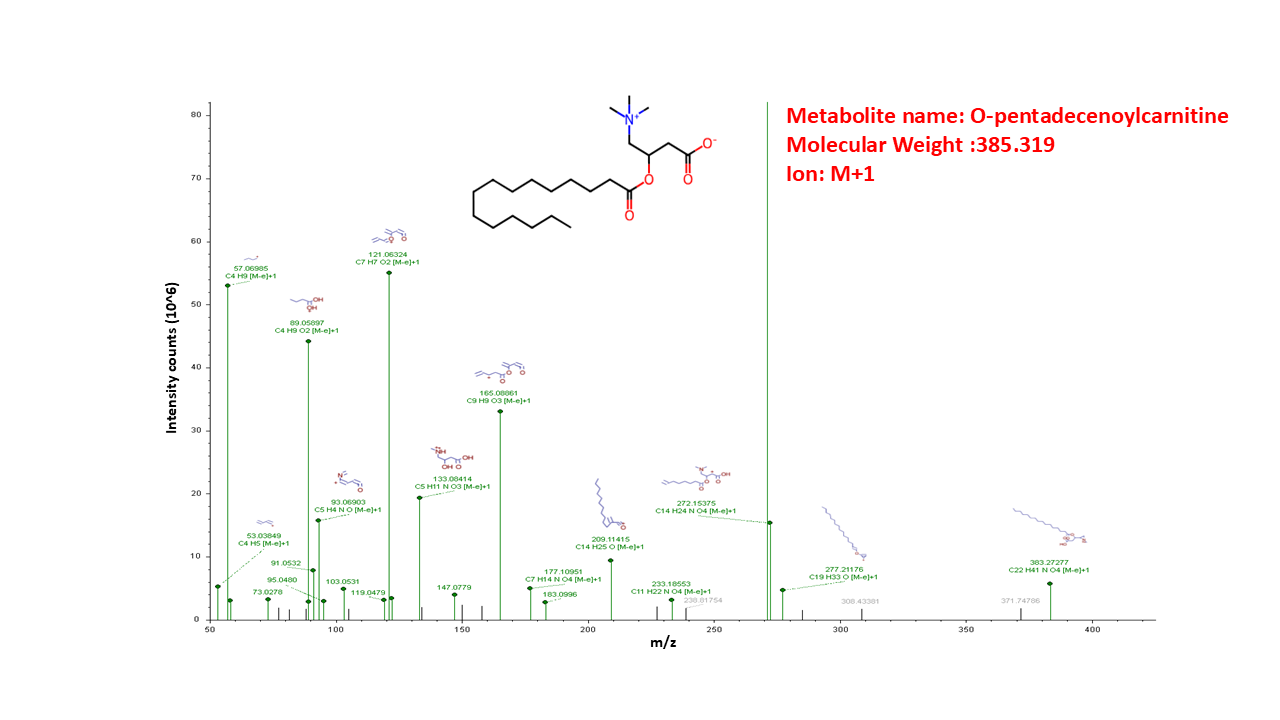

**72.**

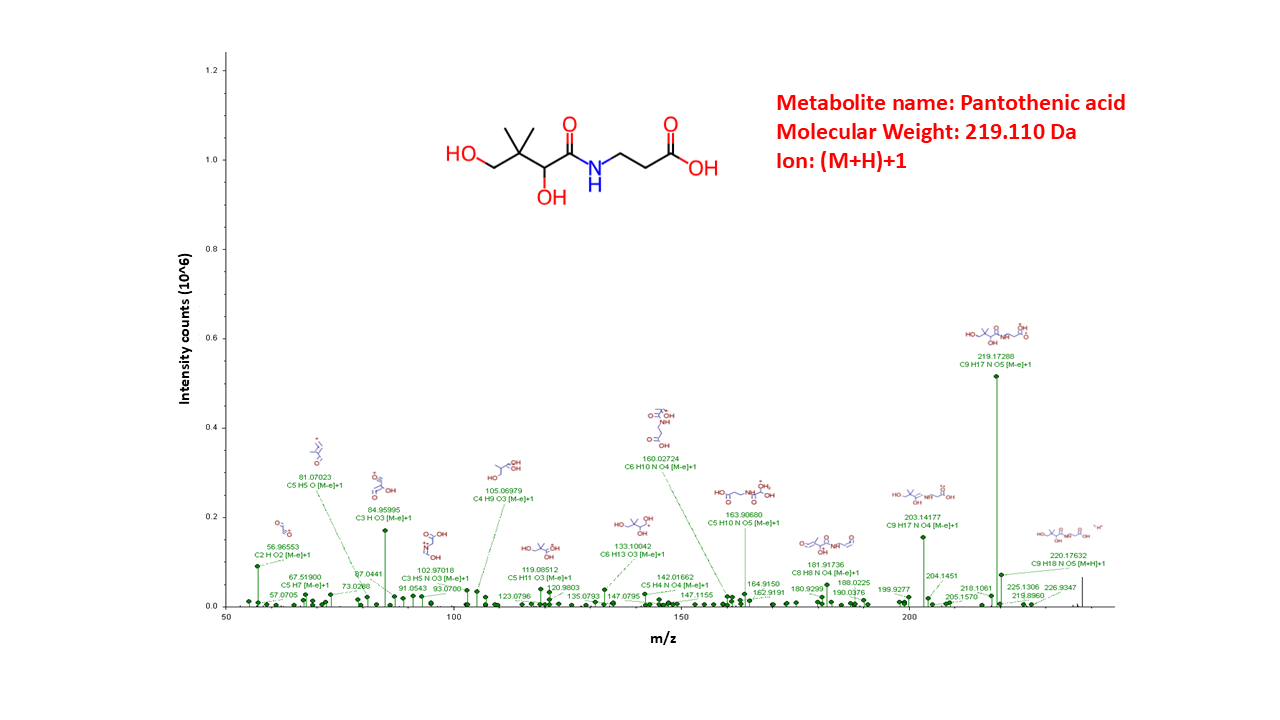

**73.**

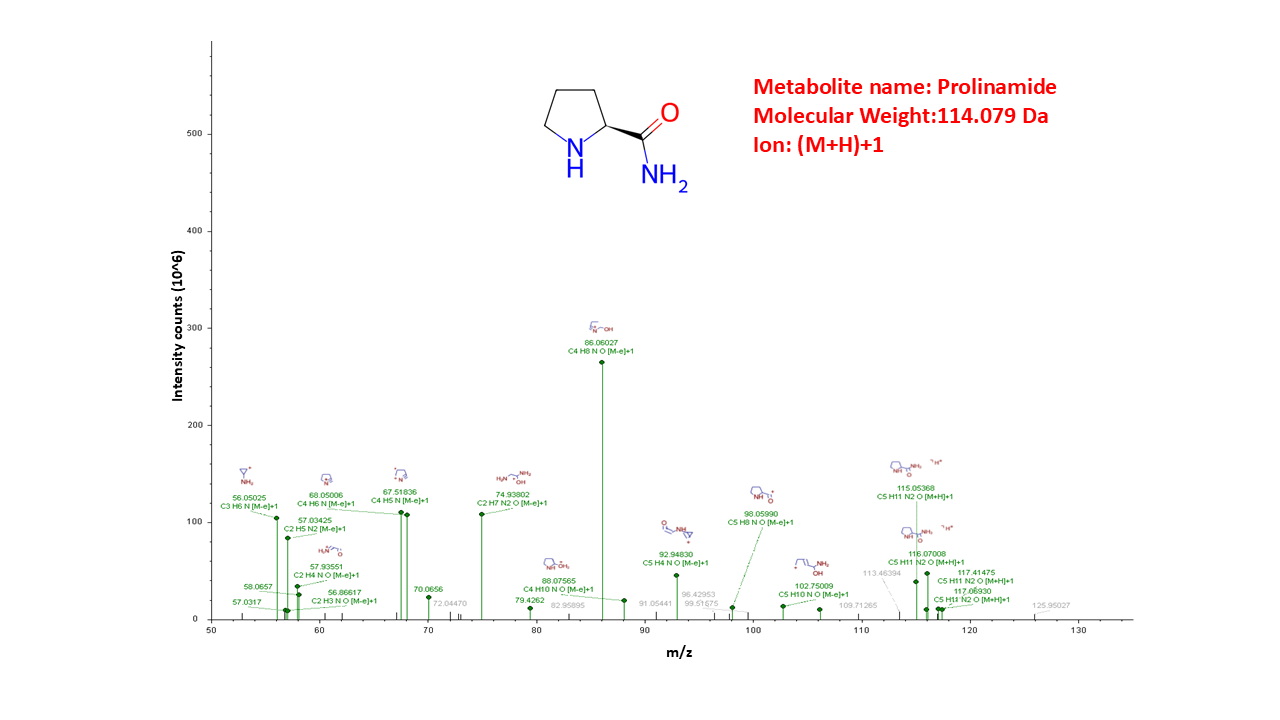

**74.**

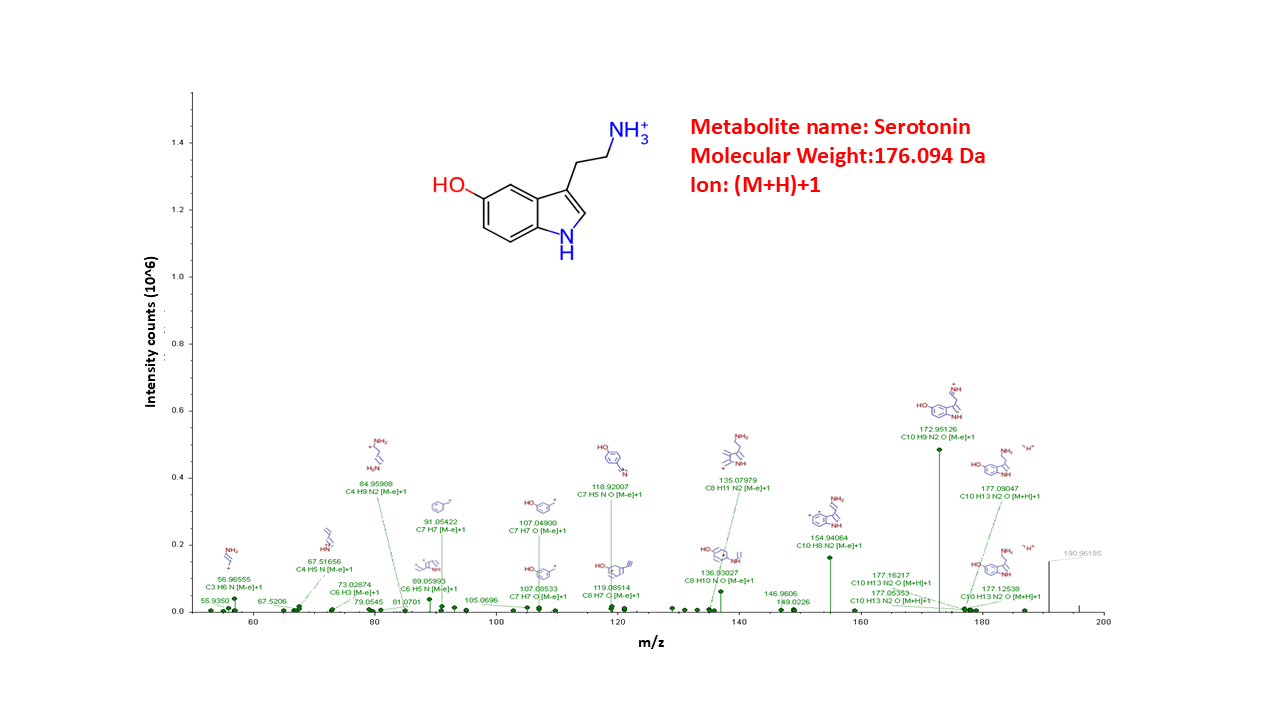

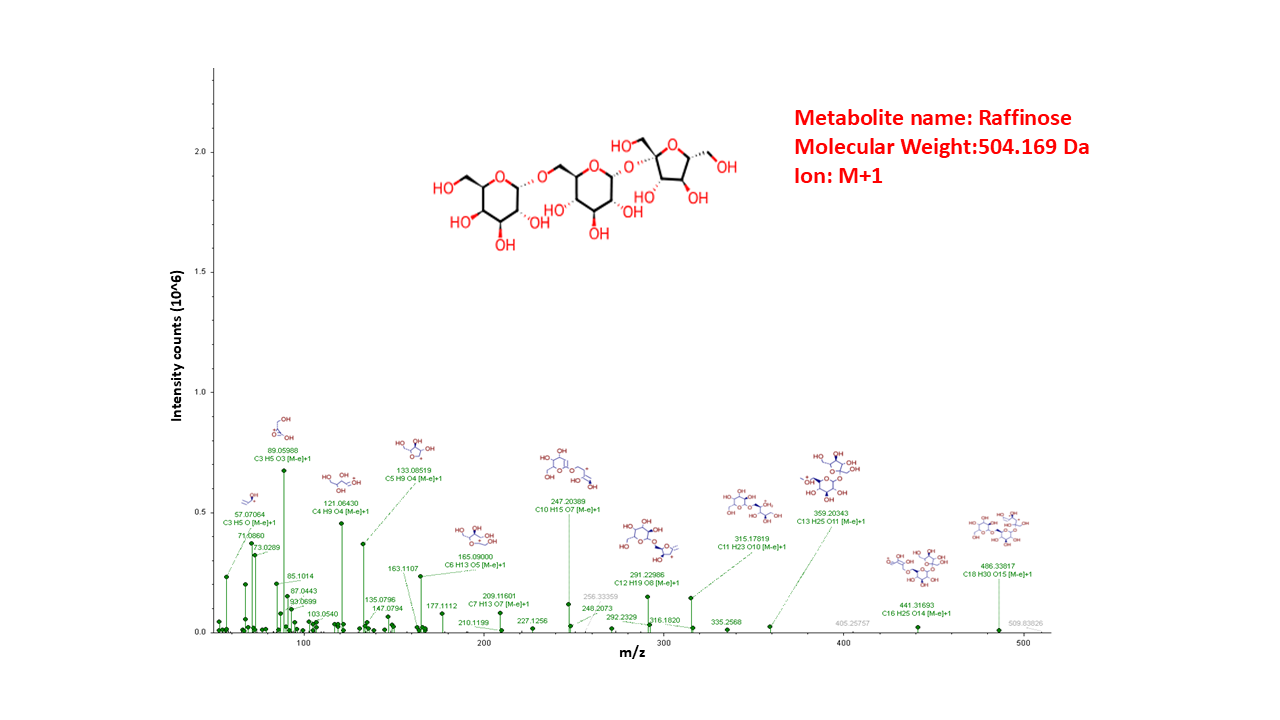

**76.**

**75.**

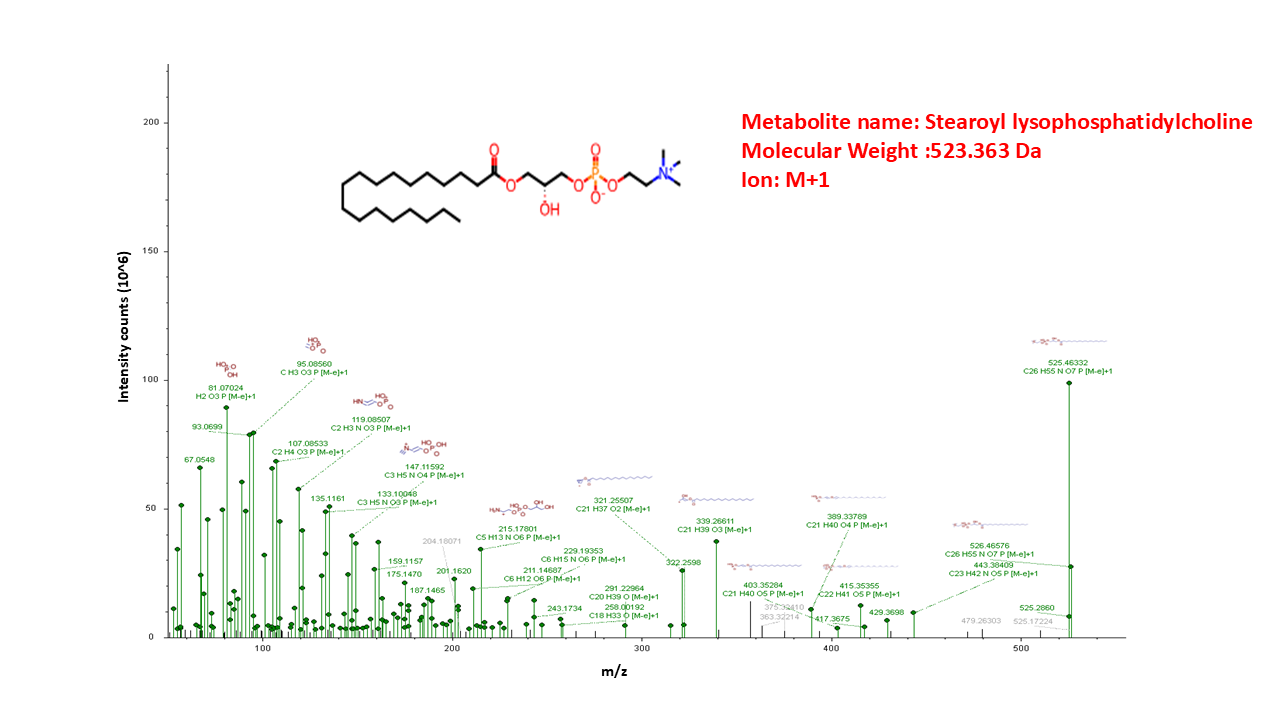

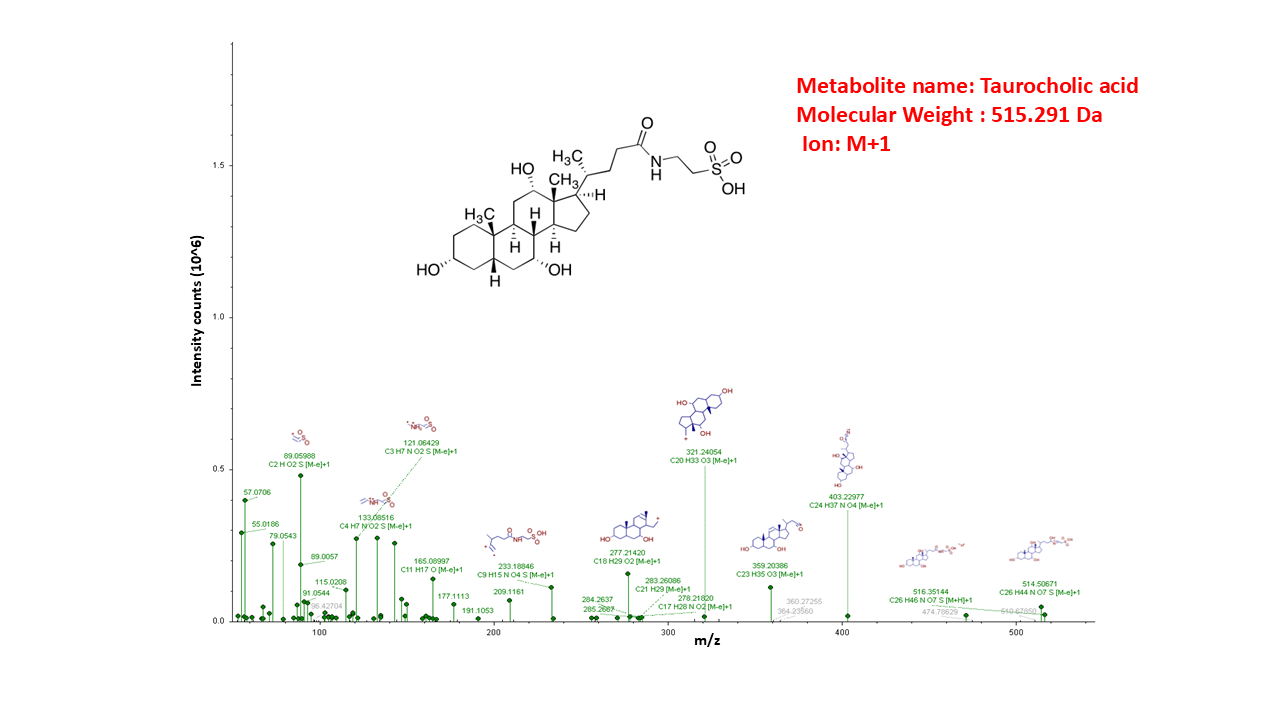

**78.**

**77.**

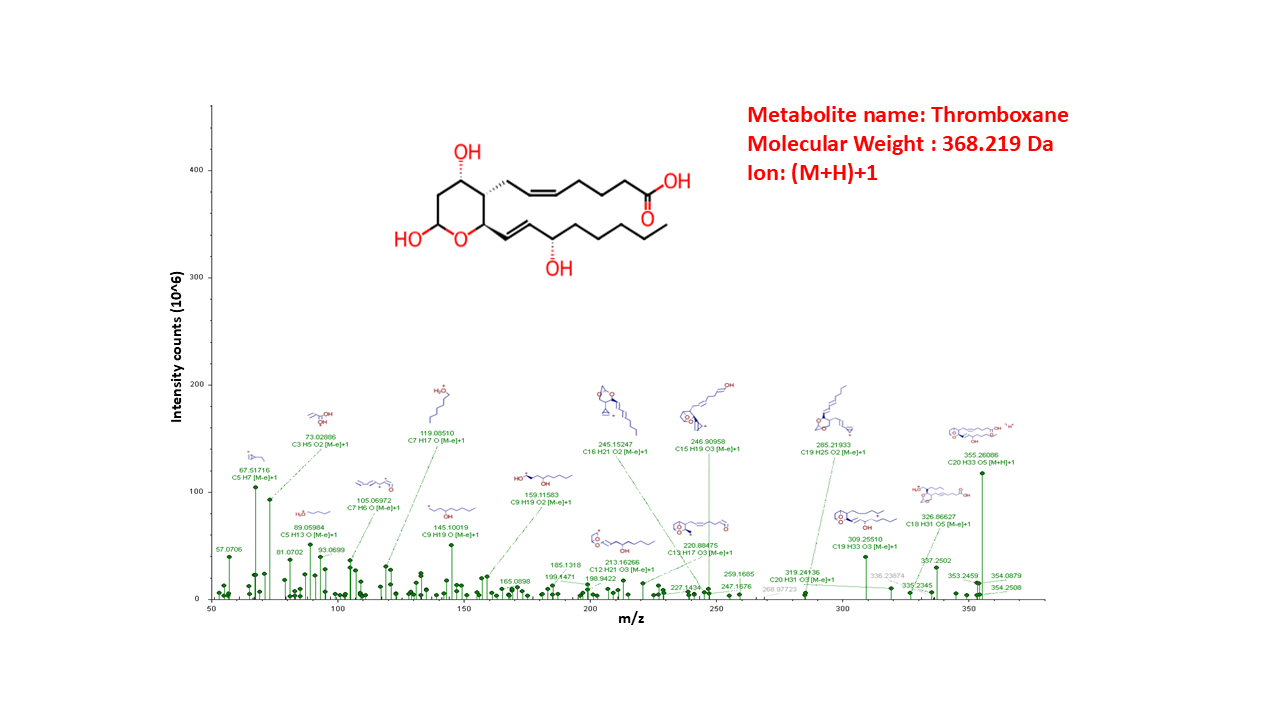

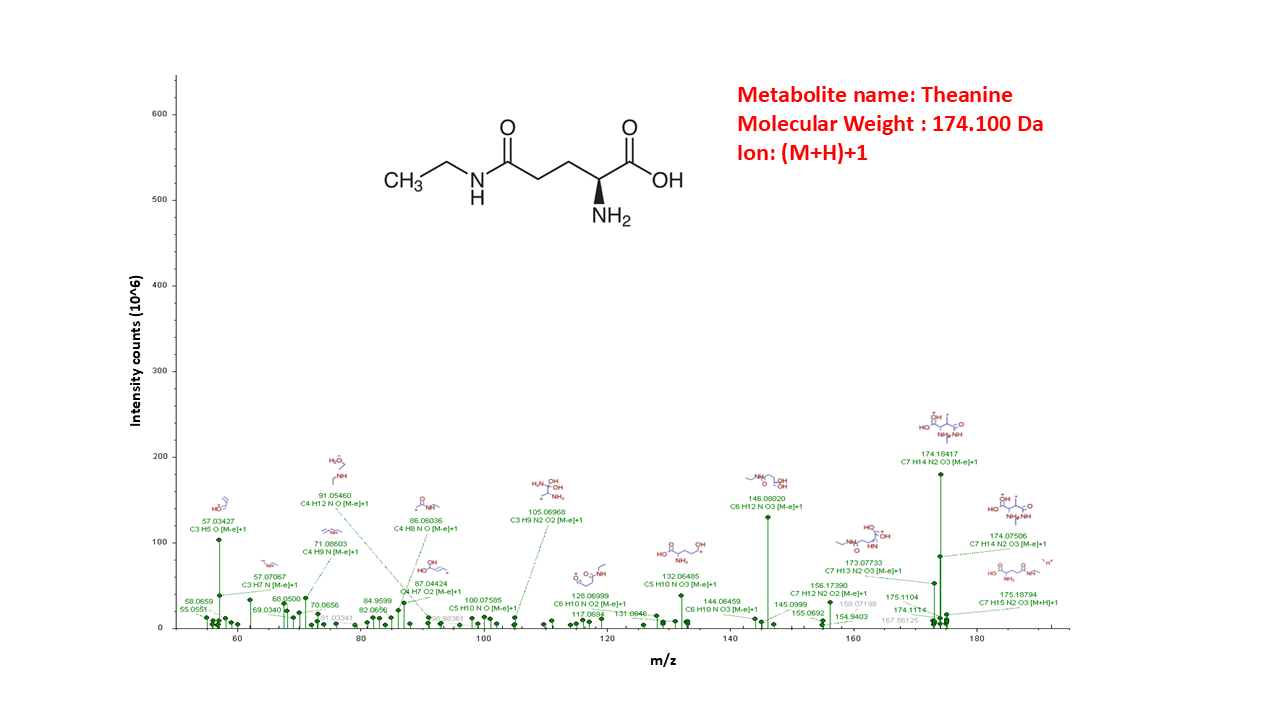

**79.**

**80.**

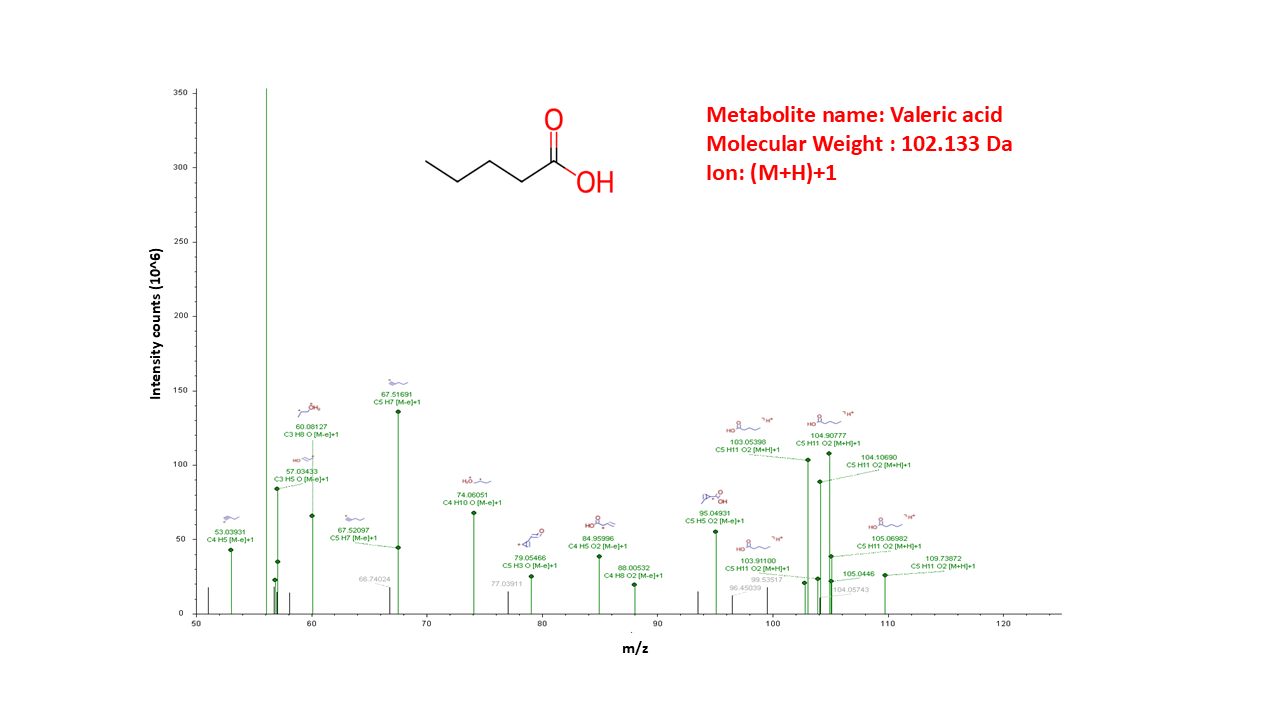

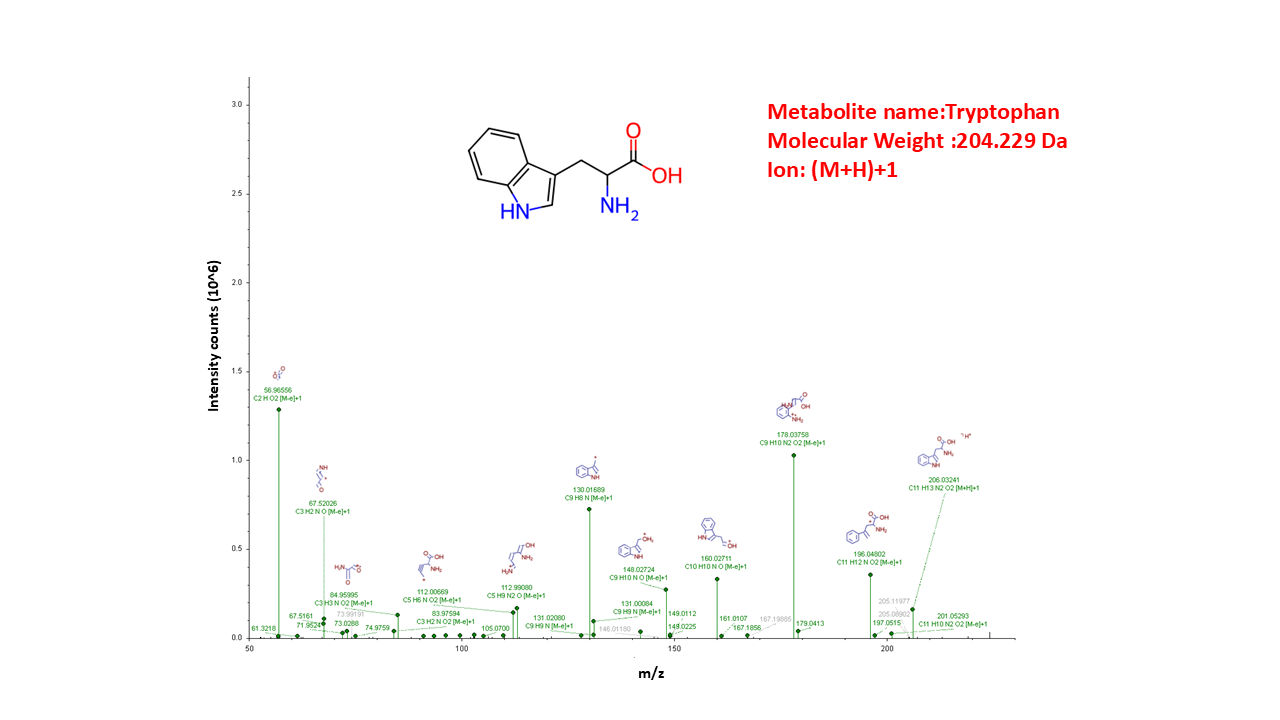

**81.**

**82.**

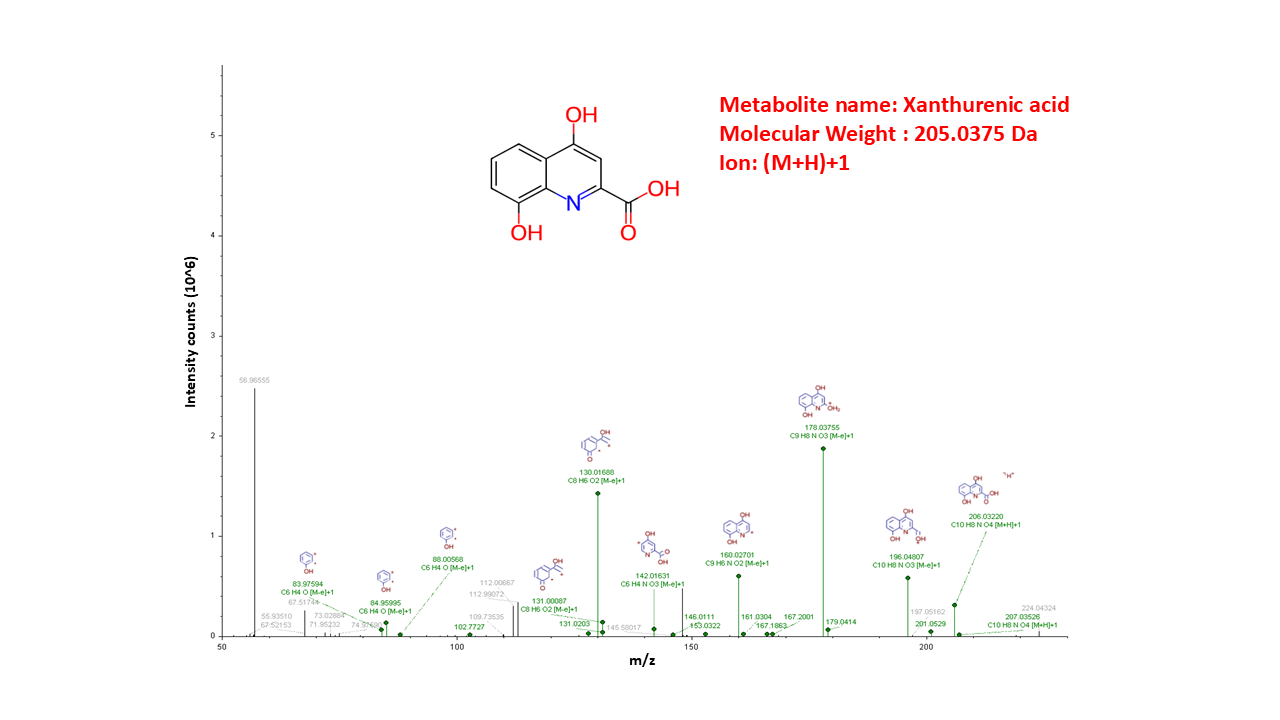

**84.**

**83.**

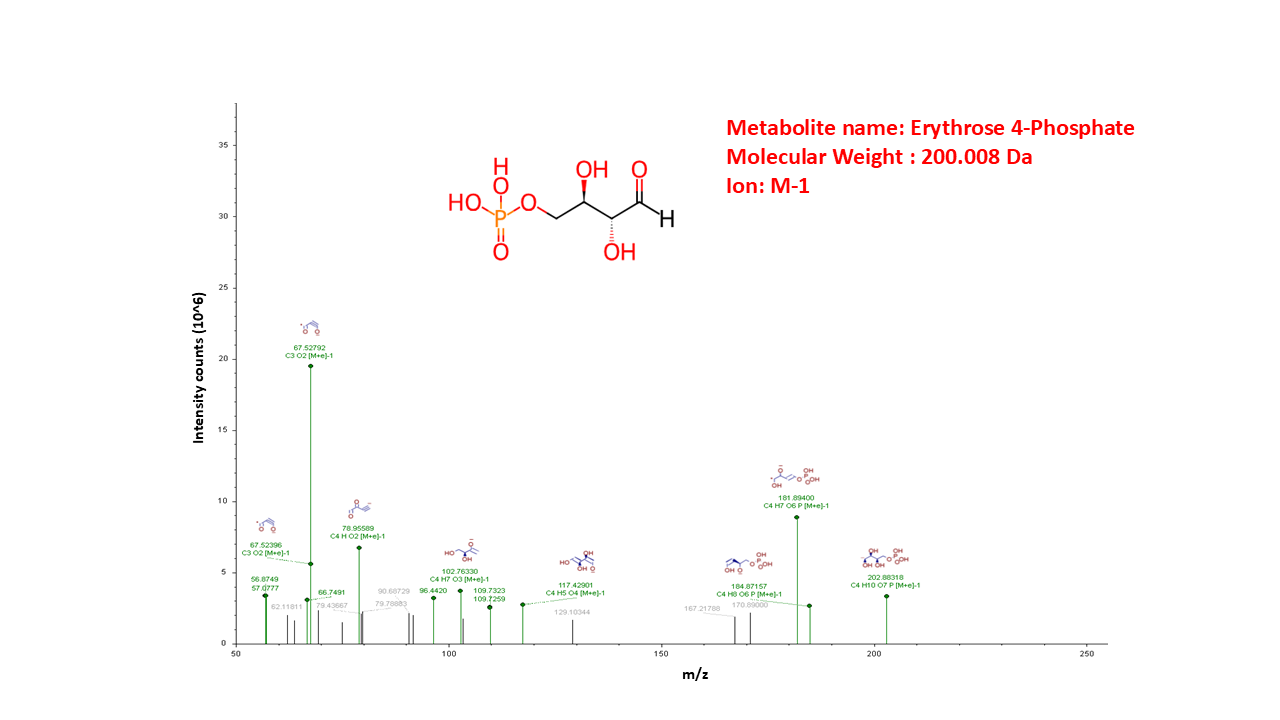

**Fig. S3	Plasma citrulline concentrations and their diagnostic performance in predicting mortality in SAH patients** : Comparison of plasma citrulline levels between SAH non-survivors (SAH-NS) and survivors (SAH-S), demonstrating significantly elevated concentrations in non-survivors (p < 0.0001). Receiver operating characteristic (ROC) curve analysis revealed excellent discriminatory performance of plasma citrulline for predicting non-survival, with an AUROC of 0.99, sensitivity of 97.44%, and specificity of 95%. Plasma citrulline cut-off value of >13 µM effectively identified SAH patients at increased risk of mortality.

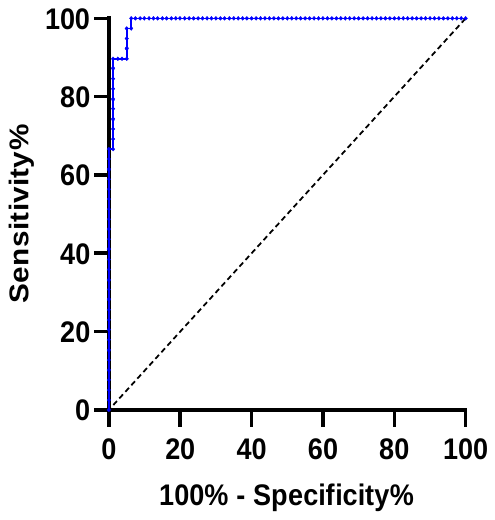

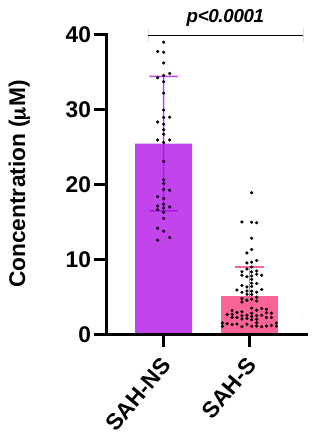
**Fig.S4	Machine Learning Workflow for Validation of Exhaled Breath Condensate Metabolites Associated with Non-Survival in Severe Alcohol-Associated Hepatitis**

**Citrulline concentration : >14 μM**

**Citrulline ROC**

**Plasma Citrulline concentration**

**AUROC : 0.99**

**Sensitivity: 97.44%**

**Specificity: 95%**

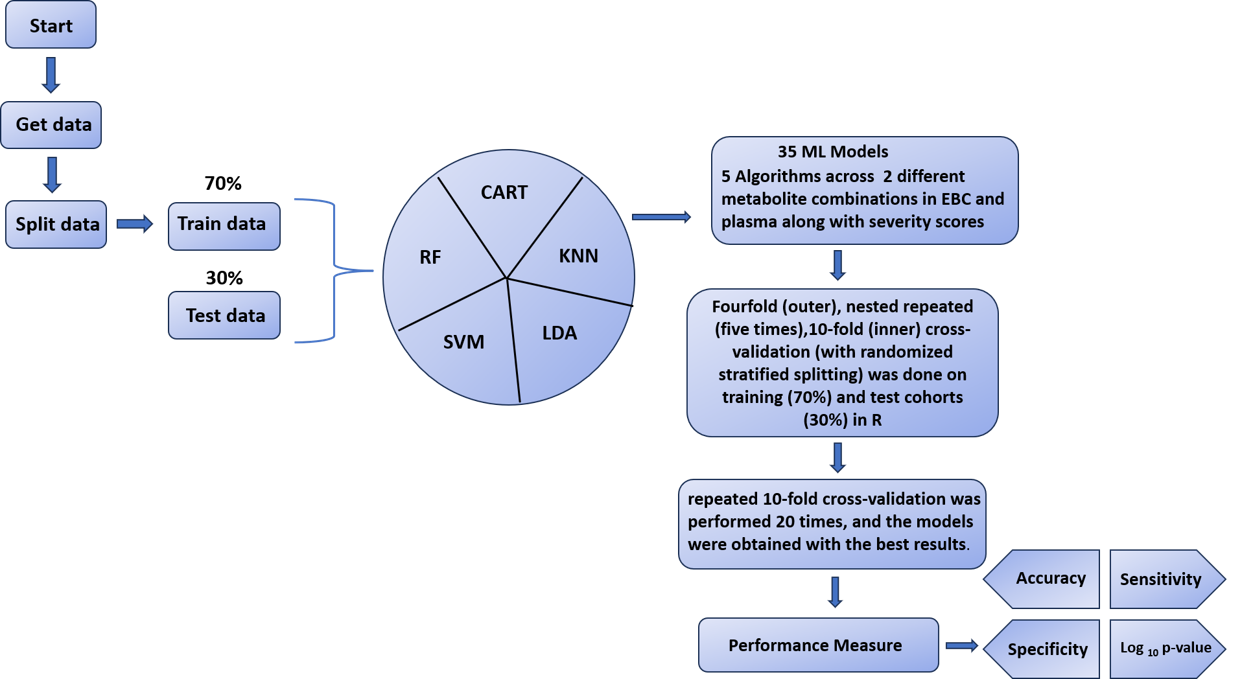

**Fig. S5:** Confusion matrix for different ML models used to identify indicators associated with SAH non-survivors.

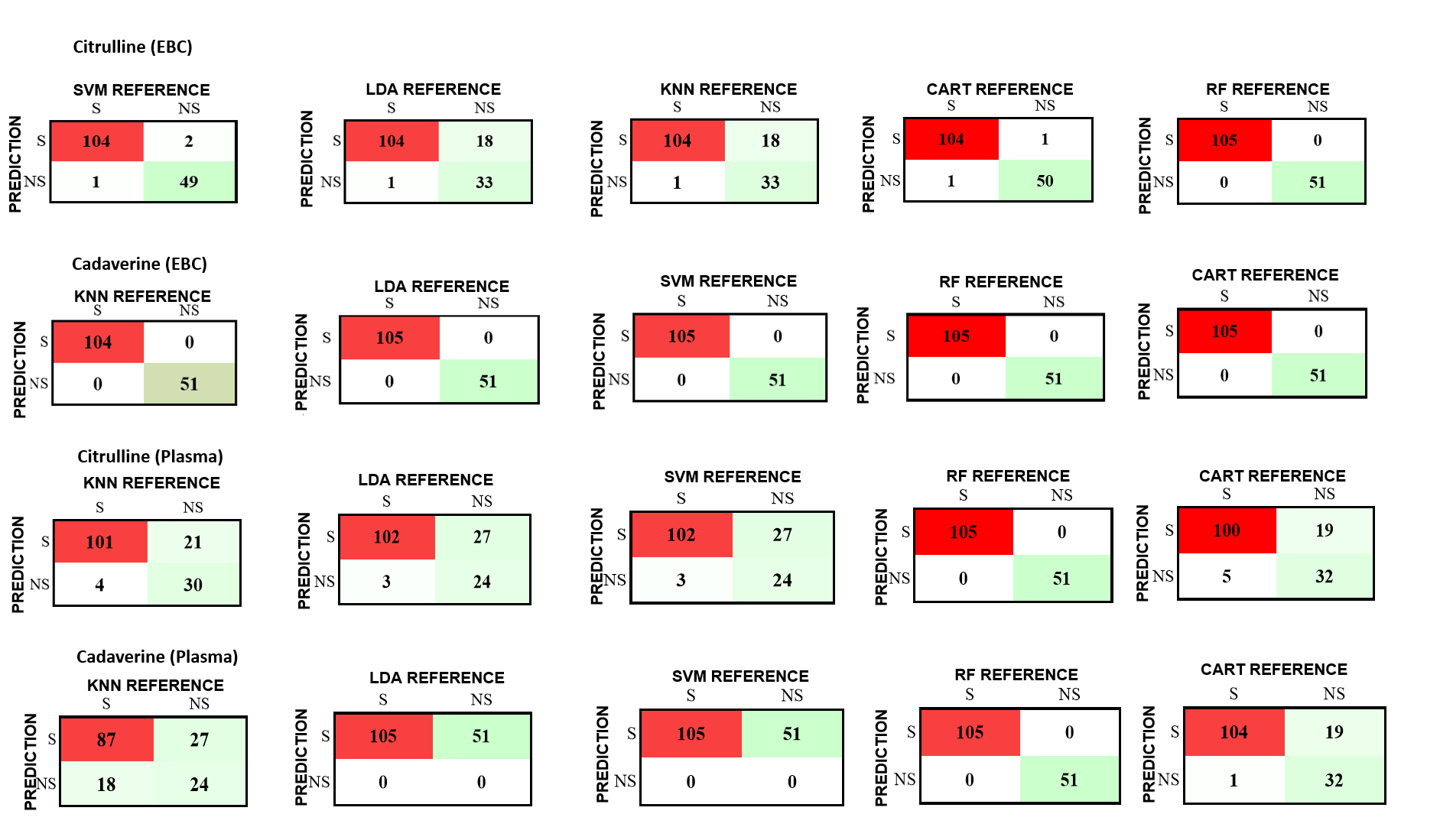

**Fig.S6** Diagnostic Classification Performance of Citrulline and Cadaverine for Distinguishing Alcoholic cirrhosis (AC) from Healthy Individuals

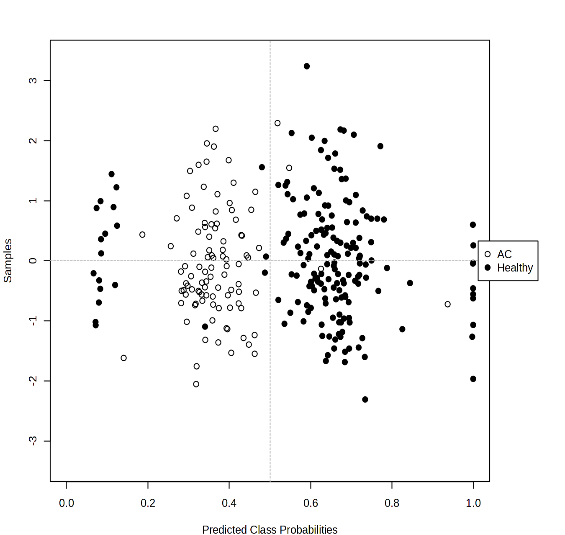

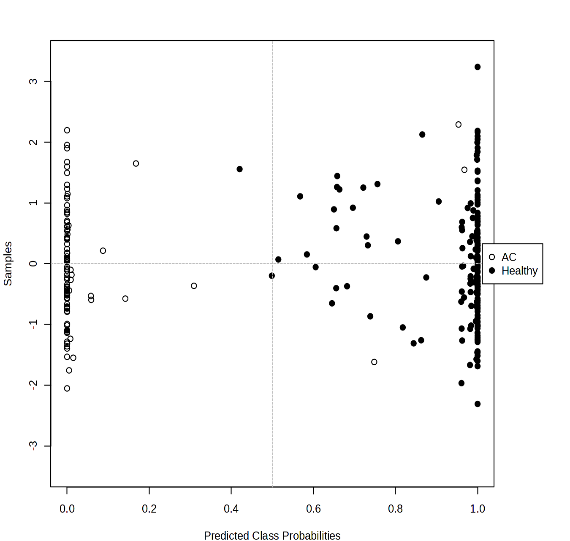

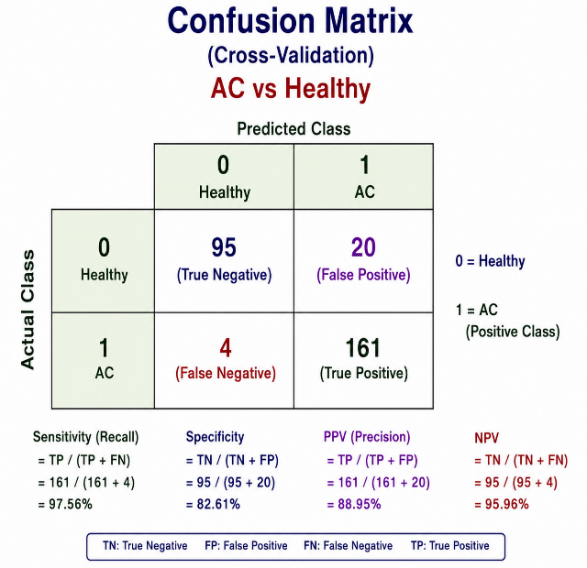

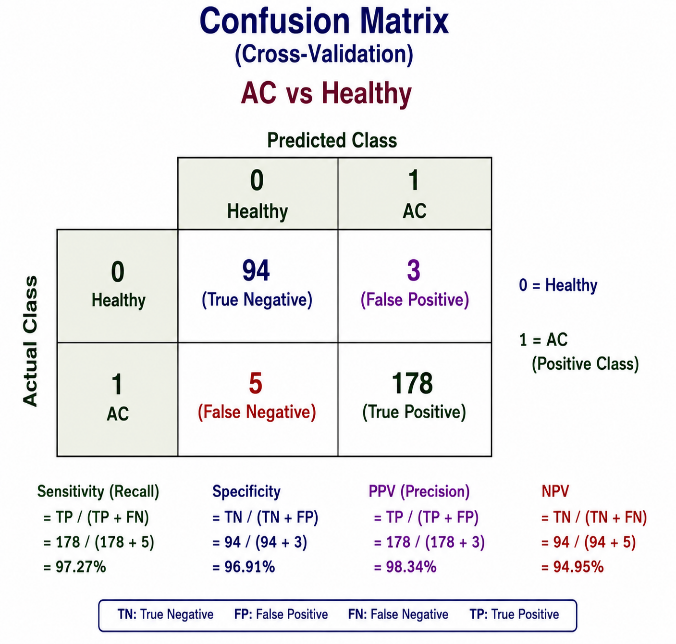

**Sensitivity: 97.58 %**

**Specificity : 82.61 %**

**PPV : 88.95%**

**NPV : 95.96 %**

**Cadaverine**

**Citrulline**

**Sensitivity: 97.27 %**

**Specificity: 96.91 %**

**PPV : 98.34 %**

**NPV : 94.95 %**

**Fig. S7:** Comparative global proteomic analysis of neutrophils following cadaverine, LPS and PMA stimulation. Venn diagrams depict the overlap of upregulated protein signatures across treatment groups, highlighting 3742 proteins following cadaverine treatment alone and 3982 downregulated proteins following cadaverine-plus-LPS stimulation. (p<0.05;Mann-Whitney U test). Pathway enrichment analysis of the shared downregulated proteins identified in cadaverine-treated and cadaverine-plus-LPS-stimulated neutrophils demonstrating associated biological pathways and functional processes.

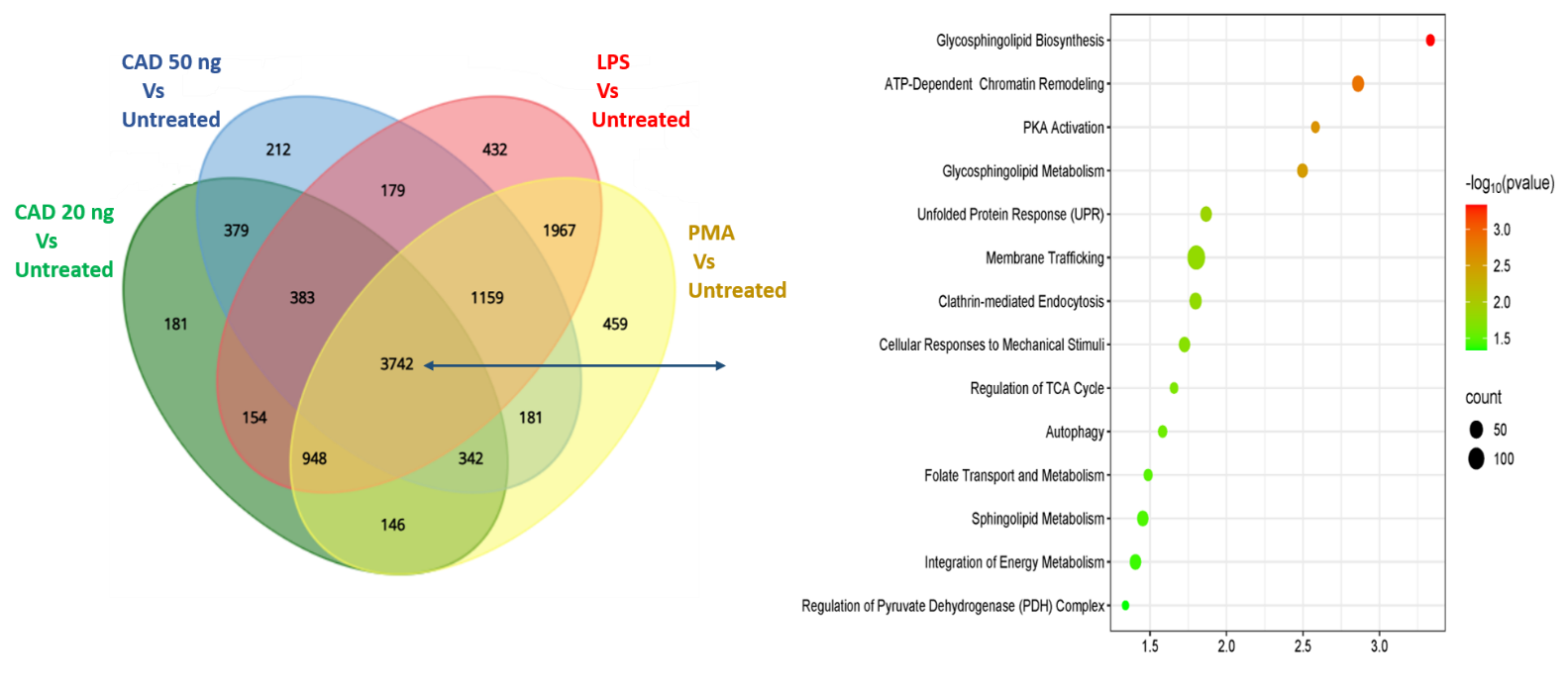

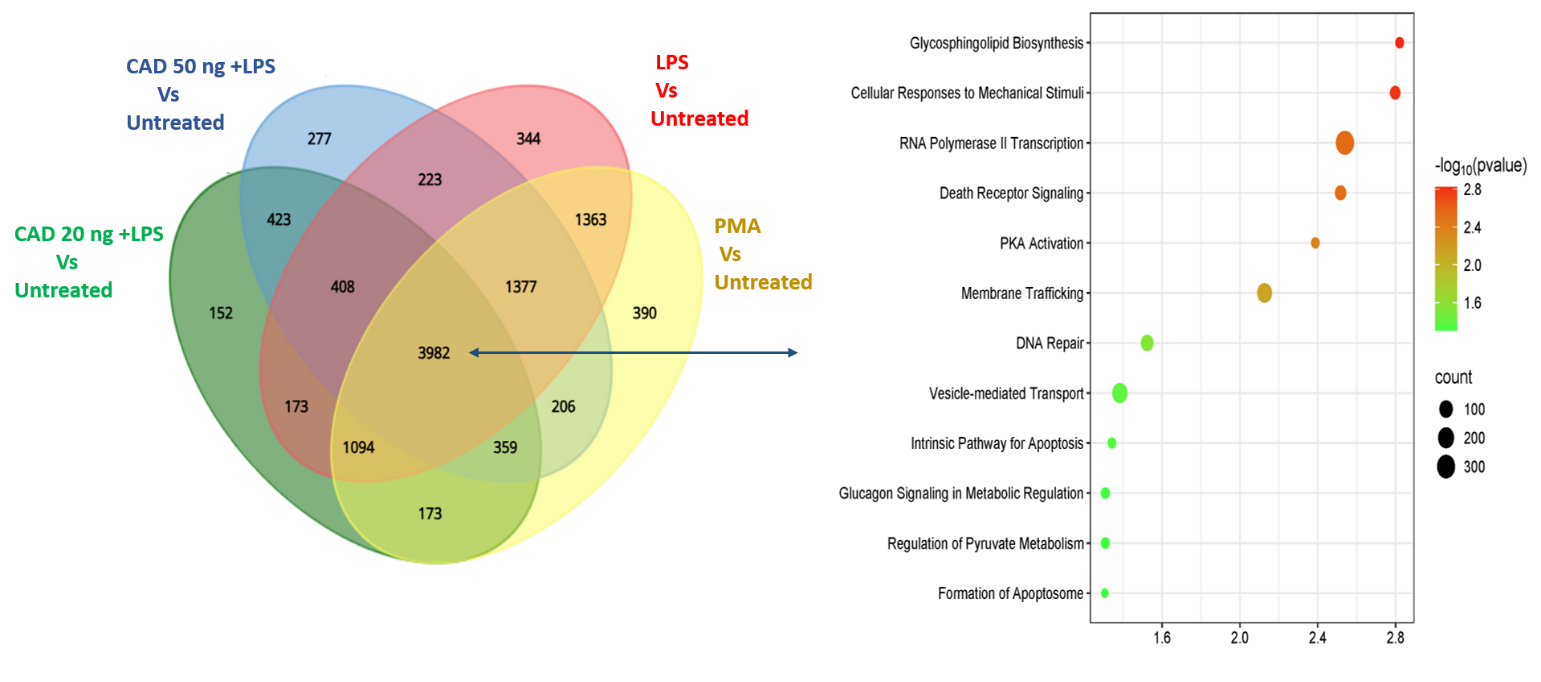

**Fig. S8**: Comparative analysis of downregulated pathways in cadaverine-treated (CAD) and cadaverine-plus-LPS-stimulated (CAD+LPS) neutrophils. Venn diagram depicting the distribution of commonly and uniquely downregulated pathways, with 88 pathways specific to CAD treatment, 47 pathways specific to CAD+LPS stimulation, and 103 pathways shared between both treatment conditions.

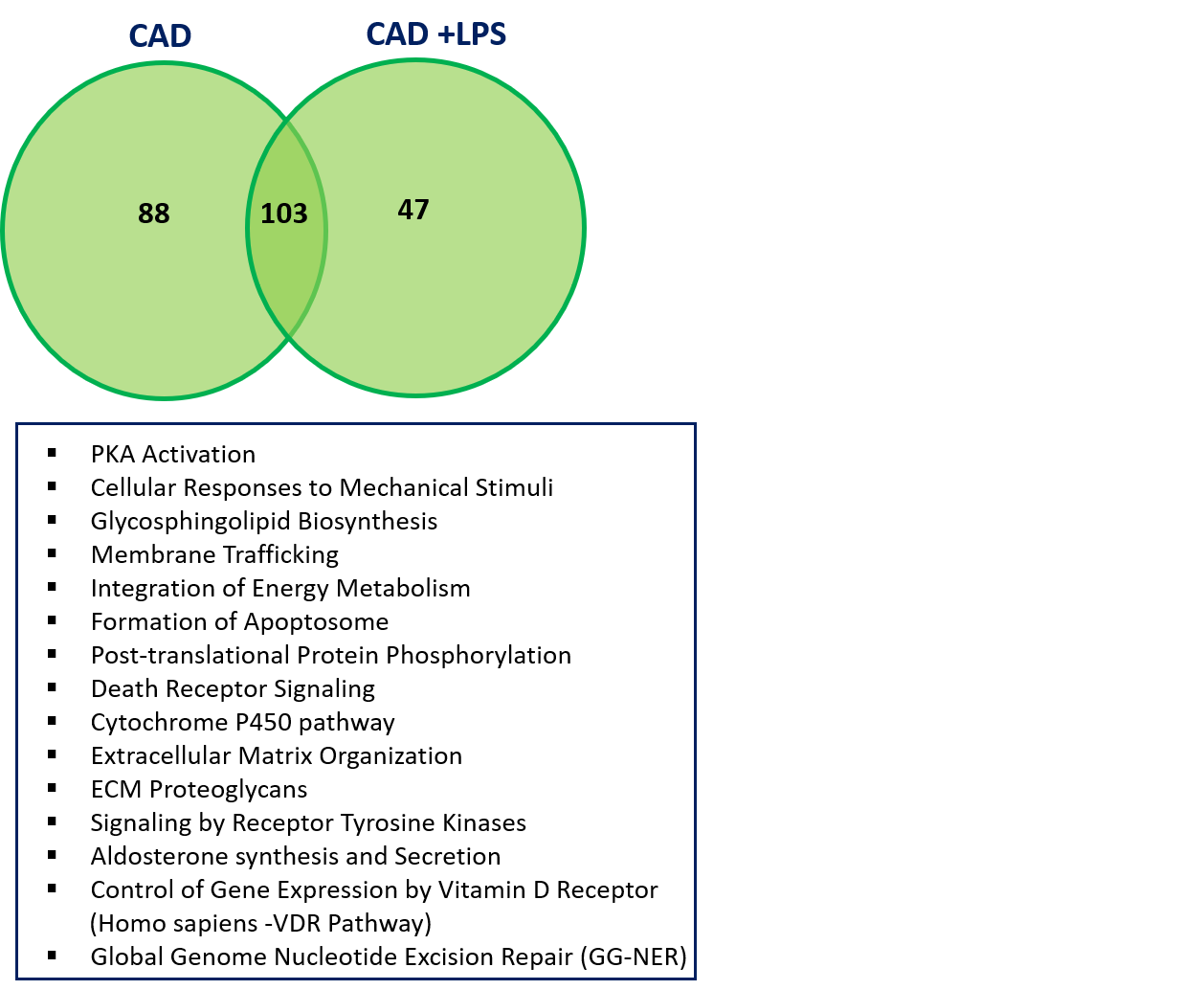

**Fig. S9**: **Inflammation-associated protein expression in neutrophils following cadaverine treatment:** Comparative assessment of inflammation-associated proteins across the indicated treatment conditions, demonstrating changes in protein expression following increasing cadaverine concentrations, alone and/or in combination with LPS. Statistical significance was determined using the Mann–Whitney U test (p < 0.05).

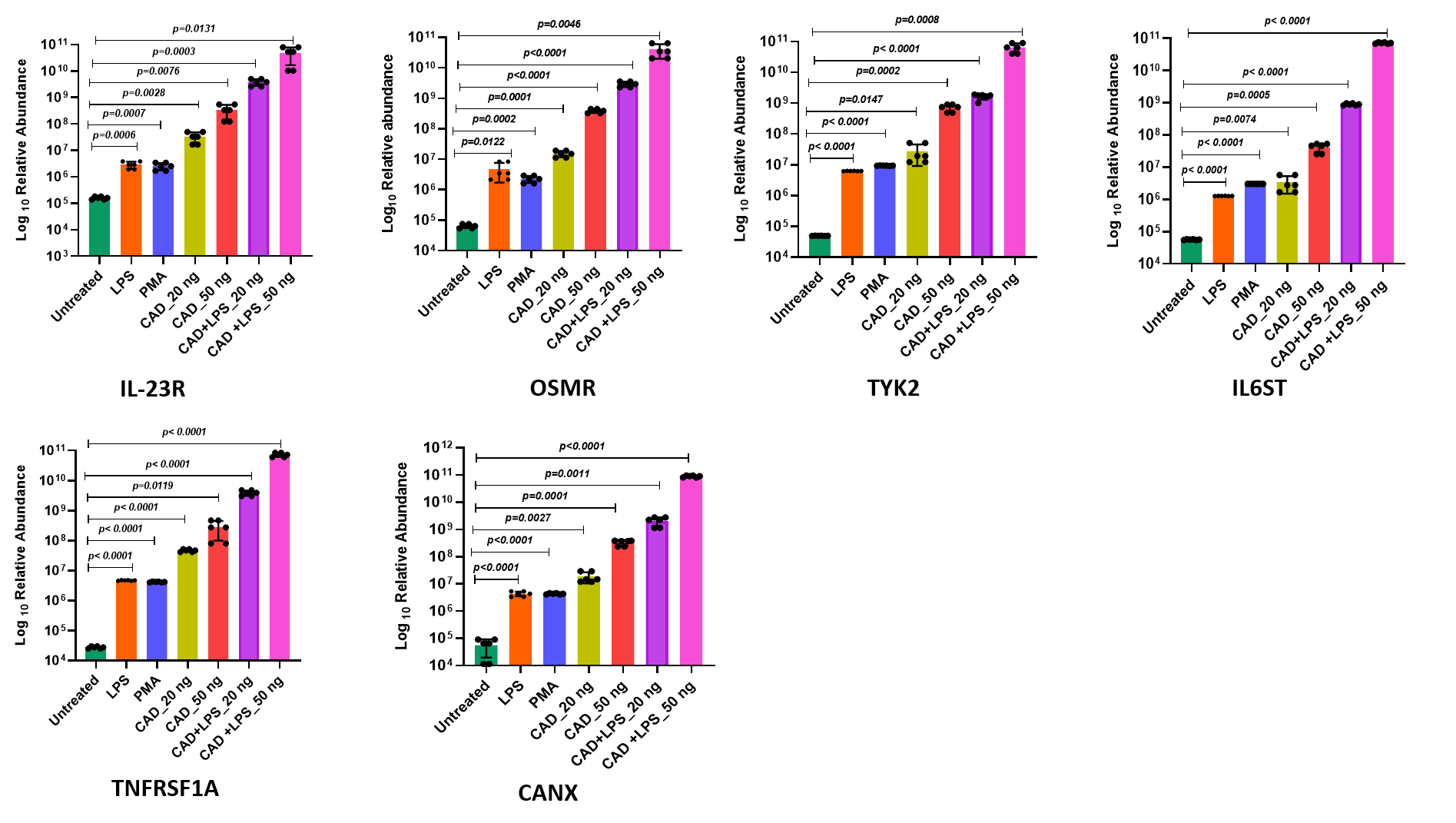

**References**

1	Maras, J. S. *et al.* Baseline urine metabolic phenotype in patients with severe alcoholic hepatitis and its association with outcome. *Hepatol Commun* **2**, 628-643, doi:10.1002/hep4.1176 (2018).

2	Xu, X. *et al.* Chinese Guidelines for Clinical Diagnosis, Treatment, and Management of Cirrhosis (2025). *J Clin Transl Hepatol* **14**, 96-115, doi:10.14218/JCTH.2025.00517 (2026).

3	Rinella, M. E. *et al.* A multisociety Delphi consensus statement on new fatty liver disease nomenclature. *Hepatology* **78**, 1966-1986, doi:10.1097/HEP.0000000000000520 (2023).

4	Giashuddin, S. & Alawad, M. Histopathological Diagnosis of Nonalcoholic Steatohepatitis (NASH). *Methods Mol Biol* **2455**, 1-18, doi:10.1007/978-1-0716-2128-8_1 (2022).

5	Hung, C.-H. *et al.* Correlation between ultrasonographic and pathologic diagnoses of hepatitis B and C virus-related cirrhosis. *Journal of Gastroenterology* **38**, 153-157, doi:10.1007/s005350300025 (2003).

6	Konstantinidi, E. M., Lappas, A. S., Tzortzi, A. S. & Behrakis, P. K. Exhaled Breath Condensate: Technical and Diagnostic Aspects. *ScientificWorldJournal* **2015**, 435160, doi:10.1155/2015/435160 (2015).

7	Sol, J. A. & Quindry, J. C. Application of a Novel Collection of Exhaled Breath Condensate to Exercise Settings. *Int J Environ Res Public Health* **19**, doi:10.3390/ijerph19073948 (2022).

8	Sharma, N. *et al.* Global metabolome profiling of COVID-19 respiratory specimen using high-resolution mass spectrometry (HRMS). *STAR Protoc* **3**, 101051, doi:10.1016/j.xpro.2021.101051 (2022).

9	Sharma, N. *et al.* Biomolecular map of albumin identifies signatures of severity and early mortality in acute liver failure. *J Hepatol* **79**, 677-691, doi:10.1016/j.jhep.2023.04.018 (2023).

10	Sharma, N. *et al.* Bile multi-omics analysis classifies lipid species and microbial peptides predictive of carcinoma of gallbladder. *Hepatology* **76**, 920-935, doi:10.1002/hep.32496 (2022).

11	Tripathi, G. *et al.* Protocol for global proteome, virome, and metaproteome profiling of respiratory specimen (VTM) in COVID-19 patient by LC-MS/MS-based analysis. *STAR Protoc* **3**, 101045, doi:10.1016/j.xpro.2021.101045 (2022).
